# Purposeful Self-Monitoring eDiary for Parkinson’s Disease: Mapping Design Components to Self-Awareness Construct

**DOI:** 10.64898/2026.12.29.26371592

**Authors:** Marijus Giraitis, Patricia Martins Conde, Isabel Schwaninger, Bjoern Eskofier, Jochen Klucken

## Abstract

**Background:** Self-monitoring technologies, including electronic diaries (eDiaries), are increasingly promoted in Parkinson’s disease (PD) to capture symptoms and functional impairments beyond episodic clinical assessments. Yet, their design tends to prioritize comprehensive clinical data capture, offering patients limited direct value despite requiring substantial self-reporting effort. Self-awareness (SA) may serve as a patient-centered purpose of eDiaries, supporting patients in understanding how disease-related impairments manifest and evolve over time, thereby contributing to their empowerment. From this perspective, self-monitoring can become purposeful when recorded observations support reflection, interpretation, learning, and self-management. This study applied SA as a guiding construct to characterize the lived experiences of people with PD (PwPD) and informal caregivers (CGs), translating their needs into eDiary design components.

**Methods:** An iterative, reflective co-creation study was conducted, including 18 semi-structured interviews and four hands-on workshops, generating 40 hours of qualitative recordings. Data were analyzed using a deductive-inductive thematic approach guided by the SA construct. Design components were mapped using existing technology development and SA frameworks. Web Content Accessibility Guidelines (WCAG 2.2) and ISO 9241-110 standards were applied to contextualize the design components according to accessibility and usability principles.

**Results:** Three provisional user perspectives were identified: PwPD in early adaptation phase, PwPD in self-management mastery phase, and PwPD in limited autonomy and late adaptation phase (advocated by CGs). Accordingly, the purpose of eDiaries varied across these perspectives: discreet, low-burden self-observation; deeper pattern-based reflective self-monitoring; and shared or delegated monitoring. 45 design components were formulated across SA domains: *Self-monitoring* (42.2%)*, Reflection and Decision-making* (20%), *Gaining Understanding* (13.3%), *Self-management* (13.3%) alongside cross-cutting requirements (11.1%). From a technical perspective, most components were classified under the *Functions and Events* pillar (44.4%), whereas *Style and Aesthetics* accounted for only 8.9%.

**Conclusions:** eDiaries may offer opportunities to extend their role from clinical data-capture tools towards supporting patients in understanding and managing their condition. By applying SA as a design lens, we identified three user perspectives and corresponding design components for adapting eDiary monitoring intensity, content, and feedback, to patients’ evolving health needs, functional capacity, and emotional readiness. These findings provide a foundation for developing purposeful, patient-centered self-monitoring technologies in PD.

## 1. Introduction

Self-monitoring digital technologies, including wearable sensors and patient-facing mobile applications, are increasingly promoted in Parkinson’s disease (PD) to characterize clinical phenotypes, symptom fluctuations, and treatment effects beyond episodic clinical diagnostics [1]. Within the continuum of such technologies, those that demonstrate safety, performance, and clinical benefits may be classified as Digital Medical Devices (DMDs). In this sense, self-monitoring DMDs differ from broader digital health technologies, such as wellness apps, by their defined clinical purpose, specified patient population, and evidence requirements [2,3]. Their clinical value lies in the capacity to continuously record granular, real-world data from patients’ natural environments, where disease manifestations often unfold in more variable and context-dependent ways, which cannot be fully captured through classic clinician-led assessments alone [4]. Electronic diaries (eDiaries) represent an important subgroup of self-monitoring DMDs, particularly relevant for collecting patient-reported experience measures (PREMs) and patient-reported outcome measures (PROMs) to understand patients’ subjective perceptions of their impaired functioning [5]. Such data are central to facilitate patient-clinician communication, treatment monitoring, multi-disciplinary care coordination, and patient self-management [6].

Historically, the development of eDiaries in PD has largely relied on reproducing paper-based PREMs/PROMs into electronic versions, particularly for capturing motor fluctuations as endpoints in clinical trials, thus resembling electronic case report forms more than patient-centered interventions [7–10]. This limited design logic may have contributed to patient adherence challenges, as presenting a paper form on a digital screen may not create meaningful value by itself [5]. Although eDiaries have a clear purpose in healthcare delivery - to support healthcare professionals (HCPs) in decision-making, they typically position HCPs as the primary beneficiaries and patients rather as data providers, which leaves the direct patient-centered value less clear [2,11]. This creates tension: devices require repeated patient effort to generate accurate and clinically useful data, yet motivation to sustain engagement may decline over time if patients do not perceive any direct value in return. From the patients’ perspective, DMDs can empower patients by enabling their capabilities, defined as an individual’s opportunities to achieve valued outcomes. A recent empowerment framework defined three core patient-centered capabilities: health information management, self-management, and emotional and social support [12]. In this context, the construct of self-awareness (SA) is an empowering capability that may help to reposition patients as the primary eDiary beneficiaries. In clinical contexts, SA refers to patients’ knowledge of their impaired functioning and is conceptualized through theoretical models such as the Dynamic Comprehensive Model of Awareness (DCMA) and the Common-Sense Model of Self-Regulation (CSM), which describe how self-monitoring may contribute to SA and inform subsequent self-regulatory and management actions [13–15]. By observing disease-related changes, recognizing meaningful health patterns, and understanding how impairments affect daily life, patients may learn to make informed health decisions themselves and take self-management action [12]. From this perspective, self-monitoring could potentially extend beyond data-generation to support broader reflective processes, disease-related SA, and empowerment. Nevertheless, patients’ willingness to engage in self-monitoring may still depend on their technical affinity, digital skills, functional status, or other latent factors that may not be driven by disease impairments alone [16,17].

Self-monitoring is increasingly embedded within larger interventions, where symptom monitoring functions as an input layer generating data for other intervention components - education, feedback, communication, reminders, or clinical decision support [11,18]. This instrumental framing may partly explain why current design approaches prioritize data completeness and report recurrent challenges in engagement and usability, such as high monitoring burden, unclear practical device value, personally irrelevant content, limited engagement flexibility, accessibility barriers, and a weak connection between self-reporting, interpretation, and clinical contextualization [5,11,16,19–21]. Although personalization is frequently proposed to address these challenges, it is commonly described as user-driven feature customization, assuming that users can estimate their current limitations and anticipate future needs. Existing design principles, such as Web Content Accessibility Guidelines (WCAG 2.2) and the ISO 9241-110 standard provide broader design guidance; however, their applicability to disease-specific use-cases remains unclear [22,23]. The core design challenge lies not only in determining which functions devices should include or what data should be collected, but how this information can be translated into meaningful feedback that can address patients’ self-management goals and account for their current capabilities, functional status, disease knowledge and support needs [16,24,25].

Digital health literature increasingly emphasizes the need to shift from clinician-oriented devices towards patient-centered technologies that could serve as empowering resources [12,26]. Grounded in the DCMA and CSM models, we applied an iterative co-creation approach to explore how people with PD (PwPD) and informal caregivers (CGs) perceive and value self-monitoring technologies. First, we characterized participants’ lived experiences and translated them into design components for self-monitoring eDiaries. We then mapped the design components to the SA construct, which represents patient capabilities, and to the FICS framework, which represents technical design dimensions [27–29]. Finally, we compared design components against existing accessibility and usability principles and discussed how these requirements could support patients’ SA and self-management.

## 2. Materials and Methods

### 2.1. Data collection and participants

We conducted an iterative co-creation study informed by participatory design principles, which emphasize an active involvement of intended users throughout the design process -needs exploration, problem definition, ideation, and iterative design refinement [30]. This approach was used to ensure that eDiary design components were grounded not only in clinical disease characteristics, but also in lived experiences and practical self-management constraints. CGs were also recruited to capture both caregiver-specific needs and the perspectives of more advanced-stage PwPD who may be less capable of participating in co-design activities themselves.

A sequential data collection strategy was applied consisting of two phases: semi-structured interviews, and a series of co-creation workshops. The study was advertised through Luxembourg’s Parkinson’s Study (NCER-PD) and patient associations using mailed flyers, email invitations and in-person presentations. Inclusion criteria included being ≥18 years old; either having a clinically confirmed diagnosis of Parkinson’s disease or being an informal caregiver, who provides regular support to a PwPD; speaking English, French or German; and able to provide informed consent. This study was part of a larger mixed-methods study, which initially involved a comprehensive survey assessing participants’ experiences with DMDs. Among survey participants, a purposeful sampling strategy was applied to recruit subsequent co-design participants with a broad range of PD experiences, symptom burden, caregiving needs, and familiarity with DMDs. All collected data were stored at the University of Luxembourg. The study has received ethics approval from the National Research Ethics Committee (N◦202311/01 Version 4.0) and the Ethics Review Panel of the University of Luxembourg.

#### 2.1.1. Semi-structured interviews

Interviews were conducted according to participants’ language preference (English, French, or German), audio-recorded and transcribed verbatim. A total of 18 participants were recruited: 13 PwPD and five CGs. The two interview guides were developed a priori by a multidisciplinary team including PD-specialized clinicians, social scientists, and human–computer interaction researchers [31]. The interview guides were informed by literature on patient empowerment, which discusses how DMDs can support patients in disease self-management [12,18,32]. The guides also incorporated findings from a preceding cross-sectional survey, which examined patient engagement with technology and its determinants, taking electronic health records as a use-case example [33]. To ensure that clinical and scientific concepts were conveyed in lay language, the guides were iteratively reviewed within the research team and pilot-tested with patient and caregiver representatives. Each guide was structured around primary questions, optional sub-questions, and predefined probes. Primary questions were asked systematically, whereas sub-questions and probes were used flexibly to stimulate reflection when participants did not spontaneously elaborate on the topic. Interviewers followed participants’ response pace and adjusted questioning speed accordingly, prioritizing participant comfort over strict adherence to the pre-defined 60-minute duration. Each interview lasted between 45 and 120 minutes, with approximately 29 hours of recording in total.

Interviews were structured into two parts. The first part explored current self-management routines, self-awareness needs, experiences with self-monitoring devices, and expectations towards eDiaries. Caregivers shared both their experiences of providing support, and their views on how the person they support managed PD and understood the condition. In the second part, a think-aloud activity was conducted to stimulate reflection on existing self-monitoring tools [34], prompting participants to comment on eDiary self-reporting data visualization procedures. Participants tested three publicly accessible PD-specific self-monitoring applications on a study phone and shared any usability issues and initial impressions. The Swiss Parkinson App (www.parkinson.ch/fr/entraide/application-parkinson) was selected as an example of a multi-purpose application combining a diary function, education, physical training, and medication reminders. The PRO-PD (www.pd-symptoms.com) app was selected to show its extensive self-reporting procedure covering multiple symptoms. The Parkinson’s Well-Being Map (www.ucb-france.fr/Patients/Outils/Le-Parkinson-s-Well-being-map) was selected to show its visually-appealing radar graph. The activity was not intended as formal usability testing, but to prompt participants to reflect on self-monitoring as a daily task and to identify any design directions for improving eDiaries’ usability. The interview guides are provided in Supplementary Material 1. Participants’ quotes are provided in Supplementary Material 3 (2-30 quotes per participant). Detailed characteristics of each participant group are presented in Table 3.

#### 2.1.2. Co-creation workshops

Interview findings were used to develop discussion topics, visual materials, and prototype elements for the co-creation workshops that aimed to translate identified user needs, barriers, and expectations into design components for a personalized eDiary app. To support an iterative design process, workshop activities were structured to build on one another rather than independent data collection steps [30,31]. The first workshop focused on eDiary input, including questionnaire content and interaction procedures, while the second workshop focused on eDiary output, including feedback, reporting, and data visualizations. Sessions were audio-recorded and transcribed verbatim.

Participant retention across workshops was prioritized over maximizing sample size to support deeper design reasoning. Although participation remained fully optional, sessions were scheduled around participants’ availability to facilitate repeated attendance. This allowed participants to build familiarity with the eDiary concept, reflect on earlier discussions at home, and return with more articulated critiques [35,36]. The workshops were not designed to reach a consensus on a fixed eDiary specification. Because participants varied across the disease trajectory, consensus-based methods risked overlooking conflicting but equally valid preferences. We encouraged divergent views and focused on capturing a broad design space, rather than ranking individual design components by preference alone [37].

Four workshops were attended by 12 unique participants (10 PwPD and two CGs). Two types of workshops were organized, each delivered twice on separate dates resulting in four sessions. Each session lasted approximately three hours, including multiple breaks, which summed up to approximately 11 hours of recording in total. The workshops used structured activities to prompt participants in design reasoning, articulate their preferences and suggestions for preliminary prototype modifications. This approach aimed to make co-design accessible for participants with different age, health status, digital literacy without relying on their ability to spontaneously generate ideas, which may be challenging for those with lower prior technological experience [35,38]. To address the power dynamics, participants were explicitly requested to critique, reject, or modify the examples provided. Facilitators balanced the discussion by prompting quieter participants directly and, when necessary, inviting more outspoken participants to contribute later [39,40]. Group ratings and voting exercises were used not for reaching consensus, but to stimulate reflection on why certain design choices were favored or disregarded by the majority.

The first workshop focused on defining eDiary questionnaire content and interaction procedures. Participants reviewed a predefined set of eDiary questionnaires covering key PD-related health topics and rated them in three categories: understandability, perceived usefulness, and support needs for completion. Aggregated ratings were used to guide group discussion, focusing on topics rated as less clear or less useful (W1A1 in Supplementary Material 2). The questionnaire topics and items were developed a priori through preparatory design meetings with clinicians specialized in PD care – neurologists, physiotherapists, and specialized PD nurses. These clinicians identified clinically relevant topics that could be reported remotely by patients and selected appropriate outcome measures to cover these topics -resulting in a preliminary dataset of validated and self-generated instruments. This questionnaire will be published in a separate publication. A following card-sorting activity explored how participants would personalize eDiary interaction procedures, such as the frequency and intensity of self-reporting in relation to daily routines, competing priorities, and other factors. Participants were provided with board game templates and corresponding color-coded answer cards to choose from (W1A2).

The second workshop focused on eDiary feedback and data visualizations. Participants first shared their critiques on five exemplary feedback reports that were based on the same fictional patient case but used different data communication strategies – descriptive, narrative, graphical, infographic and audio-visual report formats. The purpose was not to select a final report specification, but to elicit broader preferences and concerns on how health data should be communicated to patients (W2A1). Exemplary reports were developed during preparatory design meetings with clinicians and contained the same health information defined earlier during the questionnaire development phase. Report structure intentionally followed the logic of a classical medical report: clinicians advised how they typically organize written reports and group information across report sections. The aim was to create familiar reports that patients typically encounter during care procedures but written in accessible lay language. The second activity then focused specifically on graph-based feedback. It involved a voting exercise on individual health information visualizations and interpretation strategies to explore which types of figures are more understandable and engaging (W2A2). Finally, each participant created a personal feedback report using a template and prepared visualization elements, allowing to observe how participants combined, prioritized, and spatially organized different types of health information (W2A3). See Supplementary Material 2 for additional details.

### 2.2. Data analysis

Quantitative data was analyzed using descriptive statistics to summarize sample characteristics. Qualitative data recordings from interviews and workshops were analyzed using a combined deductive-inductive thematic analysis [41] in MAXQDA software, which is a secure software program commonly used in research settings for qualitative data analysis. First, transcripts were reviewed to ensure transcription quality. Then, a subset of transcripts was independently coded by two members of the research team to explore the dataset, identify recurring codes, and assess the applicability of the preliminary coding structure. Deductive coding was guided by the construct of SA conceptualized in the DCMA and CSM models [13–15] (see Section 2.2.1 for detailed description of SA-related processes). Inductive coding was used to construct themes that reflect participants’ lived experiences, self-management practices, perceived barriers to engage with technology, and design preferences. The two coders held regular interim meetings to refine the codes, discuss discrepancies, and agree on the final coding structure, which was applied to the remaining interview and workshop transcripts. Any disagreements were discussed with a broader multi-disciplinary research team. Quotations from German and French interviews were translated into English for publication purposes, preserving the original meaning and phrasing as closely as possible.

#### 2.2.1. Mapping design components to SA-related processes

Finally, findings from the interviews and co-creation workshops were translated into eDiary design components during the synthesis phase, emphasizing cross-cutting themes and design directions across the full dataset (see Table 1 for examples). To organize these components according to SA-related processes, we applied two established psychological models as a primary theoretical lens: the DCMA and CSM [13–15]. These models conceptualize knowledge-generation as a staged process through which personal health information is interpreted, reflected upon, integrated into a knowledge base, and translated into self-regulatory and management action. We extracted their four underlying domains relevant for design context. From DCMA, we derived (1) *Self-monitoring*, (2) *Reflection and Decision-making*, and (3) *Gaining Understanding*. Then, building on DCMA’s description of self-regulatory actions, we further consulted the CSM, which explains how illness-related knowledge informs ongoing disease management. This informed the inclusion of the fourth domain (4) *Self-management* as a behavioral consequence of SA-related processes. Finally, the formulated design components were mapped to these four domains, with the fifth category, (5) *Applicable across all domains,* introduced for cross-cutting components. This mapping aimed to preserve the sequential logic of SA-related processes described in the DCMA and CSM, illustrating how self-monitoring may inform reflection, knowledge development, and subsequent self-management actions.

**Table 1.** Translation of qualitative findings into eDiary design components (three examples)

| **Qualitative finding**<br>*(Interview quotes & respective workshop activities)* | **Interpreted user need** | **Formulated design component** | **SA domain** | **FICS framework pillar** |
|---|---|---|---|---|
| **PwPD in early adaptation phase:**<br>Extensive symptom monitoring that is clinically oriented and repetitive could be perceived as unnecessary or as premature medicalization, imposing an unwanted reminder of having a disease.<br>*(Q55-Q66; W1A1)* | Provide control over self-monitoring and avoid unnecessary confrontation with PD | **1.17** Allow users to select questionnaire content (e.g. symptoms of choice) to accommodate personal care priorities – *adaptable content* | Self-monitoring | Content and Structure |
| **PwPD in self-management mastery phase:**<br>Providing descriptive feedback or confirming what participants already knew was not considered sufficient return of effort in self-monitoring.<br>*(Q139-Q151; W2A2)* | Technology feedback should support interpretation of personal health patterns and can reveal new insights, symptom patterns | **2.9** Include interactive data visualizations that users can modify | Reflection and Decision-making | Style and Aesthetics |
| **PwPD in limited autonomy and late adaptation phase:**<br>Some PwPD prefer to share or delegate technology-related tasks to their CGs due to reduced functional status, dexterity and cognition problems.<br>*(Q201-209; W1A2)* | CGs should be able to contribute to self-monitoring | **1.7** Enable consent-based caregiver-assisted reporting with role-specific access | Self-monitoring | Functions and Events |

PD – Parkinson’s disease, PwPD – people with Parkinson’s disease, CG- caregiver, SA – self-awareness

#### 2.2.2. Mapping design components to existing design standards

To represent development-oriented logic, the formulated design components were mapped to the FICS framework, which includes four pillars -Functions and Events (F), Interaction and Usability (I), Content and Structure (C), and Style and Aesthetics (S) [27]. It clarifies whether each recommendation implies a functional development (F), user-interaction requirements (I), information organization logic (C), or a visual design (S). Finally, the design components were compared to the Web Content Accessibility Guidelines (WCAG 2.2) and ISO 9241-110 standard. WCAG 2.2 provides accessibility guidance for digitally delivered content and applications, addressing the needs of users with disabilities [22]. The ISO 9241-110 standard defines human-system interaction principles for user-facing tasks and intended system behavior [23]. This mapping was conducted after formulating design components as a benchmarking exercise to assess which patient-generated design needs were already addressed by established general-purpose design principles, and where these principles did not sufficiently capture PwPD needs.

#### 2.2.3. Transferability of formulated design components

To assess the transferability of the design components to a broader audience, including other chronic diseases or non-disease-specific monitoring and wellness-related self-tracking, we classified them according to a progressively narrowing logic.

1. *Self-monitoring-specific components* represent the broad scope of collecting, structuring, interpreting, and acting on health information, independent of a user group.
2. *Age-specific components* reflect narrower accessibility, usability, or support needs commonly relevant to older technology users who may be affected by aging- or chronic disease-related health limitations.
3. *PD-specific components* are related to motor, cognitive, psychological, or other care-trajectory challenges that might be absent in other chronic conditions.

## 3. Results

### 3.1. Study participants’ characteristics

The study involved 18 interview participants (13 PwPD and 5 CGs), and 12 workshop participants (10 PwPD and 2 CGs). Among PwPD, the majority were male (61.5% in interviews; 60% in workshops), aged between 65-74 years (53.8%; 40%), and highly educated (84.6%; 80%). Most PwPD were living comfortably on their present income (53.8%; 70%), reported milder disease severity (69.2%; 70%) and had been diagnosed with PD within the last five years (53.8%; 70%). The full sample characteristics are presented in Table 3.

### 3.2. Three user perspectives on self-awareness and self-management in PD

Interview findings suggested that self-awareness and self-management were not experienced as a uniform need and varied alongside the Parkinson’s trajectory, resulting in three distinct participant perspectives. Exposure to PD-related challenges formed a central interpretive frame for these results (Figure 1).

**Figure 1.**
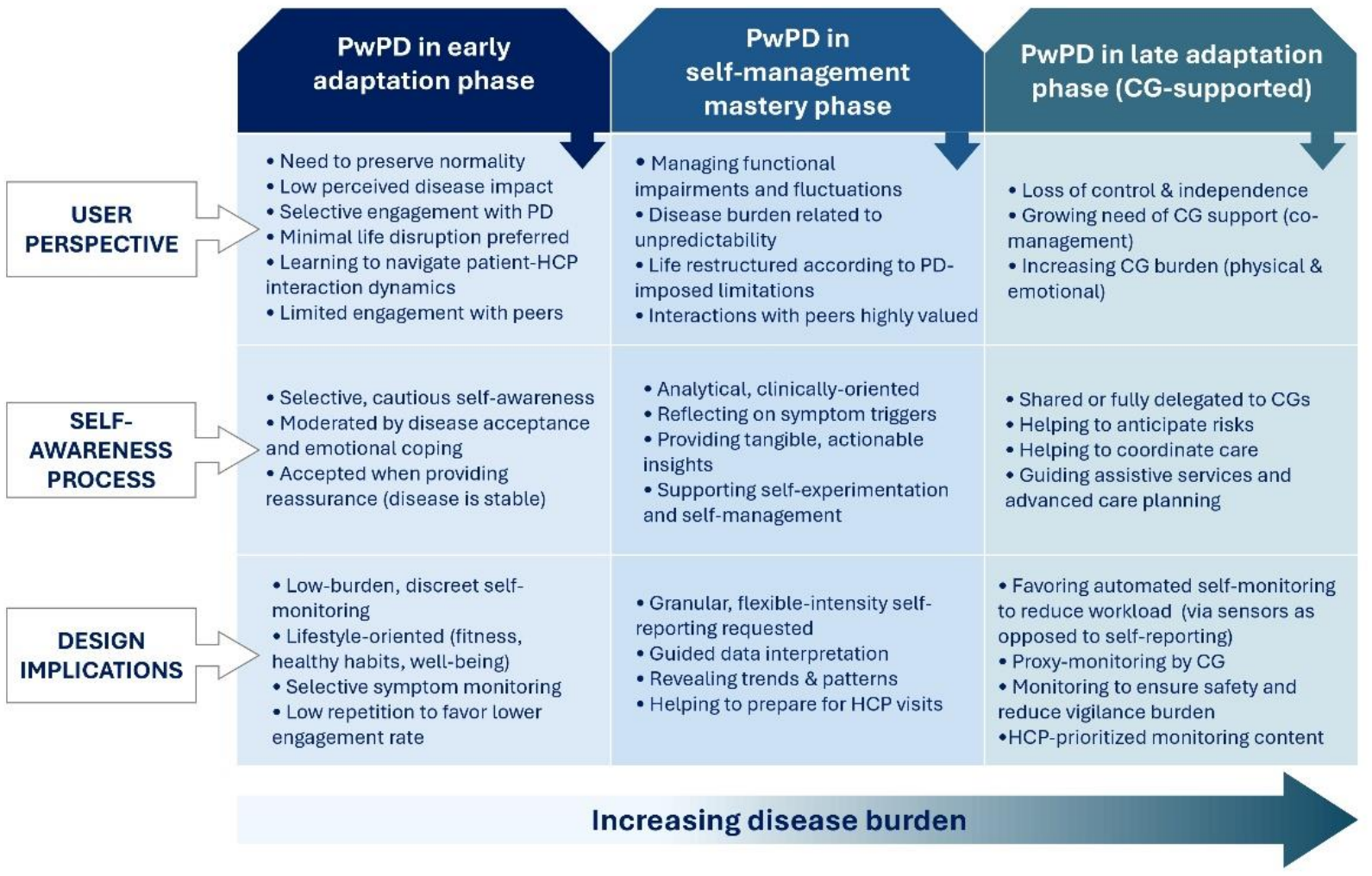
Overview of the three user perspectives on self-awareness and self-management. CG-caregiver, HCP-healthcare professional, PD-Parkinson’s disease, PwPD – people with Parkinson’s disease.

#### 3.2.1. PwPD in early adaptation phase

##### Struggles with disease acceptance and coping

For people who had typically received the diagnosis in the last few years, PD was often not yet the dominant feature that would require to re-organize their habits and daily routines to evolve around disease manifestations. Some were younger, still actively working and valuing professional careers, managing family responsibilities, maintaining active lifestyles, or dealing with other more pronounced health concerns (Q1-Q3 quotes in Supplementary Material 3). Learning to navigate the PD journey was described as a slow, cautious process requiring external support to master medical terminology, patient-HCP interaction dynamics, and the healthcare system (Q4-Q14). A key transitional moment was the diagnosis acceptance. For some, receiving a PD diagnosis was a prolonged and exhausting process, whereas for others it came as a shock, followed by distancing and dissociation to minimize PD significance in their lives (*’’I always call him Mr. Parkinson I love him, but I always try to set him aside. I try not to worry about him too much’’*) (Q15-Q23). Over time, this appeared to shift towards a realization -’’*I can’t go on like this’’,* marking gradual acceptance, and progressive learning how to live with the condition (Q24-Q33). Although the duration and emotional intensity of acceptance process varied, it seemed to enable gradual interaction with the broader PD community for peer-to-peer support (Q34-Q36).

### Selective self-monitoring for reassurance and lifestyle continuity

Since the disease impact was perceived as low or requiring minimal effort, motivation for detailed disease-oriented self-monitoring was limited (Q37-Q39). Some were familiar with self-monitoring from fitness practices using activity trackers, pedometers, or commercial exercise applications, typically proposed by colleagues, fitness clubs or embedded within store-bought devices (Q40-Q44). Disease-oriented self-monitoring was less familiar, unless other health issues already required monitoring of specific health parameters, such as blood pressure for hypertension (Q45). PD-related self-monitoring was acceptable when it supported reassurance about disease stability, habit formation, and lifestyle continuity (Q46-Q47). Participants preferred to monitor general lifestyle-related factors such as sleep, mood, physical activity, nutrition, blood pressure, general wellbeing, and discreetly relating these to PD manifestations (Q48-Q53). Symptom monitoring was acceptable when selective, personally relevant, requested by HCPs or useful for distinguishing PD-related changes from effects of ageing (Q54-Q61). However, monitoring that is too symptom-focused, repetitive, or clinically-framed could be experienced as premature medicalization, showcasing symptoms that are expected to manifest in the future and imposing unwanted confrontation with PD, or simply unnecessary, particularly by those who were satisfied with current care received or those still navigating disease acceptance (Q62-Q66).

### Cautious self-awareness acceptance

The self-management goal in this group was not to manage functional impairments or to fine-tune treatment, but to postpone disease progression, preserve identity, independence, and normality – life as before diagnosis (Q67-Q71). Learning about PD was portioned and selective (*’’what you need to know now’’)*, rather than seeking knowledge about the full disease trajectory (Q72-Q74). Some appeared to accept uncertainty by choice, as a way of preserving emotional stability and avoiding the distress associated with knowing *’’too much’’* or finding *’’worst-case scenario’’* information that will only matter in the future (e.g. relevant to advanced stages) (Q75-Q80). Disease awareness was emerging, cautious, selective, and moderated by emotional status.

#### 3.2.2. PwPD in self-management mastery phase

##### Growing disease burden and need for continuous adaptation

Participants with longer disease experience expressed themselves in a more emotionally reassuring way, acknowledging the past struggles to overcome diagnosis acceptance and showcasing a future-oriented thinking, as opposed to pondering about life before diagnosis (Q81-Q84). As disease impairments have intensified, PD has gained a more substantial role, requiring to give up certain aspects of life, adjust their lifestyle (e.g. early retirement, stop driving) and develop new skills to handle PD impairments and treatment (Q85-Q87). Many were retired or transitioned towards reduced workload, which created more time to master disease management techniques (*’’Parkinson is my hobby’’*) (Q88-Q89). Disease burden was no longer related to the diagnosis novelty, but to symptom unpredictability, fluctuations, and increasing difficulty to perform everyday activities and maintain quality of life (Q90-Q92). As patient-HCP relationships matured, patients developed higher expectations for timely, actionable, and high-quality clinical feedback to guide self-management (Q93-Q94).

##### Granular self-monitoring for managing disease complexity

Compared to PwPD in the early adaptation phase, these participants could recognize more clearly the benefits of self-monitoring in managing their health (Q95-Q96). As symptoms become more noticeable, variable, and disruptive, a granular, clinically oriented monitoring was accepted, but only if it was time-efficient, providing in-depth analysis and producing tangible benefits – helping to organize health information, recognize new symptoms and their dynamic fluctuations, or introduce a routine that is psychologically comforting (Q97-Q102). Some had already developed analogue semi-structured monitoring routines, such as keeping paper diaries, taking notes, or creating spreadsheets to track selected health parameters, such as supplementary levodopa doses taken or remaining medication reserves (Q103-Q108). Nevertheless, they acknowledged that not all peers would be equally willing or able to engage with self-monitoring, due to lower motivation, limited digital literacy, device novelty and would require digital or in-person support by trained personnel (Q109-Q119).

### Expectations for tangible self-monitoring benefits

Self-monitoring tools were attractive when they complemented existing routines and reduced the work of organizing health information (Q120). Some favored automated sensor-based evaluation over manual self-reporting to save time and provide more objective assessment (Q121-Q125). However, trust in technology declined when automated data capture did not match patients’ subjective perceptions, raising doubts about device reliability (Q126-Q127). Greater device intrusiveness was acceptable, but only if engagement demands were well balanced with the practical value the device brought -supporting analytical reflection and not obstructing or re-arranging existing routines (Q128-Q133). Self-monitoring workload was expected to match the clinical goals (e.g. short-term and intensive monitoring for medication fine-tuning versus seldom but long-term monitoring for disease progression) and be communicated upfront to anticipate time commitment (Q134-Q138).

Providing generic descriptive feedback or confirming what participants already knew was not considered sufficient return of the effort – *’’not enough, the feedback I get’’, ’’baffle you with science’’*. Monitoring was expected to reveal new information, guide interpretation, help understand symptom triggers, prepare for discussion with HCPs, save time during consultations, account for recall bias, anticipate deterioration, experiment with self-management or help to digitalize existing monitoring techniques, and suggest action (*’’like a school report – where one could do better’’)* (Q139-Q145). When monitored parameters were perceived as actionable, self-monitoring was described as a motivating activity to challenge oneself and *’’beat the machine’’* (Q146-Q147), however monitoring impairments that are beyond patient’s control or unrelated to their personal treatment goals was seen as a *’’chore’’ (*Q148-Q149).

### Self-awareness through in-depth reflection and pattern recognition

Reflection in this group was analytical and pattern-oriented -connecting symptoms with medication timing, sleep, fatigue, stress, physical activity, nutrition, and other triggers (Q150-Q151). While some favored self-guided data exploration, others preferred device-generated or HCP-interpreted feedback, as they felt unable to draw meaningful conclusions independently (Q152-Q153). HCP interpretation was highly valued because it included additional clinical insights, which are lacking in device-only feedback (Q154-Q158). This form of SA was grounded in lived experiences from day-to-day realities -experimenting with management strategies, observing their effects and refining routines over time. Participants commonly acknowledged that, although their understanding of disease mechanisms was incomplete, it was sufficient for their current needs (Q159-Q161). Participants shifted their interest from general PD information towards more specialized, niche and novel topics that require considerable effort to find (Q162-Q165). As episodic interactions with HCPs did not fully meet evolving knowledge needs, participants increasingly relied on public websites, peer experience, and showed curiosity for digital tools such as wearables and patient apps if they could offer more than patients already knew (Q166-Q173).

#### 3.2.3. PwPD in limited autonomy and late adaptation phase (advocated by CGs)

##### Increasing caregiver involvement – from emotional support to co-management

CGs’ contribution to co-management differed according to patients’ capabilities and care support needs. Among PwPD in early adaptation phase, CGs had a limited observational role, providing encouragement, moral support rather than direct assistance (Q174-Q175). Among PwPD with greater functional limitations, CGs became more involved in day-to-day activities -attending clinical visits, providing support in analyzing health information and making joint decisions. This required CGs to develop their personal understanding of PD alongside patients as they took on greater caregiving responsibilities (Q176-Q188). Such expanding role inevitably affected their personal lives, prompting them to seek for caregiving-support services to alleviate physical and emotional burden (Q189-Q200). Functional limitations could also restrict patients’ ability to engage with digital technologies, sometimes leading to complete disengagement. While some PwPD developed compensatory strategies to maintain independent use, others delegated technology-related tasks to CGs (Q201–Q208).

##### Self-monitoring as a caregiver-supported activity

CGs’ assistive role was important for interpreting symptoms, supporting technology use, and complementing patients’ self-reports, particularly for symptoms that require third-party observation, such as mood, cognition, or sleep (Q209). For PwPD who experienced reduced autonomy, the value of self-monitoring was more ambiguous. Awareness was perceived in contrasting ways: it could provide a sense of control despite functional limitations, or on the opposite, become demotivating when irreversible changes left limited room to take action that could improve health status (Q210–Q214).

##### Awareness of support needs for care coordination

eDiaries were expected to serve not only patients’ personal understanding, but also enable shared or delegated monitoring of care needs, particularly when CGs assumed responsibility for recording and interpreting health information (proxy monitoring) (Q215-Q216). For CGs, monitoring technologies were considered useful when they supported care coordination, risk anticipation, or communication with HCPs, and reduced vigilance burden – the need to remain constantly alert and monitor patients’ safety (Q217-Q224). For patients, monitoring technologies were valued for their potential to demonstrate that therapy remained effective, which could give hope and motivate PwPD to continue using it (Q225-Q228). Automated data capture via wearables or ambient technologies was favored over active self-reporting to reduce CGs’ manual workload (Q229-Q231). In some cases, lower autonomy was accompanied by difficulties in psychological coping due to refusal to accept declining functional status (Q232-Q233). Discreet caregiver-HCP communication channels were highlighted as important for transparent exchange without unnecessarily distressing the patient (Q234-Q236). Self-monitoring content shifted from patient-selected symptoms toward HCP-relevant information and daily care needs that could guide assistive services, advanced treatment planning, and support with daily activities, such as mobility, hygiene, eating tasks, companionship or psychological support (Q237-Q241).

### 3.3. Identified design components for eDiaries

Interviews first explored participants’ lived experiences of managing PD, while subsequent co-creation workshops aimed to translate these experiential insights into eDiary design components that participants prioritized, configured, and challenged (Table 1 shows illustrative examples for translating qualitative findings into design components). Findings were reformulated into technology-oriented statements that capture the underlying user needs, the rationale, and possible routes for technical implementation (Table 2 shows the complete list of design components, and Supplementary Material 4 includes detailed description of each design component and proposed implementation examples).

**Table 2.**
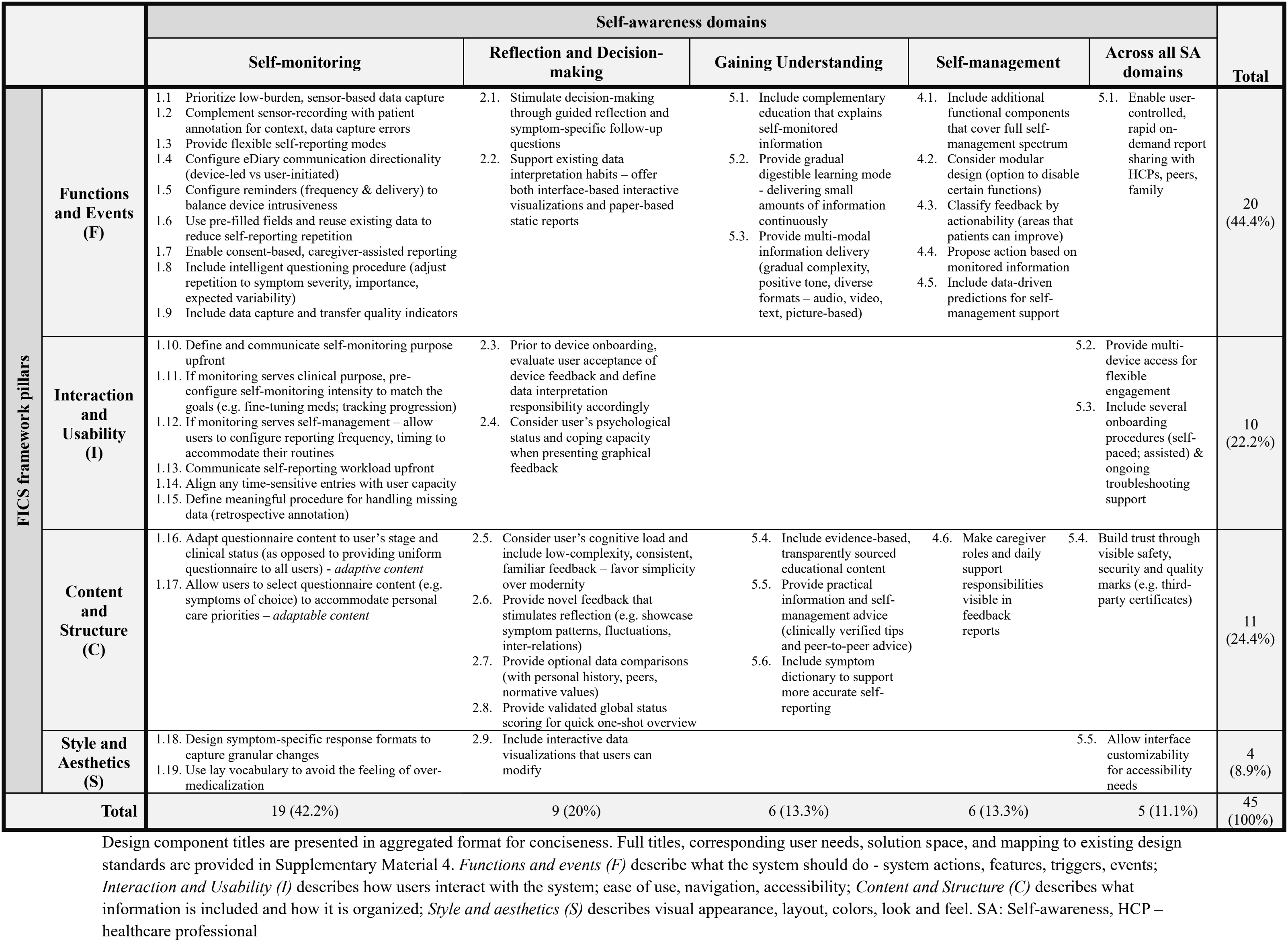
Overview table presenting formulated design components for self-monitoring eDiaries, categorized according to the FICS and the SA models.

**Table 3.** Socio-demographic and clinical characteristics of study participants.

| **Characteristics** | **Interview participants**<br>(n=18) |  | **Workshop participants**<br>(n=12) |  |
|  | **PwPD**<br>(n=13) | **CG**<br>(n=5) | **PwPD**<br>(n=10) | **CG**<br>(n=2) |
|---|---|---|---|---|
| **Age** (years), n (%) |  |  |  |  |
| 35-44 | - | - | 1 (10%) | - |
| 45–54 | 3 (23.1%) | 2 (40%) | 1 (10%) | 2 (100%) |
| 55–64 | 2 (15.4%) | 1 (20%) | 2 (20%) | - |
| 65–74 | 7 (53.8%) | 1 (20%) | 4 (40%) | - |
| 75–84 | 1 (7.7%) | 1 (20%) | 2 (20%) | - |
| ≥85 | - | - | - | - |
| **Gender,** n (%) |  |  |  |  |
| Male | 8 (61.5%) | 2 (40%) | 6 (60%) | 1 (50%) |
| Female | 5 (38.5%) | 3 (60%) | 4 (40%) | 1 (50%) |
| **Education**, n (%) |  |  |  |  |
| Low (ISCED 0-2) | - | 2 (40%) | 1 (10%) | - |
| Medium (ISCED 3-4) | 2 (15.4%) | - | 1 (10%) | - |
| High (ISCED 5-8) | 11 (84.6%) | 3 (60%) | 8 (80%) | 2 (100%) |
| **Household income,** n (%) |  |  |  |  |
| Living comfortably on present income | 7 (53.8%) | 4 (80%) | 7 (70%) | 1 (50%) |
| Coping on present income | 5 (38.5%) | - | 3 (30%) | - |
| Finding it difficult or very difficult on present income | 1 (7.7%) | 1 (20%) | - | 1 (50%) |
| **Employment status,** n (%) |  |  |  |  |
| Actively working | 3 (23.1%) | 2 (40%) | 3 (30%) | 2 (100%) |
| Not working | 10 (76.9%) | 3 (60%) | 7 (70%) | - |
| **Partnership status,** n (%) |  |  |  |  |
| Living in partnership | 13 (100%) | 5 (100%) | 10 (100%) | 2 (100%) |
| Not living in partnership | - | - | - | - |
| **Time since diagnosis / Caregiving duration** (years), n (%) |  |  |  |  |
| 0-5 | 7 (53.8%) | - | 7 (70%) | 1 (50%) |
| 6-10 | 4 (30.8%) | 3 (60%) | 3 (30%) | 1 (50%) |
| >10 | 2 (15.4%) | 2 (40%) | - | - |
| **Self-reported disease severity**, n (%) |  |  |  |  |
| None | 2 (15.4%) | NA | 2 (20%) | NA |
| Mild | 7 (53.8%) | NA | 5 (50%) | NA |
| Moderate | 4 (30.8%) | NA | 2 (20%) | NA |
| Severe | - | NA | 1 (10%) | NA |

Percentages are calculated separately within each participant subgroup (column) (PwPD and CG), using the corresponding column total as the denominator. Total counts represent unique participants. Individuals attending multiple workshops were counted only once. PwPD – people with Parkinson’s disease, CG- informal caregivers, ISCED – International Standard Classification of Education.

Overall, 45 design components were formulated and organized according to the SA and the FICS frameworks. The largest proportion of design components were mapped to *Self-monitoring* (n=19, 42.2%), followed by *Reflection and Decision-making* (n=9, 20%), *Gaining Understanding* (n=6, 13.3%), and *Self-management* (n=6, 13.3%) domains. Five components (11.1%) were classified as crosscutting, representing requirements applicable across all SA domains. While the SA models captured patient-centered capabilities, the FICS framework was applied to highlight the technical implementation-oriented logic. *Functions and Events* (n=20, 44.4%) accounted for the greatest portion of components, followed by *Content and Structure* (n=11, 24.4%), *Interaction and Usability* (n=10, 22.2%), as well as *Style and Aesthetics* (n=4, 8.9%).

### 3.4. Design components’ transferability and alignment with existing design standards

To understand the applicability of the 45 identified design components to a broader audience, we assessed their specificity and categorized them into one of three groups as described in the Methods section. Overall, 20 components (44.4%) were classified as age-specific, followed by self-monitoring device-specific (n=13, 28.9%), and PD-specific components (n=12, 26.7%) (Figure 2).

**Figure 2.**
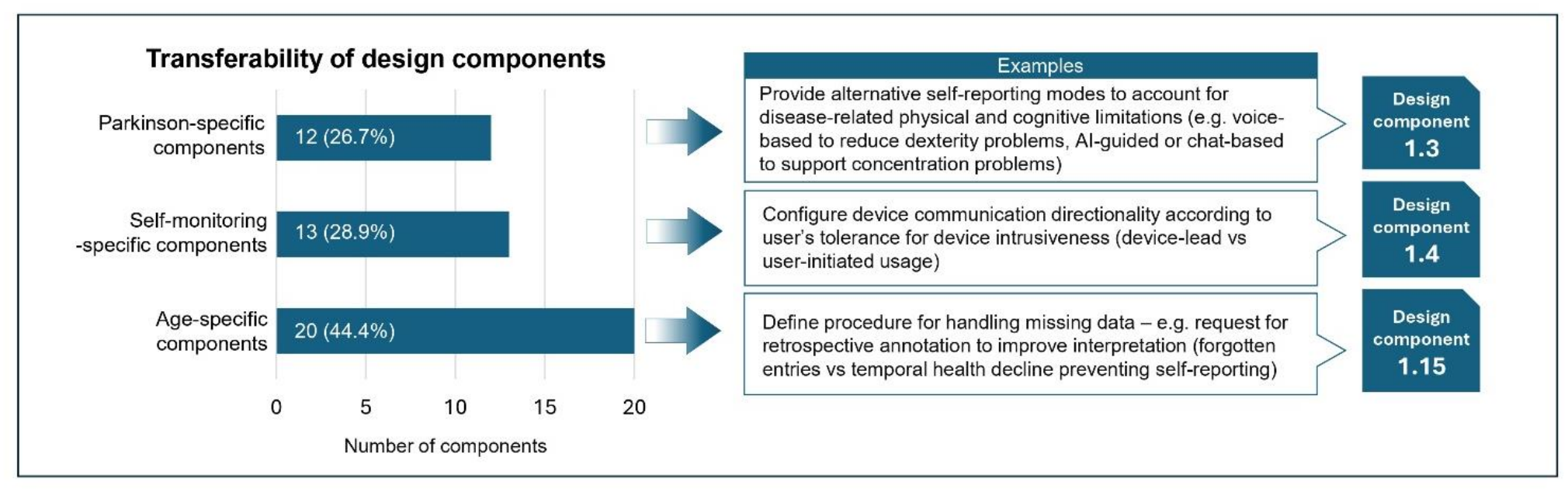
Transferability of design components.

Finally, we examined how design components aligned with recognized accessibility and usability standards by mapping them to the WCAG 2.2 and ISO 9241-110 principles. Among the WCAG 2.2 principles, *Understandable* accounted for the greatest number of design components (n=12, 26.7%), followed by *Perceivable* (n=7, 15.6%), *Operable* (n=4, 8.9%), and *Robust* (n=2, 4.4%). However, 20 components (44.4%) had no clear WCAG 2.2 equivalent, indicating that many patient requirements extend beyond formal accessibility criteria or reflect narrower disease-specific design needs (Figure 3, Panel A).

**Figure 3.**
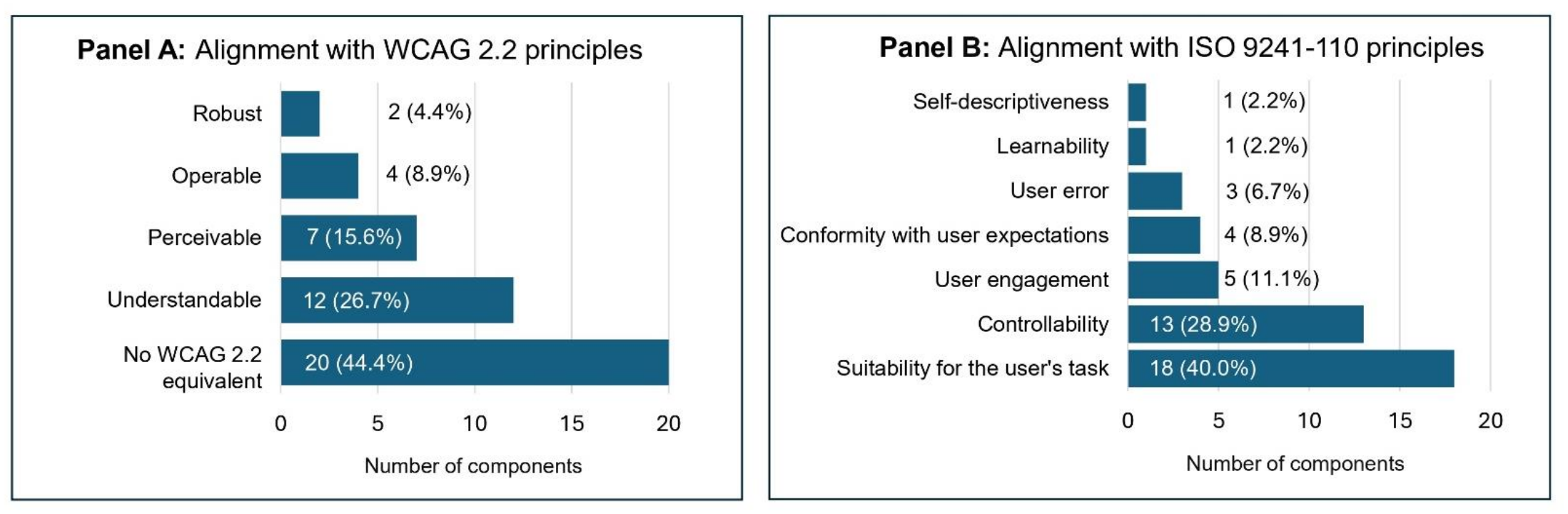
Alignment of design components with existing design standards. **Panel A** – shows design components mapped to WCAG 2.2. principles. **Panel B –** shows design components mapped to ISO 9241-110 principles. WCAG – Web Content Accessibility Guidelines, ISO 9241-110 -International Organization for Standardization – Ergonomics of human-system interaction Part 110: Interaction principles.

Among ISO 9241-110 principles, *Suitability for the user’s task* represented the largest proportion of components (n=18, 40%), followed by *Controllability* (n=13, 28.9%), *User engagement* (n=5, 11.1%), *Conformity with user expectations* (n=4, 8.9%), *User error* (n=3, 6.7%), *Learnability* (n=1, 2.2%), and *Self-descriptiveness* (n=1, 2.2%) (Figure 3, Panel B). See Supplementary Material 4 for detailed mapping.

## 4. Discussion

In this iterative co-creation study, we examined how PwPD and CGs experience and manage PD in their everyday lives, and how these experiences can inform the design of self-monitoring eDiaries that target self-awareness and individual self-management priorities. To illustrate this need-responsive design logic, we synthesized three exemplary user perspectives from the qualitative data: PwPD in early adaptation phase, PwPD in self-management mastery phase, and PwPD in limited autonomy and late adaptation phase (advocated by CGs). These perspectives represent provisional profiles which were used to highlight the diversity of lived experiences and design preferences – all shaped by a broad spectrum of PD manifestations and coping strategies. Building on these perspectives, we formulated 45 design components aimed at extending the purpose of eDiaries beyond research- or HCP-oriented data capture towards targeting SA as an empowering capability that may help patients recognize disease-related changes, interpret personally meaningful patterns, and make informed self-management decisions. By mapping design components to the SA models, the study suggests that SA could become a leading purpose of self-monitoring technologies. This offers technology developers a novel, theory-driven design lens for understanding SA in chronic disease contexts and for organizing patient-derived needs into concrete design directions that follow SA processes.

We argue that in-depth user analysis should be a methodological foundation rather than a reporting formality in co-design studies, extending beyond clinical and socio-demographic characteristics. We observed that clinically similar patients may interpret the same design feature differently, which may be shaped by several latent factors such as disease acceptance, psychological coping, tolerance for technology intrusiveness, tendency for procrastination, self-organization, personal stance in healthcare delivery – active participant or passive receiver. Similarly, minor design choices may trigger strong user responses but may not be immediately apparent from a design point of view. For example, displaying unaffected symptoms in feedback visualizations was perceived as distressing by some participants in early adaptation phase, because it implied that these symptoms are expected to emerge in the future, whereas those with established disease acceptance considered such presentation as reassuring, because it highlighted health domains that still remained unaffected (design component 2.4 in Table 2). These contrasting views suggest that eDiary feedback may shape how patients position themselves in relation to their disease, which aligns with the concept of rumination. Personal data analysis may produce repetitive focus on negative self-observations, leading to well-being decline and voluntary disengagement from activities that trigger such mental loops [42,43]. Because PD is inherently progressive, patients may be inevitably confronted with ’’negative’’ data - health fluctuation or decline. The key design challenge lies not only in generating easy-to-read, lay-language feedback, but making it realistic, transparent, and emotionally-considerate to foster self-compassion rather than rumination [44–46]. Unlike many digital behavior-change interventions that provide feedback on weight, glucose or blood pressure to encourage healthy habits, eDiaries in PD may expose users to progressive impairments that are only partially controllable [47]. This suggests the need for PD-specific data-handling strategies, including safeguards, selective feedback, or data routing procedures to the care team for clinical contextualization, before information becomes accessible to patients.

The three user perspectives emphasized in this work (Figure 1) can serve as provisional personas for future design iterations, to define more specific user archetypes or eDiary usage modes [48,49]. Their structure overlaps with psychological literature that describes chronic-disease adaptation as a dynamic process of meaning-making, search for new identity, mastery, and re-appraisal of own status, rather than a single transition from acceptance to management. Cognitive adaptation theory suggests that life-threatening events, such as a diagnosis of a long-term condition, can disrupt an individual’s image of their identity, forcing to reconsider their abilities and re-order life goals. Gaining so-called ’’sense of mastery’’ marks this transition and helps rebuild a sense of control over one’s life and body [50,51]. This may explain why PwPD in the early adaptation phase reported such a noticeable desire to preserve normality, introduced psychological boundaries between themselves and the disease, and controlled their exposure to disease-related information. In contrast, more experienced PwPD increasingly relied on peer knowledge, were willing to compare their health status with peers, and expected devices to provide detailed feedback to refine self-management skills and help develop granular disease-related SA.

A third perspective, reflected through caregiver reports, concerned patients experiencing a declining autonomy, for whom established coping strategies could no longer preserve independence. While cognitive adaptation theory addresses the restoration of identity, control, and gaining mastery after diagnosis [50], the chronic sorrow theory provides a complementary explanation of the emotional challenges associated with recurrent disease-related losses and the need for renewed acceptance [52,53]. Adapting to new impairments and progressive loss of previously preserved activities of daily living may require patients to repeatedly reassess their capabilities, find ways to cope psychologically, and gradually accept an increasing need for support. Maintaining a sense of control, therefore, may require redistributing responsibilities between CGs, HCPs, and assistive technologies [54,55]. Together, these perspectives suggest a broader role that eDiaries can assume beyond symptom awareness – supporting acceptance and confidence in self-management among patients who are adapting to diagnosis; facilitating analytical reflection among those with established self-management practices; and enabling shared monitoring and co-management for PwPD with reduced autonomy. This theoretical alignment suggests that three perspectives are psychologically plausible design personas, although they may potentially overlap and should not be understood as mutually exclusive. Transitions between these perspectives are also possible, however longitudinal research is needed to understand how such changes occur. Our findings extend psychological concepts of adaptation and acceptance into technology design space by illustrating that user groups may differ in their expectations, tolerance for monitoring demands, and readiness to engage in SA-generating activities.

Although patient-centered design and personalization are increasingly promoted to improve user engagement with digital technologies [12,33], our findings suggest that focusing on system functionality alone may not achieve full user satisfaction. While 44.4% of design components addressed system functions (what system should do), another 46.6% addressed interaction and content needs, describing how users engage with the system, what information is included, and how it is organized. This suggests that technical functionalities are still important for users, but the design logic should equally consider what patients are emotionally prepared to do and how much effort they are willing to commit to technology at a given point. These capabilities and preferences might change as the disease progresses, therefore eDiaries could consider phase-adaptive architecture to accommodate evolving self-management priorities. Although adaptive design is widely communicated in digital health studies, its practical implementation remains challenging and requires reliable data-driven user modeling, technical flexibility, clinical safety testing and continuous upgrades, because users expect resource-intensive adaptations [56–58].

The distinction between self-monitoring device-specific, age-specific, and PD-specific design components (Figure 2) was used to acknowledge that design choices are shaped not only by disease-related impairments, but also by age, accumulated life experience and competing priorities, established routines beyond the health domain and previous exposure to technology. This classification logic helped to avoid treating all design components as inherently PD-specific. While some components were distinctly related to PD, such as the need to capture symptom fluctuations at a granular level, at least 44.4% may be transferable to other chronic conditions that affect older users. However, such transfer would inevitably require disease-specific adaptation to account for the differences in disease course, treatment regimens and symptom profiles [59–62].

The proposed design components should not be interpreted as a fixed checklist of specifications, but rather as an intermediate step between general design principles and fully formulated technical specifications, because they define user needs and corresponding directions for implementation. Furthermore, several recommendations reflect competing but valid design goals. For example, detailed medical terminology may help to familiarize patients with the language used in clinical consultations (design component 3.6 in Table 2), whereas using lay language instead may reduce unwanted medicalization (design component 1.19). Similarly, follow-up questions may stimulate deeper reflection but increase cognitive load (design components 2.1 & 2.5); proactive reminders may improve adherence but feel intrusive (design components 1.5 & 1.4). These potential conflicts represent so-called *design tensions* that describe desirable, but conflicting choices that require balancing [63]. Such tensions should not be interpreted as methodological limitations, because they reflect the heterogeneous PD experiences and reinforce the importance of adaptive design. At present, these design components can guide interdisciplinary discussions between patients, clinicians, HCI researchers, and technology developers in defining precise eDiary use-cases and prioritizing technical requirements, as recommendations range from low-cost aesthetic adaptations to complex data-sharing mechanisms and access-control rules [64]. Further validation and expert consensus could also support their development into PD-specific design guidelines.

Mapping the design components to existing design principles clarified both the contribution and the limits of the existing design knowledge. The FICS framework provided a technical classification of requirements across system functionality, user interaction, content and aesthetics [27–29], while WCAG 2.2 captured accessibility-related aspects that users with disabilities may require [22]. We observed that 20 components (44.4%) had no clear WCAG 2.2 equivalent, suggesting that general accessibility standards alone do not cover the full scope of patient-centered eDiary design. Mapping to ISO 9241-110 interaction principles revealed that 31 of 45 design components (68.9%) fell under two principles – *Suitability for the user’s task* and *Controllability*, which reflects the need to support personal self-management goals and allow users to retain control of how that support is delivered [16,23,65]. By contrast, only one component was assigned to each of the *Learnability* and *Self-descriptiveness* principles, which suggests that certain design choices may represent universal usability needs and may not require extensive specification. This aligns with the concept of ’’must-be’’ qualities described in customer satisfaction research: some product requirements are expected as a basic necessity and may not generate strong added value when fulfilled, but can cause dissatisfaction and user disengagement when poorly implemented [66].

## Limitations and Future Directions

The findings should be interpreted in the context of several limitations. The modest sample size and qualitative methodology suggest that the results are exploratory and hypothesis-generating. As no final eDiary prototype was implemented, it remains unclear whether the proposed components would generate measurable benefits in a real-world environment. Mapping design components to existing design frameworks involved interpretive analytical decisions, therefore other classifications are plausible, particularly for components spanning several domains, such as feedback acceptance or personalization needs. The sample was predominantly highly educated and reported higher financial comfort, which reflects the socio-economic context of Luxembourg, therefore findings may be most applicable to western populations with higher healthcare resources and may not be generalizable to more socio-economically disadvantaged populations. Given that advanced-stage PwPD are less capable of participating in the co-creation process, CGs were recruited to represent their perspectives. Although these indirect reports may not fully capture patients’ constraints, they allowed us to consider perspectives that would otherwise have been excluded due to physical barriers that advanced-stage PwPD face. Finally, design components were classified according to their potential transferability as broader self-monitoring- or age-related requirements. Their practical applicability beyond PD remains to be established.

Future research could apply consensus-based approaches with PwPD and HCPs to prioritize design components for specific clinical contexts, translate them into functional eDiary applications and evaluate their usability, engagement-related burden, and patient-facing benefits. Initial usability testing could separately assess self-reporting and data interpretation burden, task completion rate, and interface navigation difficulties among users with varying functional status, such as PwPD with and without dexterity or cognitive impairments. Subsequent feasibility studies should examine the sustainability of self-monitoring over longer periods to understand what engagement frequency is acceptable and practically manageable, assess the perceived physical and cognitive effort and emotional burden associated with continued use and identify which patients may benefit from eDiaries and for whom it could exacerbate difficulties in psychological coping. Conducting user profiling prior to device onboarding according to disease acceptance, psychological status, self-management confidence, and functional autonomy could provide a basis for proposing different eDiary configurations. Comparing standardized eDiary designs with user-led or device-driven adaptations could establish whether customization reduces burden, improves adherence and user satisfaction. Larger studies could conduct component-level comparisons to understand whether granular adaptations justify the additional developmental resources required for a customizable architecture.

Finally, interventional studies should assess whether eDiaries designed accordingly generate patient-facing benefits. Outcomes could be assessed sequentially, distinguishing whether patients first improve their ability to recognize and accurately report symptoms, then interpret feedback and draw personally meaningful conclusions, acquire tangible knowledge, and finally translate these learnings into self-management actions. Assessing these outcomes separately and over time could enable mediation or path analyses to investigate the mechanisms linking self-monitoring to behavioral change. Examining whether psychological and clinical characteristics influence these effects may help to establish whether eDiaries could be offered broadly to all patients or require more targeted user selection.

## 5. Conclusion

This iterative co-creation study translated the lived experiences of PwPD and their CGs into concrete design components for patient-centered self-monitoring eDiaries. Using SA as a theoretical backbone, we explored how eDiaries could extend beyond clinician-oriented data capture and support patients in recognizing disease-related changes, interpreting meaningful patterns, and informing self-management decisions. In this sense, SA represents a patient-centered empowering capability that self-monitoring technologies may target. The three user perspectives suggest the importance of adaptable design that can accommodate differences in monitoring acceptance, capabilities, emotional readiness, and self-management priorities. These findings can inform developers in defining specific eDiary use-cases and guide multidisciplinary care teams in deploying technology-enabled education programs, patient-clinician communication pathways, and purposeful self-management tools. Future research is needed to validate the proposed design components, translate them into design guidelines, and evaluate whether such eDiaries improve SA and self-management.

## Supporting information

Supplementary File 1 - Semi-structured interview guides

Supplementary File 2 - Workshop material

Supplementary File 4 - Design components

Supplementary File 3 - Interview qoutes

## Abbreviations

CG: informal caregiver
DMD: digital medical device
FICS: Functions and events (F), Interaction and Usability (I), Content and Structure (C), Style and aesthetics (S) framework
HCI: Human-Computer interaction
HCP: healthcare professional
ISO 9241-110: International Organization for Standardization – Ergonomics of human-system interaction Part 110: Interaction principles
PD: Parkinson’s disease
PROM: patient-reported outcome measure
PwPD: people with Parkinson’s disease
SA: self-awareness
WCAG 2.2: Web Content Accessibility Guidelines 2.2

## Acknowledgments

This work is funded by the Luxembourg National Research Fund (dHealthPD:14146272). We thank all participants who contributed to this study.

## Author contributions

MG, JK, PMC, IS conceptualized the research. MG, IS, PMC collected the data. MG, PMC conducted formal data analysis. MG wrote the original draft. MG, IS, JK, PMC contributed to the interpretation of the results. MG, IS, PMC, JK, BE contributed to the editing and reviewing process. All authors approved the final manuscript.

## Data Availability

The semi-structured interview quotes that support the findings of this work are available in the Supplementary Material 3.

## Generative AI statement

The author(s) declared that Generative AI was not used in the creation of this manuscript.

## References

1. Management of Parkinson’s Disease 20 Years from Now: Towards Digital Health Pathways -Jochen Klucken, Rejko Krüger, Peter Schmidt, Bastiaan R. Bloem, Patrik Brundin, J. William Langston, Bastiaan R. Bloem, 2018 [Internet]. [cited 2025 Mar 24]. https://journals.sagepub.com/doi/10.3233/JPD-181519. Accessed 24 Mar 2025

2. Boers M, Rochereau A, Stuwe L, Miguel LS, Klucken J, Mezei F, et al. Classification grid and evidence matrix for evaluating digital medical devices under the European union landscape. Npj Digit Med. Nature Publishing Group; 2025;8:304. 10.1038/s41746-025-01697-w

3. Schwaninger I, Ighanian P, Borga L, Giraitis M, Hoogendoorn P, Klucken J. Value in app store metadata and user reviews: A dual perspective on quality of Parkinson’s and dementia apps. PLOS Digit Health. 2026-10-1;5:e0001730. 10.1371/journal.pdig.0001730

4. Sapienza S, Tsurkalenko O, Giraitis M, Mejia AC, Zelimkhanov G, Schwaninger I, et al. Assessing the clinical utility of inertial sensors for home monitoring in Parkinson’s disease: a comprehensive review. Npj Park Dis. Nature Publishing Group; 2024;10:1–14. 10.1038/s41531-024-00755-6

5. Vizcarra JA, Sánchez-Ferro Á, Maetzler W, Marsili L, Zavala L, Lang AE, et al. The Parkinson’s Disease e-Diary: Developing a Clinical and Research Tool for the Digital Age. Mov Disord Off J Mov Disord Soc. 2019-5;34:676–81. 10.1002/mds.27673

6. Greenhalgh J, Gooding K, Gibbons E, Dalkin S, Wright J, Valderas J, et al. How do patient reported outcome measures (PROMs) support clinician-patient communication and patient care? A realist synthesis. J Patient-Rep Outcomes. 2018-9-15;2:42. 10.1186/s41687-018-0061-6

7. Nyholm D, Kowalski J, Aquilonius S-M. Wireless real-time electronic data capture for self-assessment of motor function and quality of life in Parkinson’s disease. Mov Disord. 2004;19:446–51. 10.1002/mds.10690

8. Lyons KE, Pahwa R. Electronic motor function diary for patients with Parkinson’s disease: A feasibility study. Parkinsonism Relat Disord. 2007;13:304–7. 10.1016/j.parkreldis.2006.06.008

9. Papapetropoulos S (Spyros). Patient Diaries As a Clinical Endpoint in Parkinson’s Disease Clinical Trials. CNS Neurosci Ther. 2011-6-07;18:380–7. 10.1111/j.1755-5949.2011.00253.x

10. Löhle M, Bremer A, Gandor F, Timpka J, Odin P, Ebersbach G, et al. Validation of the PD home diary for assessment of motor fluctuations in advanced Parkinson’s disease. Npj Park Dis. Nature Publishing Group; 2022;8:1–7. 10.1038/s41531-022-00331-w

11. Lee J, Yeom I, Chung ML, Kim Y, Yoo S, Kim E. Use of Mobile Apps for Self-care in People With Parkinson Disease: Systematic Review. JMIR MHealth UHealth. 2022-1-21;10:e33944. 10.2196/33944

12. Fomo M, Borga LG, Abel T, Santangelo PS, Riggare S, Klucken J, et al. Empowering Capabilities of People With Chronic Conditions Supported by Digital Health Technologies: Scoping Review. J Med Internet Res. JMIR Publications Inc., Toronto, Canada; 2025;27:e68458. 10.2196/68458

13. Toglia J, Kirk U. Understanding awareness deficits following brain injury. NeuroRehabilitation. IOS Press; 2000;15:57–70. 10.3233/NRE-2000-15104

14. Leventhal H, Phillips LA, Burns E. The Common-Sense Model of Self-Regulation (CSM): a dynamic framework for understanding illness self-management. J Behav Med. 2016;39:935–46. 10.1007/s10865-016-9782-2

15. Toglia J, Goverover Y. Revisiting the dynamic comprehensive model of self-awareness: a scoping review and thematic analysis of its impact 20 years later. Neuropsychol Rehabil. Routledge; 2022;32:1676–725. 10.1080/09602011.2022.2075017

16. Riggare S, Scott Duncan T, Hvitfeldt H, Hägglund M. “You have to know why you’re doing this”: a mixed methods study of the benefits and burdens of self-tracking in Parkinson’s disease. BMC Med Inform Decis Mak. 2019;19:175. 10.1186/s12911-019-0896-7

17. Ma Y, Zhang Y, Li R, Cheng W, Wu F. The experience and perception of wearable devices in Parkinson’s disease patients: a systematic review and meta-synthesis of qualitative studies. J Neurol. 2025;272:350. 10.1007/s00415-025-13085-1

18. Boege S, Milne-Ives M, Ananthakrishnan A, Carroll C, Meinert E. Self-Management Systems for Patients and Clinicians in Parkinson’s Disease Care: A Scoping Review. J Park Dis. 14:1387–404. 10.3233/JPD-240137

19. Kenny L, Moore K, Riordan CO, Fox S, Barton J, Tedesco S, et al. The Views and Needs of People With Parkinson Disease Regarding Wearable Devices for Disease Monitoring: Mixed Methods Exploration. JMIR Form Res. JMIR Publications Inc., Toronto, Canada; 2022;6:e27418. 10.2196/27418

20. Smith KA, Ward T, Lambe S, Ostinelli EG, Blease C, Gant T, et al. Engagement and attrition in digital mental health: current challenges and potential solutions. Npj Digit Med. Nature Publishing Group; 2025;8:1–9. 10.1038/s41746-025-01778-w

21. Rashik M, Sweth S, Agrawal N, Kochar S, Smith KM, Rajabiyazdi F, et al. AI-Enabled Conversational Journaling for Advancing Parkinson’s Disease Symptom Tracking. Proc 2025 CHI Conf Hum Factors Comput Syst [Internet]. New York, NY, USA: Association for Computing Machinery; 2025 [cited 2026 Dec 27]. p. 1–23. 10.1145/3706598.3714280

22. Web Content Accessibility Guidelines (WCAG) 2.2 [Internet]. [cited 2026 July 16]. https://www.w3.org/TR/WCAG22/. Accessed 16 July 2026

23. ISO 9241-110:2020 [Internet]. ISO. [cited 2026 July 16]. https://www.iso.org/standard/75258.html. Accessed 16 July 2026

24. Coşkun A, Karahanoğlu A. Data Sensemaking in Self-Tracking: Towards a New Generation of Self-Tracking Tools. Int J Human–Computer Interact. Taylor & Francis; 2023;39:2339–60. 10.1080/10447318.2022.2075637

25. Mamykina L, Smaldone AM, Bakken SR. Adopting the sensemaking perspective for chronic disease self-management. J Biomed Inform. 2015;56:406–17. 10.1016/j.jbi.2015.06.006

26. EMPATHiE – Empower patients for better results! [Internet]. [cited 2025 Apr 30]. https://www.eu-patient.eu/Members/Weekly-Mailing/empathie-finalreport/. Accessed 30 Apr 2025

27. Benyon D, Macaulay C. Scenarios and the HCI-SE design problem. Interact Comput. 2002;14:397–405. 10.1016/S0953-5438(02)00007-3

28. den Braber N, Vollenbroek-Hutten MMR, Oosterwijk MM, Gant CM, Hagedoorn IJM, van Beijnum B-JF, et al. Requirements of an Application to Monitor Diet, Physical Activity and Glucose Values in Patients with Type 2 Diabetes: The Diameter. Nutrients. 2019-2-15;11:409. 10.3390/nu11020409

29. Lansink C, Jong NB, Hietbrink E, Middelweerd A, Laverman GD. Exploring the Needs of Health Professionals for a Type 2 Diabetes Remote Patient Monitoring Dashboard for Personalized Care: Focus Group Study. JMIR Diabetes. JMIR Publications Inc., Toronto, Canada; 2026;11:e84894. 10.2196/84894

30. Sanders EB-N, Stappers PJ. Co-creation and the new landscapes of design. CoDesign. Taylor & Francis; 2008;4:5–18. 10.1080/15710880701875068

31. Kip H, Jong NB, Gemert-Pijnen LJEWC van, Kelders SM. The CeHRes Roadmap 2.0: Update of a Holistic Framework for Development, Implementation, and Evaluation of eHealth Technologies. J Med Internet Res. JMIR Publications Inc., Toronto, Canada; 2025;27:e59601. 10.2196/59601

32. Kang E, Friz D, Lipsey K, Foster ER. Empowerment in people with Parkinson’s disease: A scoping review and qualitative interview study. Patient Educ Couns. 2022;105:3123–33. 10.1016/j.pec.2022.06.003

33. Giraitis M, Schwaninger I, Paccoud I, Fomo M, Martins Conde P, Wollscheid-Lengeling E, et al. Engagement with the National Electronic Health Records by People with Parkinson&#39;s Disease. Front Aging Neurosci [Internet]. Frontiers; 2026 [cited 2026 May 18];18. 10.3389/fnagi.2026.1817635

34. Eccles DW, Arsal G. The think aloud method: what is it and how do I use it? Qual Res Sport Exerc Health. Routledge; 2017;9:514–31. 10.1080/2159676X.2017.1331501

35. Bate P, Robert G. Experience-based design: from redesigning the system around the patient to co-designing services with the patient. BMJ Qual Saf. BMJ Publishing Group Ltd; 2006;15:307–10. 10.1136/qshc.2005.016527

36. Dubois L-E, Le Masson P, Weil B. That was fun, now what?: Modelizing knowledge dynamics to explain co-design’s shortcomings. Des Stud. 2024;95:101274. 10.1016/j.destud.2024.101274

37. Denecke K, Rivera-Romero O, Giunti G, Van Holten K, Gabarron E. Key Components of Participatory Design Workshops for Digital Health Solutions: Nominal Group Technique and Feasibility Study. J Healthc Inform Res. 2025;9:359–79. 10.1007/s41666-025-00199-4

38. Denecke K, von Kaenel F, Miletic M, Fernández-Llatas C, Ibañez-Sánchez G, Valero-Ramón Z, et al. How to Design Successful Participatory Design Workshops for Digital Health Solutions? Stud Health Technol Inform. 2023;302:641–5. 10.3233/SHTI230227

39. Harrison R, Newman B, Chauhan A, Sarwar M. Employing cofacilitation to balance power and priorities during health service codesign. Health Expect Int J Public Particip Health Care Health Policy. 2023-9-19;27:e13875. 10.1111/hex.13875

40. JMIR Research Protocols -Co-Designing an eHealth Service for the Co-Care of Parkinson Disease: Explorative Study of Values and Challenges [Internet]. [cited 2026 Dec 27]. https://www.researchprotocols.org/2018/10/e11278/. Accessed 27 Dec 2026

41. Braun V, Clarke V. Using thematic analysis in psychology. Qual Res Psychol. Routledge; 2006;3:77–101. 10.1191/1478088706qp063oa

42. Soo H, Burney S, Basten C. The role of rumination in affective distress in people with a chronic physical illness: A review of the literature and theoretical formulation. J Health Psychol. SAGE Publications Ltd; 2009;14:956–66. 10.1177/1359105309341204

43. Eikey EV, Caldeira CM, Figueiredo MC, Chen Y, Borelli JL, Mazmanian M, et al. Beyond self-reflection: introducing the concept of rumination in personal informatics. Pers Ubiquitous Comput. 2021;25:601–16. 10.1007/s00779-021-01573-w

44. Loerakker M, Niess J, Bentvelzen M, Woźniak PW. Designing Data Visualisations for Self-Compassion in Personal Informatics. Proc ACM Interact Mob Wearable Ubiquitous Technol [Internet]. 2024 [cited 2026 Aug 7];7. 10.1145/3631448

45. Epstein DA, Kang JH, Pina LR, Fogarty J, Munson SA. Reconsidering the Device in the Drawer: Lapses as a Design Opportunity in Personal Informatics. Proc ACM Int Conf Ubiquitous Comput UbiComp Conf. 2016-9-12;2016:829–40. 10.1145/2971648.2971656

46. Luo Y, Gui X, Ding X, Zheng X, Hernandez RH (Lindy), Li Z, et al. Reflecting Upon The Unintended Consequences of Personal Informatics Systems: A Systematic Review of Empirical Studies. Proc 2025 ACM Des Interact Syst Conf [Internet]. New York, NY, USA: Association for Computing Machinery; 2025 [cited 2026 Aug 7]. p. 2847–66. 10.1145/3715336.3735746

47. Huygens MWJ, Swinkels ICS, de Jong JD, Heijmans MJWM, Friele RD, van Schayck OCP, et al. Self-monitoring of health data by patients with a chronic disease: does disease controllability matter? BMC Fam Pract. 2017;18:40. 10.1186/s12875-017-0615-3

48. Klooster I ten, Wentzel J, Sieverink F, Linssen G, Wesselink R, Gemert-Pijnen L van. Personas for Better Targeted eHealth Technologies: User-Centered Design Approach. JMIR Hum Factors. JMIR Publications Inc., Toronto, Canada; 2022;9:e24172.10.2196/24172

49. Holden RJ, Kulanthaivel A, Purkayastha S, Goggins KM, Kripalani S. Know thy eHealth user: Development of biopsychosocial personas from a study of older adults with heart failure. Int J Med Inf. 2017;108:158–67. 10.1016/j.ijmedinf.2017.10.006

50. Taylor S. Adjustment to threatening events. Am Psychol. 1983;38:1161–73.

51. Lu W, Lai Q, Xiao L, Gao C, Chen P, Zhang L. Psychological capital in patients with cancer: A qualitative study based on cognitive adaptation theory. Asia-Pac J Oncol Nurs. 2026-4-18;13:100961. 10.1016/j.apjon.2026.100961

52. Eakes GG, Burke ML, Hainsworth MA. Middle-range theory of chronic sorrow. Image--J Nurs Scholarsh. 1998;30:179–84. 10.1111/j.1547-5069.1998.tb01276.x

53. Isaksson A-K, Gunnarsson L-G, Ahlström G. The presence and meaning of chronic sorrow in patients with multiple sclerosis. J Clin Nurs. 2007;16:315–24.10.1111/j.1365-2702.2007.01995.x

54. Mercer CJ. The impact of non-motor manifestations of Parkinson’s disease on partners: understanding and application of chronic sorrow theory. J Prim Health Care. 2015;7:221–7.

55. Read J, Frost R, Walters K, Tuijt R, Manthorpe J, Maydon B, et al. Transitions and challenges for people with Parkinson’s and their family members: A qualitative study. PLoS ONE. 2022-7-18;17:e0268588. 10.1371/journal.pone.0268588

56. Rivera-Romero O, Gabarron E, Ropero J, Denecke K. Designing personalised mHealth solutions: An overview. J Biomed Inform. 2023;146:104500.10.1016/j.jbi.2023.104500

57. Abrahão S, Insfran E, Sluÿters A, Vanderdonckt J. Model-based intelligent user interface adaptation: challenges and future directions. Softw Syst Model. 2021;20:1335–49.10.1007/s10270-021-00909-7

58. Wang W, Khalajzadeh H, Grundy J, Madugalla A, McIntosh J, Obie HO. Adaptive user interfaces in systems targeting chronic disease: a systematic literature review. User Model User-Adapt Interact. 2024;34:853–920. 10.1007/s11257-023-09384-9

59. Gomez-Hernandez M, Ferre X, Moral C, Villalba-Mora E. Design Guidelines of Mobile Apps for Older Adults: Systematic Review and Thematic Analysis. JMIR MHealth UHealth. 2023-9-21;11:e43186. 10.2196/43186

60. Wang W, Grundy J, Khalajzadeh H, Madugalla A, Obie HO. Designing Adaptive User Interfaces for mHealth Applications Targeting Chronic Disease: A User-Centered Approach. ACM Trans Softw Eng Methodol. 2026;35:1–57. 10.1145/3731750

61. Grosjean S, Ciocca J-L, Gauthier-Beaupré A, Poitras E, Grimes D, Mestre T. Co-designing a digital companion with people living with Parkinson’s to support self-care in a personalized way: The eCARE-PD Study. Digit Health. 2022-2-25;8:20552076221081695. 10.1177/20552076221081695

62. van Halteren AD, Munneke M, Smit E, Thomas S, Bloem BR, Darweesh SKL. Personalized Care Management for Persons with Parkinson’s Disease. J Park Dis. 10:S11– 20. 10.3233/JPD-202126

63. Tatar D. The Design Tensions Framework. Human–Computer Interact. Taylor & Francis; 2007;22:413–51. 10.1080/07370020701638814

64. Wannheden C, Stenfors T, Stenling A, von Thiele Schwarz U. Satisfied or Frustrated? A Qualitative Analysis of Need Satisfying and Need Frustrating Experiences of Engaging With Digital Health Technology in Chronic Care. Front Public Health [Internet]. Frontiers; 2021 [cited 2026 Aug 11];8. 10.3389/fpubh.2020.623773

65. Schroeder J, Karkar R, Murinova N, Fogarty J, Munson SA. Examining Opportunities for Goal-Directed Self-Tracking to Support Chronic Condition Management. Proc ACM Interact Mob Wearable Ubiquitous Technol. 2019;3:151. 10.1145/3369809

66. Mkpojiogu EOC, Hashim NL. Understanding the relationship between Kano model’s customer satisfaction scores and self-stated requirements importance. SpringerPlus. 2016-2-27;5:197. 10.1186/s40064-016-1860-y

