## Supplementary File 1 - Semi-structured interview guides for "Purposeful Self-Monitoring eDiary for Parkinson’s Disease: Mapping Design Components to Self-Awareness Construct"

### Semi-structured interview guide for patients

***Instruction:*** *Adjust the number of questions discussed, based on the participant’s responses, giving priority to the main questions, while considering follow-up questions only if necessary (e.g. when the participant is less talkative)*

*Thank you for joining us today. The goal of our discussion is to talk about your knowledge and experience with Parkinson’s disease, e.g. what kind of sources you are using to inform yourself about different aspects of the disease and what support you need. There are no wrong or right answers, we want to know your personal experience living with Parkinson’s disease.*

#### 1st PART OF THE INTERVIEW

1. Can you tell me a bit about yourself? e.g. your work, hobbies, family
2. How do you manage Parkinson’s disease on daily basis? What is easy/more difficult for you?
3. Do you think that you understand your condition fully? Why yes/not?
   - **Probes:** how it works, how it affects your body, your life and what you need to do to be able to manage it every day by yourself.
   - **Follow-up:** Could you say that you have sufficient knowledge about PD? Why yes/not?
   - **Follow-up:** If not, how does it make you feel? Is it important for you to understand it fully?
   - **Follow-up:** What aspects of your condition are difficult to understand? Why?

4. Do you look for/access health information about PD?
   - **Follow-up:** Are you able to find the health information you need?
   - **Follow-up:** What information are you missing?

5. How do you access health information about PD?
   - **Probes:** your doctor, internet, tv, books, leaflets, patient organizations, other people with PD
   - **Follow up:** What sources you trust the most/ least? e.g. which websites on internet?
   - **Follow-up:** How do you assess that information can be trusted or not?
   - **Follow-up:** How do you assess if information is accurate/ relevant for you?

6. What information about PD would you want to learn more about, if any?
   - **Follow up:** What was the most important information you needed/looked for in the last few weeks/month?
   - **Follow up:** Did you understand the information you found? What did you not understand? Did/do you feel overloaded by information?

7. When you find some information, what do you with it? How do you use it?
   - **Follow up:** Give an examples of past information they have learned about PD and what did you do with it?

8. What is difficult for you in finding information/understanding information/evaluating information/using information about PD?

*Now let’s take the perspective of an ideal situation. Not thinking of what you do already or the constraints you currently have, but just the best scenario that could be for you.*

9. How do you think is the best way (in terms of sources) to receive information about managing PD?
   - **Probes:** At visits with a healthcare professional, leaflets, the internet, support groups
   - **Follow up:** How often you would like to receive it (if leaflets/internet/notifications on phone etc.)?

### 2nd PART OF THE INTERVIEW

*Transition: Thank you for that information. Now we are going to explore information related technology and how it can be linked to Parkinson’s disease. Examples include computers and internet, smartphone, smart watch etc. When responding to these questions, please think about forms of technology that you use or be interested in using.*

1. What forms of technology do you currently use or own? Which ones do you relate to health?
   - **Probes:** computers, tablet, internet, e-mail, smart phones, smart-watches

*Technologies that relate to health are called “digital health technologies”. It’s for instance tools that support managing and providing care. For example mobile application on your phone to remind you when to take medication, smart-watch that tracks your steps, heart rate.*

2. What digital health tools do you currently use/have you used? Describe your experience
   - **Probes:** Mobile apps for medication management, devices to monitor gait/ speech/ blood pressure, videoconferencing like skype, Facebook, Whatsapp to talk to your doctor.
   - **Follow-up**: Do you use any of these technologies to find health information or manage PD?
   - **Follow-up:** If not, would you be willing to use some of them? Why yes/no?
   - **Follow-up:** If yes, can you think of other tools you would be willing to use?
   - **Follow-**up: How could such tools help you? Give example

3. Now I will walk you through some scenarios of how mobile app or websites can be used. Tell me if you would be interested in learning more about using any of these? Why/why not?

   *Using mobile app or website…*

   - To learn about PD (e.g. symptoms, medication, other treatment options)
   - To record/track your daily symptoms (e.g. how was your gait, tremor, sleep that day)
   - To find a report that summarizes your current condition/health
   - To share your health information (e.g. daily symptoms) with your doctor
   - To access your medical record – your previous health information
   - To prepare for consultation with doctor (e.g. to answer questionnaires that doctor needs beforehand)

4. What would make such tool interesting/useful for you?
   - **Follow-up:** How it should be adapted to your daily life to be useful? Why?
   - **Follow-up**: What would motivate you to use these tools? Why?
   - **Probes**: e.g. your friends using such tools, your doctor recommending it
   - **Follow-up**: What challenges do you think you may have in using it? What support you would need?
   - **Probes:** nurse training you how to use, having phone number to call if you have issues

5. Is there anything else that we need to consider for supporting PD patients through such an application?

*This concludes the interview. Thank you for all your valuable information and participation in this study. Do you have anything to add that you did not share yet and think is important for us to know?*

### Semi-structured interview guide for informal caregivers

***Instruction:*** *Adjust the number of questions discussed, based on the participant’s responses, giving priority to the main questions, while considering follow-up questions only if necessary (e.g. when the participant is less responsive)*

*Thank you for joining us today. The goal of our discussion is to talk about your experience in supporting people living with Parkinson’s disease (PD), about your knowledge on Parkinson’s, e.g. what kind of sources you are using to inform yourself about different aspects of the disease and what support you need. There are no wrong or right answers, we only want to know your personal experience helping person with Parkinson’s disease (PD).*

#### 1st PART OF THE INTERVIEW

10. Can you tell me a bit about yourself? e.g. your work, hobbies, family
11. What it’s like to support a person with PD? Can you share your experience? e.g. how does your tipical day look like?
12. Do you think that you understand his/her condition fully? Why?
    - **Probes:** that you know how it works, how it affects his/her body, life and what you need to do to support him/her every day.
    - **Follow-up:** Could you say that you have sufficient knowledge about PD to support person with PD? Why yes/not?
    - **Follow-up:** If not, how does it make you feel? Is it important for you to understand it fully?

13. Does supporting person with PD affects your life/well-being? Why? How?
    - **Follow-up:** What aspects/symptoms of PD are the most difficult to deal/understand with for you?
    - **Follow-up:** What support do you need in assisting him/her?

14. Do you look for/access health information about PD?
    - **Follow-up:** Are you able to find the health information you need?
    - **Follow-up:** What information are you missing?

15. How do you access health information about PD?
    - **Probes:** ask doctor, internet, tv, books, leaflets, patient organizations, other people with PD
    - **Follow up:** What sources you trust the most/ least? e.g. which websites on internet?
    - **Follow-up:** How do you assess that information can be trusted or not?
    - **Follow-up:** How do you assess if information is accurate/ relevant for you?

16. What information about PD would you want to learn more about, if any?
    - **Follow up:** What was the most important information you needed/looked for in the last few weeks/month?
    - **Follow up:** Did you understand the information you found? What did you not understand? Did/do you feel overloaded by information?

17. When you find some information, what do you with it? How do you use it?
    - **Follow up:** Give an examples of past information they have learned about PD and what did you do with it?

18. What is difficult for you in finding information/understanding information/evaluating information/using information about PD?

*Now let’s take the perspective of an ideal situation. Not thinking of what you do already or the constraints you currently have, but just the best scenario that could be for you.*

19. How do you think is the best way (in terms of sources) to receive information about PD?
    - **Probes:** At visits with a healthcare professional, leaflets, the internet, support groups
    - **Follow up:** How often you would like to receive it (if leaflets/internet/notifications on phone etc.)?

*Transition: Thank you for that information. We discussed about your personal knowledge on PD and why it is important for you when you are helping person with PD. Now we would like to focus on a different aspect- your view on the person with PD that you support and his/her knowledge – e.g. if they understand the disease themselves.*

20. Does the person with PD that you support understand their disease? Why? Give example
    - **Probes**: Understand what is happening to his/her body, life, what he/she needs to do to take care of him/herself, follow doctor recommendations.
    - **Follow-up**: Which aspects of PD do you think is the most difficult for him/her to learn or understand?

21. Do you think that their knowledge about PD affects their life? Why? How?
    - **Probes**: For example some patients don’t understand their medication – thus they might not be so motivated to take it regularly.
    - **Follow-up:** Do you think if he / she would know more about PD, they could be more independent? Why?

22. What could be a good way to increase their knowledge about PD? Why?
    - **Follow-up:** What information do you think he/she needs the most about PD?
    - **Follow-up:** What sources/tools could work the best?

#### 2nd PART OF THE INTERVIEW

*Transition: Thank you for that information. Now we are going to explore information related technology and how it can be linked to Parkinson’s disease. Examples include computers and internet, smartphone, smart watch etc. When responding to these questions, please think about forms of technology that you use or be interested in using.*

6. What forms of technology do you currently use or own? Which ones do you relate to health?
    - **Probes:** computers, tablet, internet, e-mail, smart phones, smart-watches

*Technologies that relate to health are called “digital health technologies”. It’s for instance tools that support managing and providing care. For example mobile application on your phone to remind about medication, smart-watch to track your steps, heart rate.*

7. What digital health tools do you currently use/have you used? Describe your experience
    - **Probes:** Mobile apps for medication management, devices to monitor gait/ speech/ blood pressure, videoconferencing like skype, Facebook, Whatsapp to talk to doctor.
    - **Follow-up**: Do you use any of these tools to find health information or help person with PD?
    - **Follow-up:** If not, would you be willing to use some of them? Why yes/no?
    - **Follow-up:** If yes, can you think of other tools you would be willing to use?
    - **Follow-up:** How could such tools help you in supporting person with PD? Give example

8. What digital health tools the person you support has used or could use? Why?
    - **Follow-up**: How such tools should be adapted to his/her daily life?
    - **Follow-up**: What would motivate him/her to use it? Why?
    - **Follow-up**: What challenges could you see? What support would he/she need in using it?

9. Is there anything else that we need to consider for supporting PD patients or caregivers like you through technology?

*This concludes the interview. Thank you for all your valuable information and participation in this study. Do you have anything to add that you did not share yet and think is important for us to know?*
