## Supplementary File 2 - Workshop material for "Purposeful Self-Monitoring eDiary for Parkinson’s Disease: Mapping Design Components to Self-Awareness Construct"

**Supplementary Table 2**. Detailed description of workshop activities, material and tasks

| Workshop | Activity | Methodological purpose | Materials used | Participant task | Output used for formulating design components |
|---|---|---|---|---|---|
| Workshop 1 | W1A1 : eDiary questionnaire content evaluation | To understand how eDiary input should be structured to capture patient-relevant health information, that is understandable, acceptable and manageable in everyday use. | A set of pre-defined questionnaires covering 11 PD-related health topics and an Evaluation form (Supplementary Figure 1) | To review pre-defined questionnaires and rate them using Evaluation form in three categories: Understandable (0-10), Useful (0-10), Support Needed to fill (Yes/No) | Topic-level ratings were averaged and used to guide discussion, particularly for topics rated as less clear or less useful. Subsequent discussion informed design preferences for questionnaire structure, content scope, item wording, response formats, data-entry procedures, burden management, and supporting educational content. |
| Workshop 1 | W1A2: Card-sorting exercise for eDiary interaction tasks | To explore how interaction with eDiary tasks can be personalized to fit users’ every routines. | Board game-style template with 10 pre-defined engagement characteristics and corresponding color-coded answer cards (Supplementary Figure 2a, b, c) | To read the questions on the board for each engagement characteristic, choose preferred answer card and explain the rationale for the choices | Identified interaction with eDiary goals and directionality (system-lead vs patient-initiated) engagement frequency and repetition, timing preferences, support needs, personal circumstances to consider when defining monitoring workload and schedule |

| | | | | | |
|---|---|---|---|---|---|
| Workshop 2 | W2A1: Feedback report critique session | To compare user preferences for different feedback presentation modalities, including text-based, textual + visual, and textual + visual + audio formats | 5 feedback report examples containing identical fictional patient case data. It represents three information presentation modalities: text-based (1,2); textual–visual (3,4); textual–visual–audio (5):<br>1. Concise, doctor-style descriptive report<br>2. Narrative, reflection-oriented report with full sentences and reflective prompts<br>3. Graphical report, combing written information with data-containing figures<br>4. Infographic reports where medical facts are replaced by visual icons (positive/negative denotation embedded within icons)<br>5. Video-based report with voice-narrated interpretation explaining report content section by section.<br>(Supplementary Figure 3a, b, c, d, e) | To familiarize with reports and provide both positive and negative critique of the report format, content organization, and interpretability. Finally, select preferred report format with justification | Identified factors that influence user’s ability to interpret and use personal health information from eDiaries, that include information clarify, organization, cognitive load, processing efficiency, information reliability, emotional and motivational response, information novelty and usefulness. |
| Workshop 2 | W2A2: Voting exercise for | To understand which graphical data visualization choices | A booklet with 14 visual data presentation topics were provided, each | Workshop facilitator went through each topic | Identified the need for adaptive and customizable eDiary feedback that can balance informativeness |

| | | | | | |
|---|---|---|---|---|---|
| | data visualizations | support understandable and meaningful interpretation of eDiary feedback | illustrated with 2–4 alternative visualization formats. These covered different graphical and interpretive design choices, such as detailed granular versus aggregated summaries, cross-sectional versus longitudinal presentation; annotated versus self-guided interpretation. (Three exemplary topics are shown in Supplementary Figure 4a, b, c) | and asked the participants to vocalize their preferred option and explain the reasons for the choice | with lower cognitive load. Two visualization strategies were identified: (1) preference for simple, longitudinal, self-explanatory feedback by default, and (2) optional access to more detailed, comparative, medically explicit and visually complex information for deeper analysis. |
| Workshop 2 | W2A3: Personal feedback report co-creation | To explore how participants combine and organize different visualization elements when given full flexibility | 1. A blank feedback report template;<br>2. A set of report sections;<br>3. A Set of infographic icons representing different symptoms, body parts, or health-status indicators and commonly used symbols like arrows, emojis, human avatars;<br>4. A set of diverse data visualization elements<br><br>(Supplementary Figure 5) | To create a personal feedback report by selecting, combining, and arranging the provided visualization elements and icons within the report template. To explain why specific elements were selected or omitted, how they grouped different types of information and in which order | Participant-created report mock-ups documenting selected feedback elements, prioritized health topics and preferred combinations of visuals/text/icons, information hierarchy, and spatial layout organization. |

PD – Parkinson’s Disease.

Supplementary Figure 1. Evaluation form for eDiary questionnaire content

### EVALUATION FORM

1. How well did you **understand** the questions in each section? (*Think about the words, phrases, examples used, and if anything felt confusing*)
2. How **useful** / **important** do you find these questions? **(***For yourself, for your daily life, or for sharing with your doctor)*
3. Which questions do you feel confident answering by **yourself or with support** e.g. from a nurse?

| | **1. Understanding** | | | | | | | | | | | **2. Useful/Important** | | | | | | | | | | | **3. Confidence to answer** | |
|---|---|---|---|---|---|---|---|---|---|---|---|---|---|---|---|---|---|---|---|---|---|---|---|---|
| | *0: Not understandable at all* | | | | | | | | | | 10: Completely clear, easy to understand | *0: Not important at all* | | | | | | | | | | *10: Extremely important* | *Myself alone (M)* | *Support preferred* (S) |
| **1. Personal Information** | 0 | 1 | 2 | 3 | 4 | 5 | 6 | 7 | 8 | 9 | 10 | 0 | 1 | 2 | 3 | 4 | 5 | 6 | 7 | 8 | 9 | 10 | ☐M | ☐S |
| **2. Family history** | 0 | 1 | 2 | 3 | 4 | 5 | 6 | 7 | 8 | 9 | 10 | 0 | 1 | 2 | 3 | 4 | 5 | 6 | 7 | 8 | 9 | 10 | ☐M | ☐S |
| **3. Care team** | 0 | 1 | 2 | 3 | 4 | 5 | 6 | 7 | 8 | 9 | 10 | 0 | 1 | 2 | 3 | 4 | 5 | 6 | 7 | 8 | 9 | 10 | ☐M | ☐S |
| **4. Parkinson’s diagnosis** | 0 | 1 | 2 | 3 | 4 | 5 | 6 | 7 | 8 | 9 | 10 | 0 | 1 | 2 | 3 | 4 | 5 | 6 | 7 | 8 | 9 | 10 | ☐M | ☐S |
| **5. Support in daily life** | 0 | 1 | 2 | 3 | 4 | 5 | 6 | 7 | 8 | 9 | 10 | 0 | 1 | 2 | 3 | 4 | 5 | 6 | 7 | 8 | 9 | 10 | ☐M | ☐S |
| **6. Other diseases** | 0 | 1 | 2 | 3 | 4 | 5 | 6 | 7 | 8 | 9 | 10 | 0 | 1 | 2 | 3 | 4 | 5 | 6 | 7 | 8 | 9 | 10 | ☐M | ☐S |
| **7. Surgeries, implants, medical devices** | 0 | 1 | 2 | 3 | 4 | 5 | 6 | 7 | 8 | 9 | 10 | 0 | 1 | 2 | 3 | 4 | 5 | 6 | 7 | 8 | 9 | 10 | ☐M | ☐S |
| **8. Quality of life, falls, hospitalizations** | 0 | 1 | 2 | 3 | 4 | 5 | 6 | 7 | 8 | 9 | 10 | 0 | 1 | 2 | 3 | 4 | 5 | 6 | 7 | 8 | 9 | 10 | ☐M | ☐S |
| **9. Brain Imagery** | 0 | 1 | 2 | 3 | 4 | 5 | 6 | 7 | 8 | 9 | 10 | 0 | 1 | 2 | 3 | 4 | 5 | 6 | 7 | 8 | 9 | 10 | ☐M | ☐S |
| **10. Symptoms** | 0 | 1 | 2 | 3 | 4 | 5 | 6 | 7 | 8 | 9 | 10 | 0 | 1 | 2 | 3 | 4 | 5 | 6 | 7 | 8 | 9 | 10 | ☐M | ☐S |
| **11. Current medication** | 0 | 1 | 2 | 3 | 4 | 5 | 6 | 7 | 8 | 9 | 10 | 0 | 1 | 2 | 3 | 4 | 5 | 6 | 7 | 8 | 9 | 10 | ☐M | ☐S |

Supplementary Figure 2a. Template for card-sorting exercise for eDiary interaction tasks

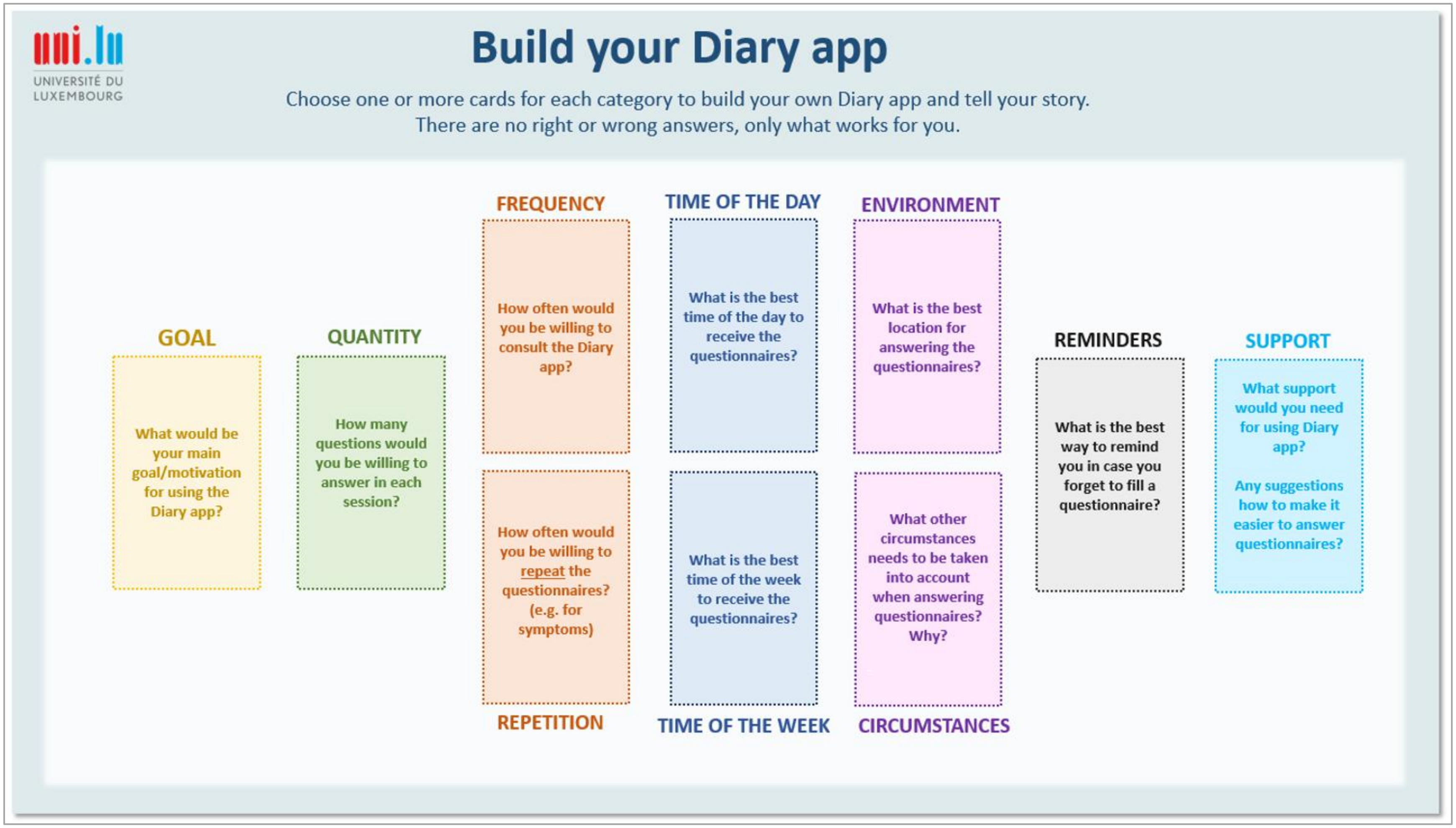

Supplementary Figure 2b. Template for card-sorting exercise for eDiary interaction tasks

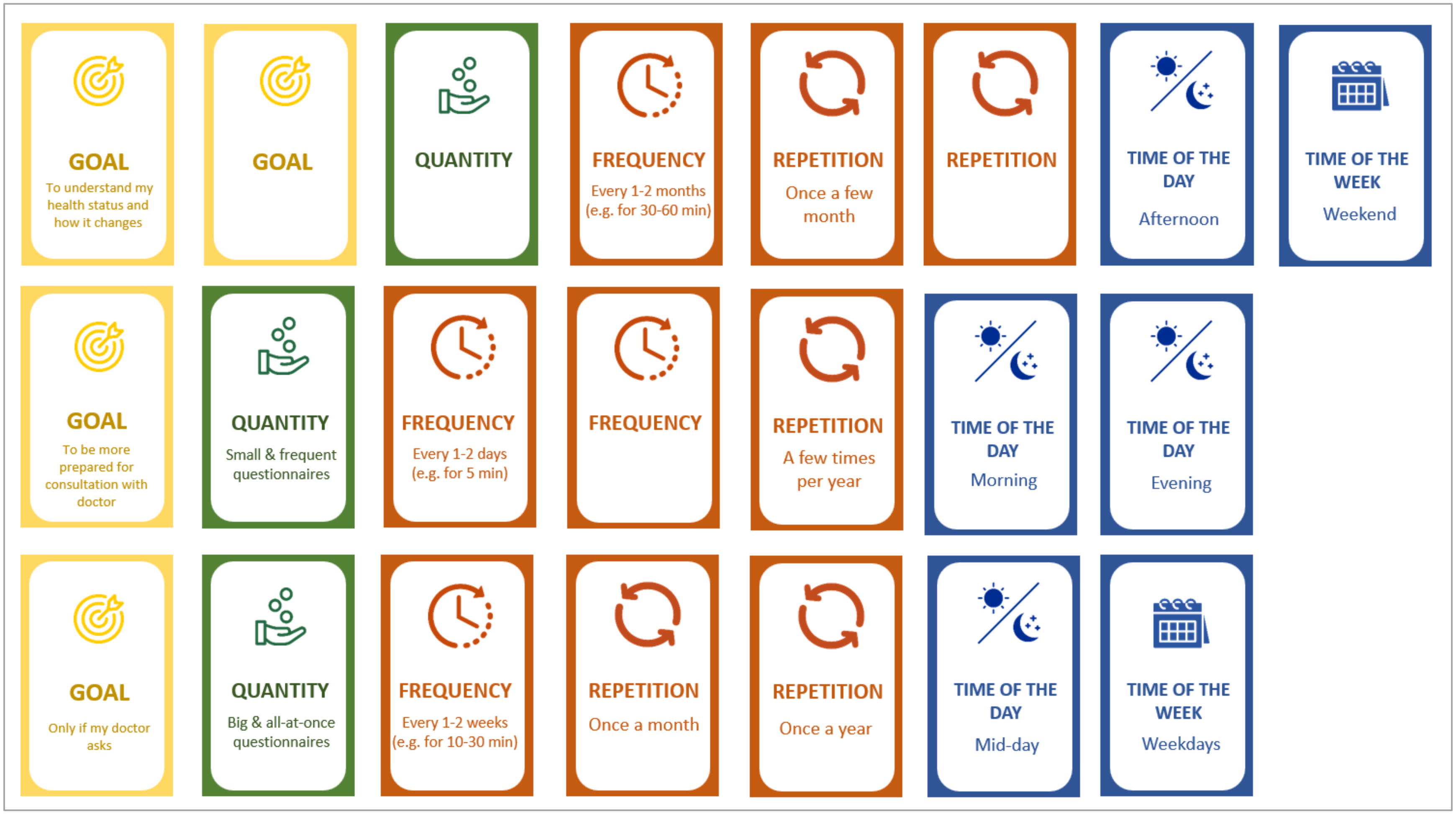

Supplementary Figure 2c. Template for card-sorting exercise for eDiary interaction tasks

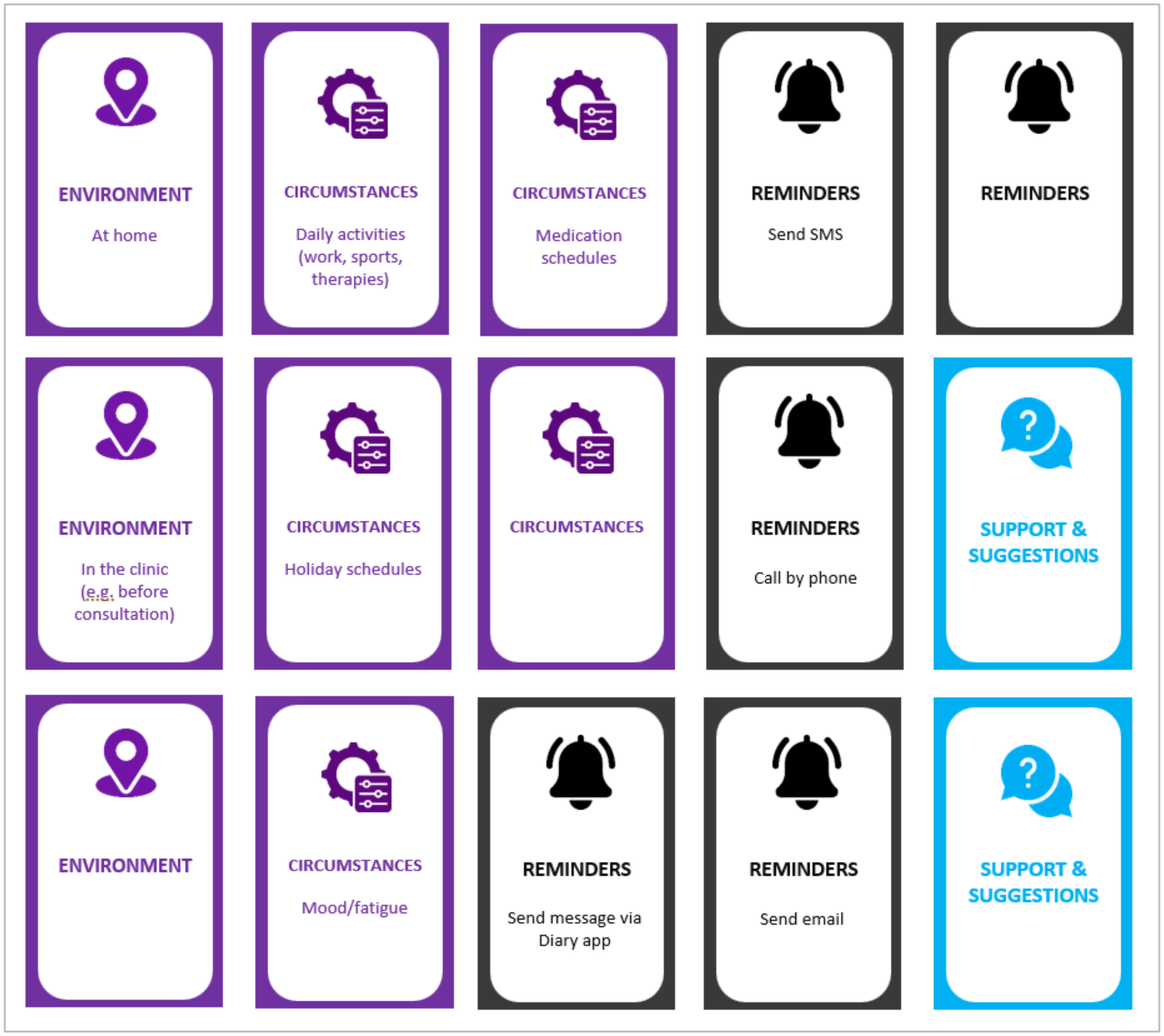

Supplementary Figure 3a. Examples for feedback report critique session (Descriptive Report)

### MY PARKINSON’S REPORT

16.04.2025

**James Parkinson**
Male, 67, 19.03.1956
+352 06 06 3456; j.parkinson@gmail.com
56, Rue de l’Edison, L-4567 Luxembourg
Matricule: 1956031910433
Spoken languages: EN, FR, LUX, PT
Preferred language: FR

Second Contact:
Anne Dubois, wife, +352 06 063544

#### MY CARE TEAM

| FAMILY DOCTOR | NEUROLOGIST | PHYSIOTHERAPIST | SPEECH LANG THER. | OCCUPATIONAL THERAPIST |
| --- | --- | --- | --- | --- |
| **John Smith**<br>Luxembourg<br>+352 79 79 7678 | **Sam Smith**<br>Diekirch<br>+352 61 59 7576 | **Lin Perreira**<br>Esch-sur-Alzette<br>+352 20 20 7575 | **Anne Smith**<br>Beggen<br>+352 92 93 7578 | **Tess Muller**<br>Strassen<br>+352 21 51 8601 |

#### MY PARKINSON’S DIAGNOSIS

| | |
| --- | --- |
| AGE WHEN SYMPTOMS STARTED | 37 |
| AGE WHEN I WAS DIAGNOSED | 39 |
| AGE WHEN I STARTED MEDICATION | 42 |
| YEARS LIVING WITH PARKINSON’S SINCE DIAGNOSIS | 28 |
| YEARS BETWEEN FIRST SYMPTOMS AND DIAGNOSIS | 2 |

#### MY BRAIN SCANS

| | |
| --- | --- |
| MRI | 06/2005 CHRU Nancy, France |
| CT scan | 12/2009 CHRU Nancy, France |
| DaTscan | 12/2019 CHL Luxembourg |

#### MY PERSONAL LIFE DETAILS

| | |
| --- | --- |
| HEALTH CONDITIONS IN FAMILY | Parkinson’s – Parent<br>Dementia – Grandparent |
| FAMILY SITUATION | Married |
| CURRENTLY LIVING | With my partner |
| WORK SITUATION | Working part-time |
| EDUCATION | PhD level |
| CURRENT/ LAST JOB | Professor at University |
| PARTICIPATION IN RESEARCH | -PADOVA – Dr. John Smith +3529596574, CHL<br>-ND collection - Prof. Bob Muller, +352123987, CHL |
| PARTICIPATION IN PATIENT GROUPS | -ParkinsonNet<br>-International Association of PD patients<br>-Program for Dementia Prevention |

#### MY GENERAL HEALTH

General health - very good, Quality of life - very good, Physical health - good, Mental health - fair, Satisfaction with social activities - excellent, Ability to participate in social activities - excellent, Ability to do physical activities - excellent, Emotional problems - sometimes, Fatigue - moderate, Pain on average- 5/10;

Independency: uses special equipment- Cane or walking stick, house adaptations (handrails), need help with personal care, domestic tasks from family, need help with medical tasks from medical professional; Ability to work: limited, but not severely; Hospital stays: 2 times in the last 12 months, due to strong back pain. Long-term sick leave – not planned.

**Skills with technology:** uses digital devices, has access to internet, can use applications/programs – agree, can set up a video-chat – neutral, can solve basic technical issues – agree.

#### MY MOVEMENT PROBLEMS

Slight speech problems, Slight saliva & drooling problems, Slight chewing and swallowing problems, Mild eating problems, Mild dressing problems, Slight hygiene problems, Slight handwriting problems, Slight turning in bed problems, Moderate shaking (tremor), Slight getting out of bed problems, Moderate walking and balance problems, Slight freezing (sudden stop or feet stuck to the floor).

#### MY OTHER SYMPTOMS

Vomiting or feeling of sickness (nausea), Constipation, Urgency to urinate, Weight loss, Concentration problems, Memory problems, Loss of interest in daily activities (apathy), Seeing or hearing things (hallucinations), Sadness, Feeling worried or nervous (anxiety), Loss of sexual interest, Excessive sweating, Double vision, Unpleasant sensations in legs, Slight sleep problems, Slight daytime sleepiness, Slight pain, Slight dizziness on standing.

#### MY MOVEMENT COMPLICATIONS

Falls in the last 12 months – Yes, Bone fractures - No, Near-falls (almost fell down) in the last 12 months– Yes, Fear of falling over– Quite a bit.

#### MY MEDICATION

| NAME | DOSE | START | TIMES PER DAY AND HOUR |
| --- | --- | --- | --- |
| Stalevo | 125mg | 2021 | 4 times daily (Time: 8-12-16-20) |
| PK-Merz | 100 mg | 2021 | 2 times daily (Time: 8-16) |

#### MY OTHER MEDICAL INFORMATION

| | |
| --- | --- |
| OTHER HEALTH CONDITIONS | High Blood Pressure, Diabetes, Back pain |
| SURGERIES | Appendix removal – 2001, CHL Luxembourg<br>Left hip implant surgery – 2010, CHRU Nancy, France<br>Deep Brain Stimulation surgery – 2022, CHL Luxembourg |
| ALLERGIES | For Gluten, Penicillin |
| MEDICAL DEVICES AND IMPLANTS | Deep Brain Stimulation – since 2022<br>Insulin pump – since 2020<br>Screws, pins or plates from a bone surgery – since 2010 |

Patient Report generated by **James Parkinson**

Supplementary Figure 3b. Examples for feedback report critique session (Narrative Report)

### MY PARKINSON’S REPORT

16.04.2025

#### ABOUT ME

I am James Parkinson, a 67 year old man, born on 19 March 1956. I live in Luxembourg with my partner (56 Rue de l’Edison, L-4567). My preferred language is French, though I also speak English, Luxembourgish, and Portuguese. My wife, Anne Dubois, is my second contact person, she can be reached at +352 060 63544. I can be reached at +352 065 04678 or by email at j.parkinson@gmail.com

#### MY CARE TEAM THAT SUPPORTS ME

- **John Smith**, my family doctor in Luxembourg (+352 797 97678)
- **Sam Smith**, my neurologist in Diekirch (+352 615 97576)
- **Lin Perreira**, my physiotherapist in Esch-sur-Alzette (+352 202 07575)
- **Anne Smith**, my speech and language therapist in Beggen (+352 929 37578)
- **Tess Muller**, my occupational therapist in Strassen (+352 215 18601)

#### MY PERSONAL LIFE DETAILS

In terms of family health, Parkinson’s disease affected my parent, and dementia affected my grandparent. I am married and currently live with my partner. I am still working part-time. I hold a PhD degree and my current or last job is as a Professor at the University.

I also participate in research: PADOVA study with Dr. John Smith at CHL (+352 95 96 574). ND Collection with Prof. Rob Muller at CHL (+352 123 987). I am part of several patient groups: ParkinsonNet, International Association of PD Patients, Program for Dementia Prevention.

#### MY PARKINSON’S HISTORY

I first noticed symptoms of Parkinson’s disease when I was 47 years old. I was officially diagnosed at 49, and I started medication at 52. I have now been living with Parkinson’s disease for 18 years. It took 2 years from my first symptoms until I received my diagnosis.

#### MY GENERAL HEALTH

I consider my general health to be very good, and I rate my quality of life as very good as well. My physical health feels good, while my mental health is only fair. My satisfaction with social activities is excellent, and I feel excellent about my ability to participate in them. I also feel excellent about my ability to do physical activities, such as walking, climbing stairs, carrying groceries. I sometimes have emotional problems, I experience moderate fatigue, and on average my pain is 7 out of 10.

In daily life, I use a cane or walking stick and I have handrails installed at home. I need some help from my family with personal care and domestic tasks, and I rely on medical professionals for certain medical tasks. My ability to work is limited but not severely, and I still work part time. Over the last 12 months, I have had two hospital stays due to severe back pain, but I am not planning any long-term sick leave.

#### MY MOVEMENT PROBLEMS

When it comes to my movement, I notice a number of small but bothersome changes. I have slight problems with my speech, and at times, I experience slight difficulties with saliva and drooling. I also have slight trouble with chewing and swallowing, and I find that I have slight difficulties with eating, dressing, and keeping up with hygiene. My handwriting has become slightly smaller and harder to read, and I sometimes have a slight trouble turning in bed or getting out of it.

In terms of more noticeable challenges, I deal with moderate shaking (tremor) and moderate problems with walking and balance. I also experience slight freezing, when my feet suddenly feel stuck to the floor and I cannot move forward.

In the last 12 months, I have had falls, and I have also had near-falls (when I almost fell down). I have not had any bone fractures. I do feel quite a bit of fear about falling over.

#### MY OTHER SYMPTOMS

Beyond movement, I live with several other symptoms. On the milder side, I sometimes have slight sleep problems, slight daytime sleepiness, slight pain, and slight dizziness when I stand up. I also have slight unpleasant sensations in my legs from time to time. Some other difficulties also affect how my body works. I experience constipation and an urgency to urinate, as well as excessive sweating. I have also had vomiting or feelings of nausea. I notice concentration and memory problems. I sometimes experience loss of interest in daily activities (apathy), feelings of sadness and often feel worried or nervous (anxiety). On occasion, I have experienced seeing or hearing things that are not there (hallucinations).

#### MY OTHER MEDICAL INFORMATION

In addition to Parkinson’s, I live with high blood pressure, diabetes, and back pain. I am allergic to gluten and penicillin. Over the years, I have had several surgeries: 2001, I had my appendix removed at CHL Luxembourg; in 2010, I underwent a left hip implant surgery at CHRU Nancy in France; and in 2022, I had a deep brain stimulation surgery at CHL Luxembourg. To take care of my health, I use several medical devices and implants: a deep brain stimulation device that was placed in 2022, an insulin pump since 2020, and screws, pins, and plates from bone surgery that I had in 2010.

I have had several brain scans: in June 2025 – MRI at CHRU Nancy in France, in December 2009 – CT scan at CHRU Nancy in France, in December 2019 – DaTscan at CHL Luxembourg.

#### MY MEDICATION

- Stalevo 125 mg – since 2021, four times daily (8:00, 12:00, 16:00, 20:00)
- PK Merz 100 mg – since 2021, twice daily (8:00, 16:00)

#### MY SKILLS WITH TECHNOLOGY

I use digital devices and have access to the internet. I agree that I can use applications and programs. I feel neutral about setting up a video chat, but I agree that I can solve basic technical issues.

Patient Report generated by **James Parkinson**

### COMPARISON WITH PREVIOUS REPORT

#### MY GENERAL HEALTH

Compared to my last report, my general health and quality of life remain very good. My fatigue feels about the same, but my average pain became stronger at around 7/10 (compared to 5/10 before). My physical activity and social participation remain excellent, unchanged from before.

#### MY MOVEMENT PROBLEMS

Some of my movement problems remain stable: slight issues with speech, swallowing, and turning in bed have not changed since my last report. However, my tremor has become a little more noticeable, and I feel my balance has worsened compared to before. My hands are slower in eating, dressing, hygiene, and handwriting tasks than before. My freezing episodes remain the same, and my fear of falling continues as before. I have had further falls, which is worse than previously.

#### MY OTHER SYMPTOMS

Several of my other symptoms are unchanged: constipation, urinary urgency, sweating, nausea, sleep problems, and dizziness remain the same. My concentration and memory have become slightly worse compared to before, and I feel my anxiety has increased. Sadness and apathy remain much the same. Hallucinations occur at about the same frequency. My weight loss has continued slowly, and my double vision remains unchanged.

#### QUESTIONS FOR REFLECTION

- **Pain**: Do you feel your pain stays about the same most of the time, or does it change throughout the day? If you notice changes, when does it tend to feel better or worse? Are there things you’ve found that help ease it or make it more noticeable?
- **Eating**: What strategies or tools (such as special utensils) have you tried that make eating easier? Are there certain foods or situations that feel more manageable, or ones that are trickier? Could preparing ahead or giving yourself extra time help make meals less stressful?
- **Dressing**: Which parts of dressing are the most challenging (like buttons, zippers, or shoes)? Are there clothing styles or adaptations you could try that might make getting dressed simpler and quicker?
- **Balance**: When do you notice feeling most unsteady – indoors, outdoors, or perhaps on stairs? Has this changed the way you plan your day? What things could help you feel safer when moving around (for example, using a cane, walking more slowly, or asking for support)?
- **Memory and concentration**: Are there daily tasks where memory or concentration is harder for you (such as remembering appointments, names, or medication times)? What kinds of reminders or supports could you use (like notes, phone alerts, or help from others) to make these tasks easier?

Patient Report generated by **James Parkinson**

### Supplementary Figure 3c. Examples for feedback report critique session (Graphical Report)

#### MY PARKINSON'S REPORT

16.04.2025

**James Parkinson** ♂

67, 19.03.1956
+352 06 06 3456;
j.parkinson@gmail.com
56, Rue de l'Edison, L-4567
Luxembourg

Matricule: 1956031910433
Second Contact: Anne Dubois, Wife,
+352 06 063544

##### MY CARE TEAM

| Family doctor | Neurologist | Physiotherapist | Speech Lang Ther. |
| --- | --- | --- | --- |
| John Smith<br>Luxembourg<br>+352 79 79 7678 | Sam Smith<br>Diekirch<br>+352 61 59 7576 | Lin Perreira<br>Esch-sur-Alzette<br>+352 20 20 7575 | Anne Smith<br>Beggen<br>+352 92 93 7578 |

| Occupation ther. | Cardiologist |
| --- | --- |
| Tess Muller<br>Strassen<br>+352 21 51 8601 | Frank Muller<br>Belair<br>+352 22 52 3456 |

##### MY PARKINSON'S DIAGNOSIS

- **57** AGE WHEN SYMPTOMS STARTED
- **59** AGE WHEN I WAS DIAGNOSED
- **62** AGE WHEN I STARTED MEDICATION
- **5** YEARS LIVING WITH PARKINSON'S SINCE DIAGNOSIS
- **2** YEARS BETWEEN FIRST SYMPTOMS AND DIAGNOSIS

##### MY BRAIN SCANS

| MRI | CT scan | DaTscan |
| --- | --- | --- |
| CHRU Nancy, France<br>06/2015 | CHRU Nancy, France<br>12/2019 | CHL Luxembourg<br>11/2018 |

##### MY PERSONAL LIFE DETAILS

| HEALTH CONDITIONS IN FAMILY | FAMILY SITUATION | CURRENTLY LIVING |
| --- | --- | --- |
| Parkinson's – Parent<br>Dementia - Grandparent | Married | With my partner |

| EDUCATION | WORK SITUATION | CURRENT / LAST JOB |
| --- | --- | --- |
| PhD level | Working part-time | Professor at University |

**PARTICIPATION IN RESEARCH**

PADOVA – Dr. John Smith, +3529596574, CHL
ND Collection – Prof. Bob Muller, +352123986, CHL

**PARTICIPATION IN PATIENT GROUPS**

ParkinsonNet
International Association of PD patients
Program for Dementia Prevention

**SKILLS WITH TECHNOLOGY**

- Uses digital devices
- Has access to internet
- Can use apps / programs
- Can set up a video-chat
- Can solve technical issues

##### MY GENERAL HEALTH

| | |
| --- | --- |
| **General health** | Very good |
| **Quality of life** | Very good |
| **Physical health** | Good |
| **Ability to do physical activities** | Excellent |
| **Mental health** | Fair |
| **Emotional problems** | Sometimes |
| **Fatigue** | Moderate |
| **Pain on average** | 5/10 |
| **Satisfaction with social activities** | Excellent |
| **Ability to participate in social activities** | Excellent |
| **Hospital stays** | 2 times in the last 12 months, due to strong back pain |

**INDEPENDENCY IN DAILY LIFE**

| Use of special equipment | House adaptions | Support from family at home | Support from medical prof. at home | Ability to work |
| --- | --- | --- | --- | --- |
| Cane or walking stick | Handrails | With personal care, domestic tasks | With medical tasks | Limited, but not severely |

##### MY MOVEMENT PROBLEMS

| | | |
| --- | --- | --- |
| MOUTH | **Speech** | Slight |
| | **Saliva and drooling** | Slight |
| | **Chewing and swallowing** | Slight |
| HANDS | **Eating tasks** | Slight |
| | **Dressing** | Slight |
| | **Hygiene** | Slight |
| | **Handwriting** | Slight |
| | **Doing hobbies** | Normal |
| | **Shaking** (tremor) | Moderate |
| BODY & LEGS | **Turning in bed** | Normal |
| | **Getting out of bed, car, deep chair** | Normal |
| | **Freezing** (feet stuck to the floor, cannot move) | Slight |
| | **Walking and balance** | Moderate |
| | **Fear of falls** | Quite a bit |
| | **Near-falls** (when almost fell down) | Yes |
| | **Falls in last 12 months** | Yes. No bone fractures |

##### MY OTHER MEDICAL INFORMATION

| | |
| --- | --- |
| **Other health conditions** | High blood pressure<br>Diabetes<br>Back pain |
| **Surgeries** | Appendix removal – 2001, CHL Luxembourg<br>Left hip implant surgery – 2010, CHRU Nancy, France<br>Deep Brain Stimulation surgery – 2022, CHL Luxembourg |
| **Allergies** | Gluten<br>Penicilin |
| **Medical devices and implants** | Deep Brain Stimulation – since 2022<br>Insulin pump – since 2020<br>Screws, pins or plates from a bone surgery – since 2010 |

##### MY OTHER SYMPTOMS

| | | |
| --- | --- | --- |
| DIGESTION | **Nausea** | No |
| | **Diarrhea** | No |
| | **Constipation** | Yes |
| | **Incomplete bowel emptying after toilet** | No |
| | **Weight loss** | No |
| MEMORY AND EMOTIONS | **Memory problems** | Yes |
| | **Concentration problems** | Yes |
| | **Loss of interest in daily activities** | No |
| | **Feeling sad** | No |
| | **Feeling anxious** | No |
| | **Delusions** (believe things are happening to you that are not true) | No |
| | **Hallucinations** (seeing/ hearing things that are not there) | No |
| SLEEP | **Daytime sleepiness** | Yes |
| | **Sleep problems** | Yes |
| | **Intense dreams and nightmares** | No |
| | **Talking or moving during sleep** | No |
| URINARY & SEXUAL | **Urinary problems** | Yes |
| | **Frequent urination at night** | No |
| | **Changes in sexual interest** | No |
| | **Difficulty to have sex** | No |
| OTHER | **Pain** | Yes |
| | **Loss of smell** | Yes |
| | **Double vision** | No |
| | **Excessive sweating** | No |
| | **Light headness standing up** | Yes |
| | **Unpleasant sensations in legs** | Yes |
| | **Swelling of legs** | No |

##### MY MEDICATION

| NAME | DOSE | START | MORNING | AFTERNOON | EVENING | NIGHT |
| --- | --- | --- | --- | --- | --- | --- |
| **Stalevo** | 125 mg | 2021 | 1 | 1 | 1 | |
| **PK Merz** | 100 mg | 2022 | 1 | 1 | | |
| **Madopar HBS** | 125 mg | 2024 | | | | 1 |

Patient Report generated by **James Parkinson**

##### MY MOVEMENT PROBLEMS

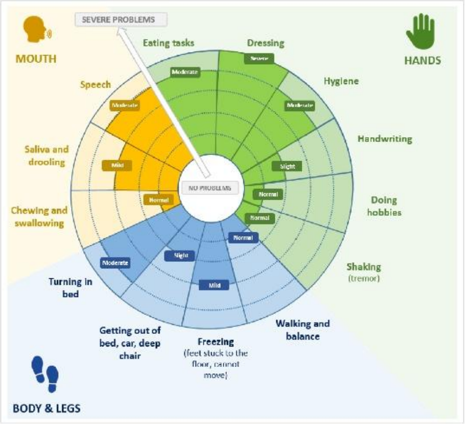

Supplementary Figure 3d. Examples for feedback report critique session (Infographic Report)

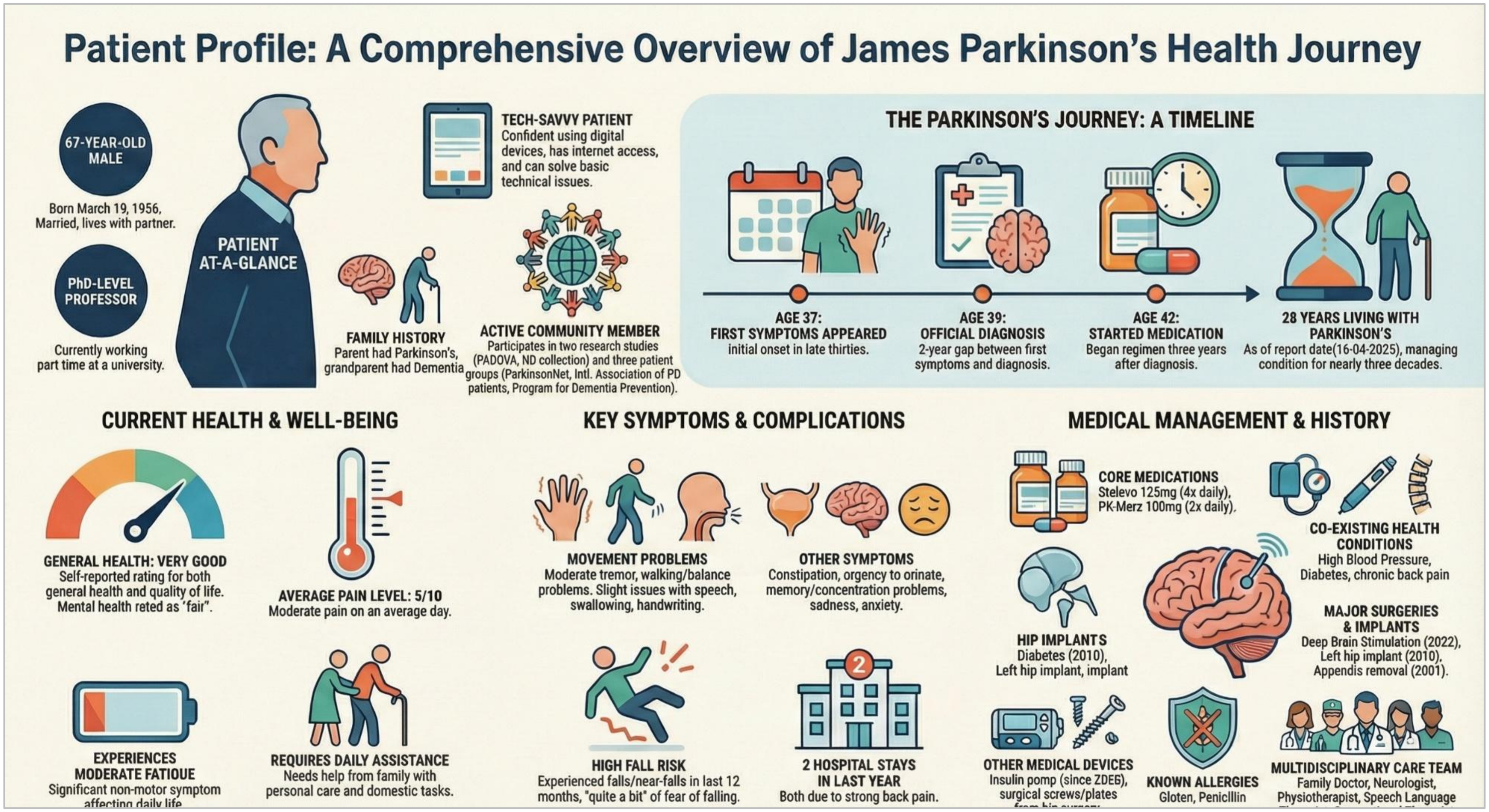

Supplementary Figure 3e. Examples for feedback report critique session (Video Report)

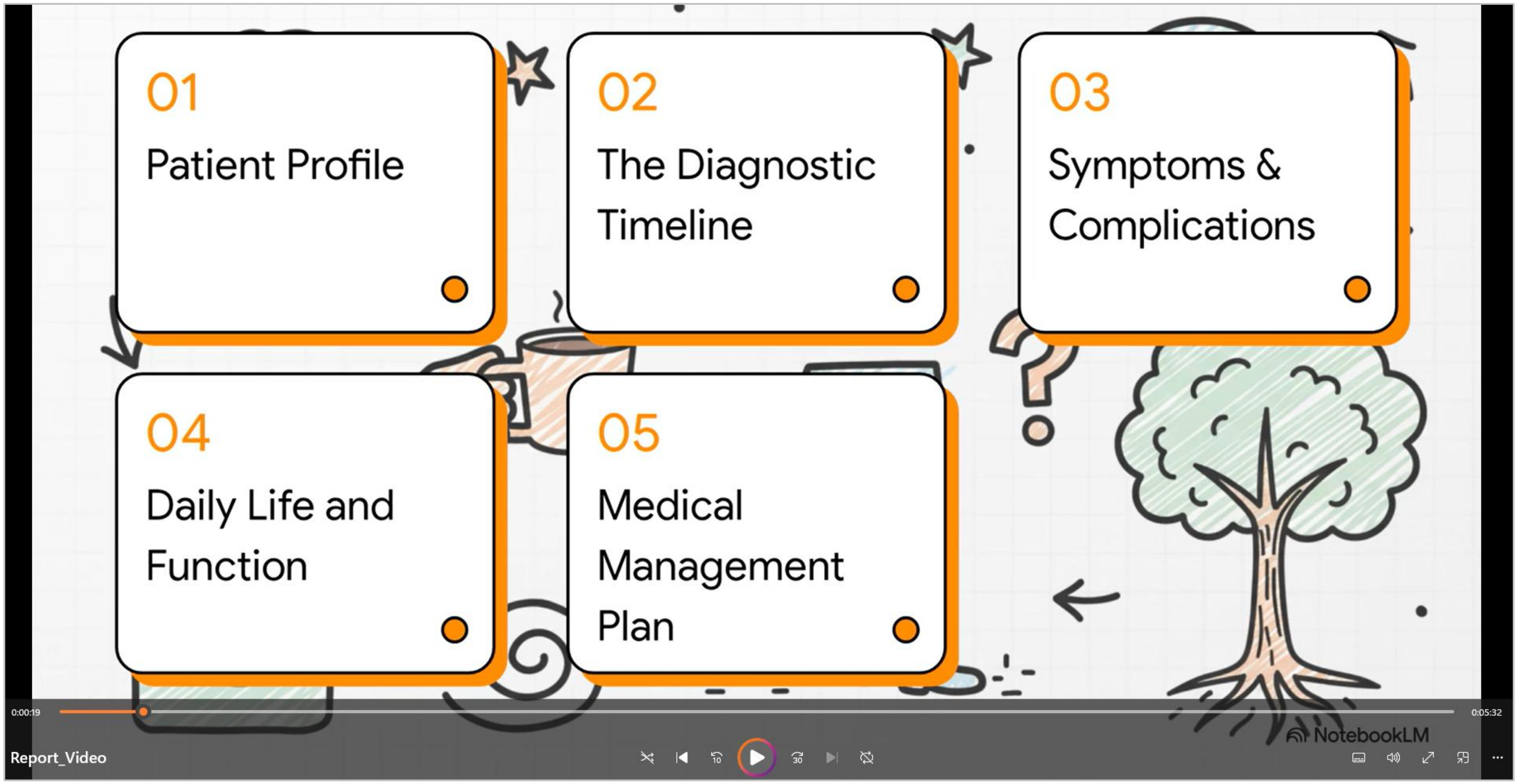

Supplementary Figure 4a. Voting exercise for data visualization preferences ($1^{st}$ exemplary topic)

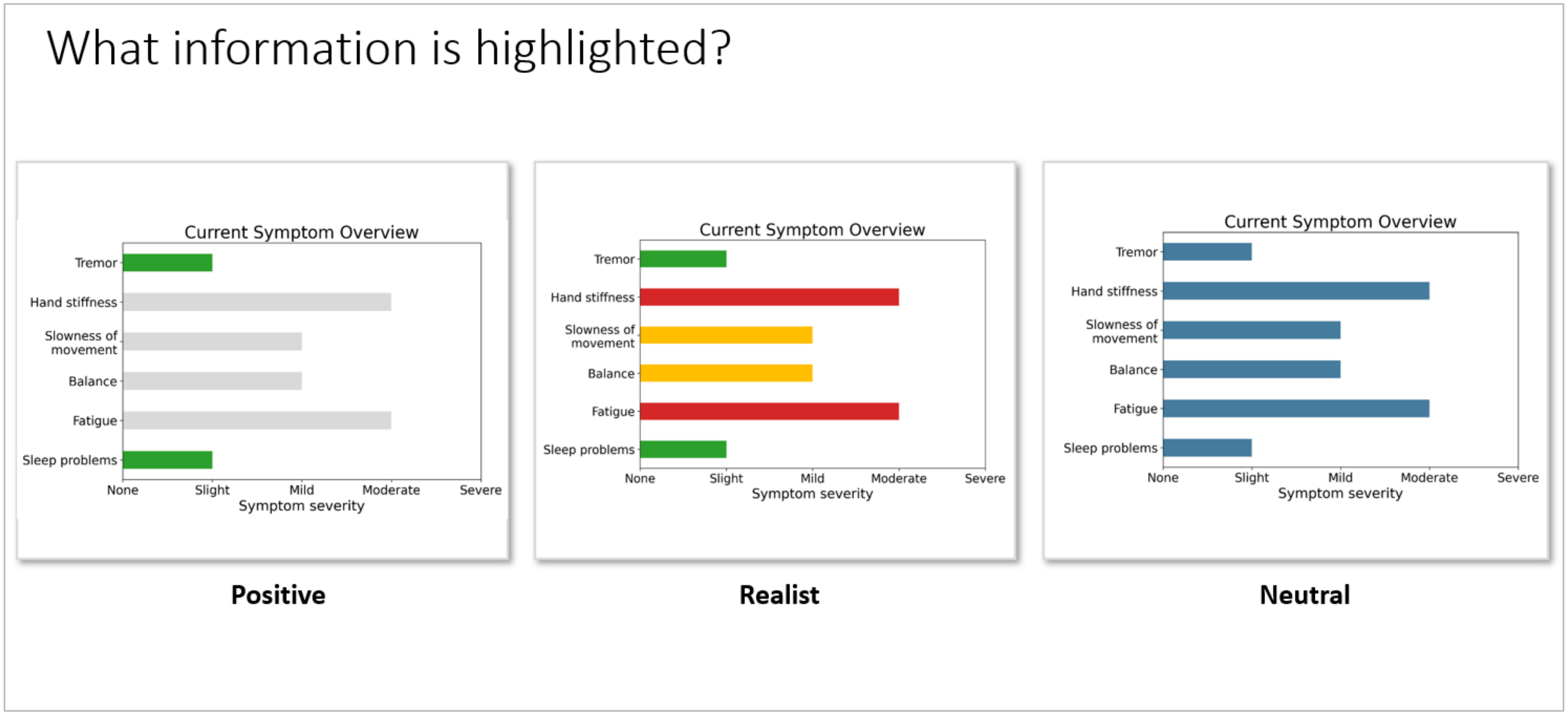

Supplementary Figure 4b. Voting exercise for data visualization preferences ($2^{nd}$ exemplary topic)

### Which format do you prefer?

**GRAPH**

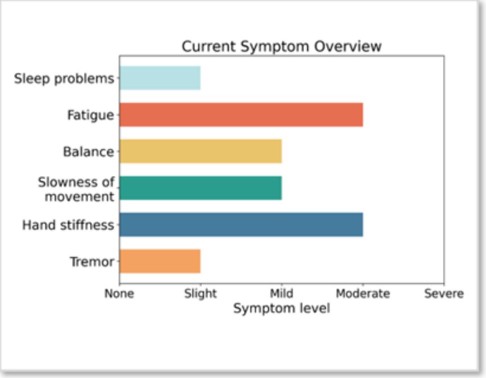


**TABLE**

| Symptom | Symptom level |
| --- | --- |
| Tremor | 1:Slight |
| Sleep problems | 1:Slight |
| Slowness of movement | 2:Mild |
| Balance | 2:Mild |
| Hand stiffness | 3:Moderate |
| Fatigue | 3: Moderate |

**RADAR OR OTHER**

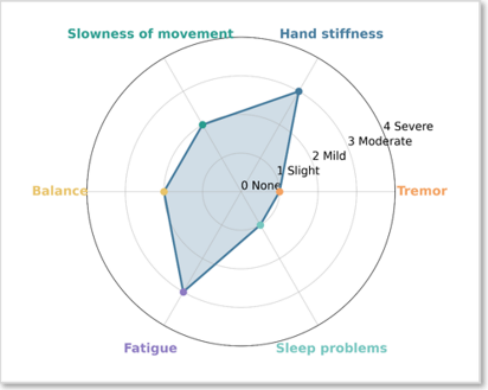


**TEXT**

At the moment , **tremor** and **sleep problems** are reported as slight.

**Slowness of movement** and **balance difficulties** are mild, while **hand stiffness** and **fatigue** are the most noticeable symptoms, both at a moderate level.

Overall, symptoms range from slight to moderate, with no severe symptoms reported.

Supplementary Figure 4c. Voting exercise for data visualization preferences ($3^{rd}$ exemplary topic)

### How would you like to compare your information?

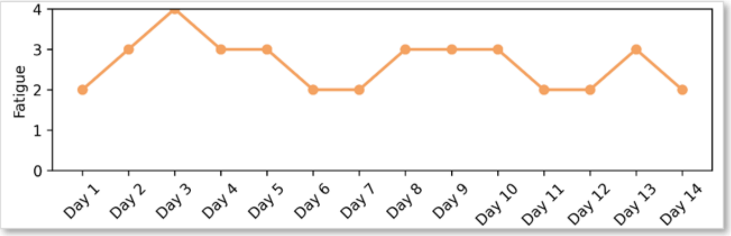


**No comparison**

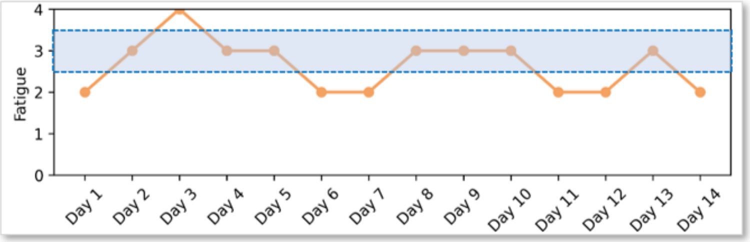


**Compared to others with Parkinson’s**

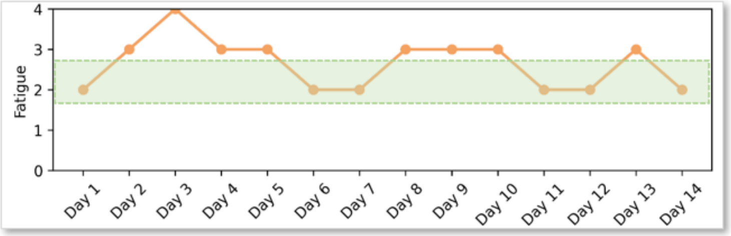


**Compared to your own**
(your average symptom level over last month)

Supplementary Figure 5. Templates for personal feedback report co-creation

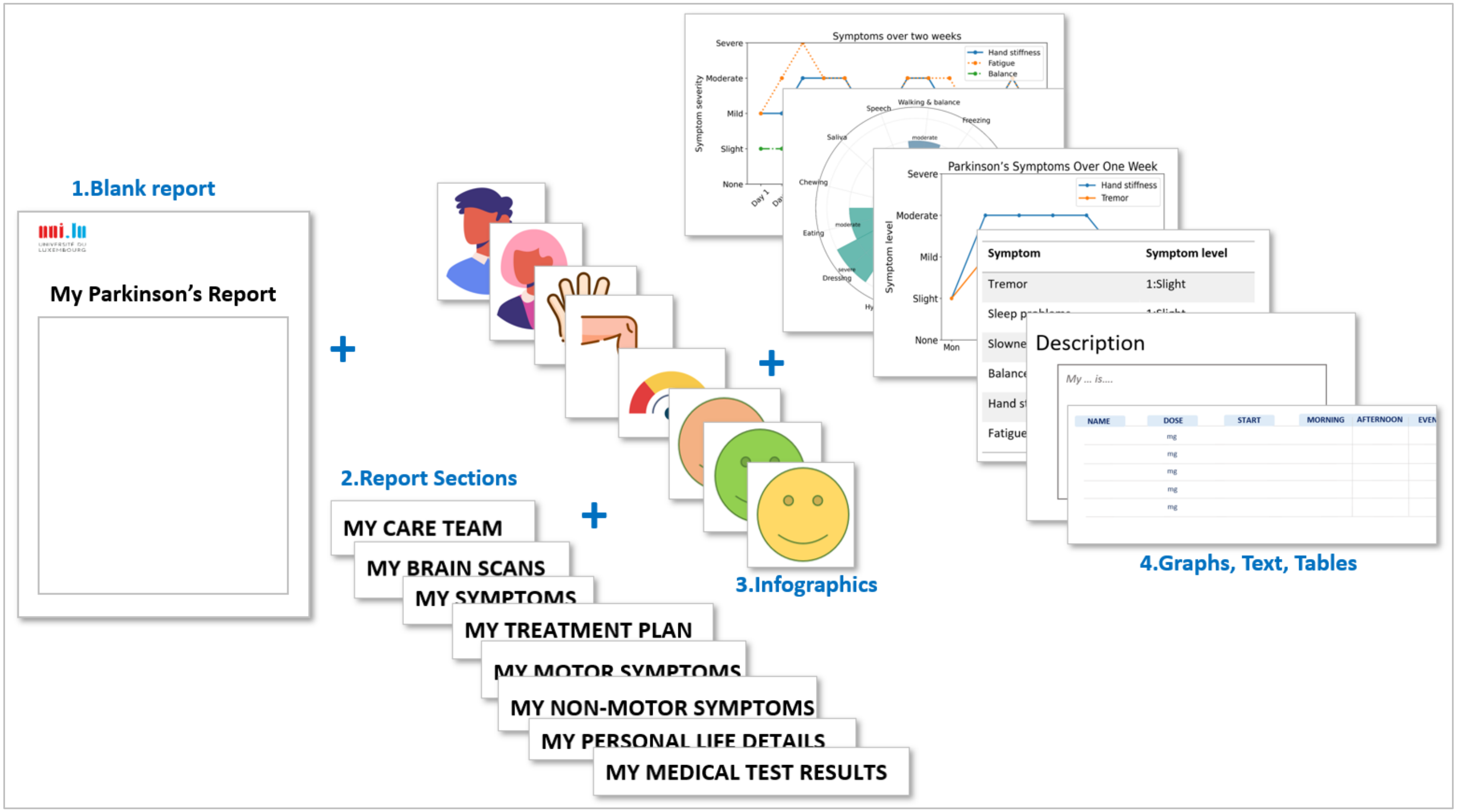
