## Supplementary File 4 - Design components for "Purposeful Self-Monitoring eDiary for Parkinson’s Disease: Mapping Design Components to Self-Awareness Construct"

Supplementary Table 3. Design components for *Self-monitoring* domain

| Formulated design components | User needs and requirements | Design space | FICS pillar | Equivalent WCAG 2.2 principle | Equivalent ISO 9241-110 principle | Specificity of design components |
| --- | --- | --- | --- | --- | --- | --- |
| 1.1 Prioritize automated sensor-based data capture for objectifiable parameters to reduce monitoring burden | Wearables are perceived as requiring less active user engagement, and it helps to account for lack of self-judgment and doubt in own objectivity. | Where feasible, design eDiaries to be compatible with third-party sensor-based devices because they can replace or complement self-reporting with automated data capture, particularly for frequently repeated or objectifiable parameters (such as mobility, tremor, sleep quality). If sensor-derived data is uploaded to eDiary, visibly separate it from patient-reported information for transparency. | F | Robust | User engagement | Self-monitoring specific |
| 1.2 Complement sensor recording with patient annotations to account for data capture errors, missing context and improve data interpretability | Patients who use wearable sensors notice episodic inaccuracies in recording and feel that automated data capture do not fully reflect their lived experience. For example, a device classified sleep as poor quality because the user woke up several times to use the toilet, whereas user perceives this as a normal sleep pattern and felt well rested the next day. | Sensor-derived data should be supplemented with structured or free-text patient annotations to account for potential inaccuracies, missing context, or mismatches between automated detection and patients’ lived experience. By confirming or correcting sensor-recorded events users can improve data interpretability and help distinguish clinically relevant changes from artefacts or personally normal variations | F | Understandable | User error robustness | Self-monitoring specific |
| 1.3 Provide flexible self-reporting modes to account for disease-related physical and cognitive limitations | PD manifestations vary substantially across users and overtime, requiring flexible self-reporting options that can be switched on spot due to temporal symptom fluctuations or due to persistent impairments. | Voice-based data entry can reduce barriers related to dexterity and touchscreen or mouse use. AI-guided oral or chat-based discussion interview may support users with cognitive slowing, concentration difficulties, that make self-paced reporting burdensome. | F | Operable | Suitability for the user’s task | PD-specific |

| | | | | | | |
|---|---|---|---|---|---|---|
| 1.4 Configure eDiary communication directionality according to users’ tolerance for device intrusiveness (device-lead vs user-initiated usage) | Patients differ in how much engagement with eDiary they tolerate. Those with busy daily schedules report having competing life priorities and limited attention capacity for secondary activities such as technology, therefore frequent reminders and proactive eDiary tasks may feel distracting or interfering. For those still struggling with disease acceptance, repeated prompts may also be perceived as unwanted reminder of having a disease. | eDiary should enable two engagement modes:<br><br>*Device-led communication mode* includes proactive reminders, scheduled tasks, prompts to complete questionnaires, which may reduce forgetfulness and support habit formation for self-observation<br><br>*Patient-initiated communication mode* allows to access eDiary tasks at user’s convenience without unsolicited interruptions, which may feel less disruptive, but increases a risk of missed entries and irregular self-reporting intervals | F | No clear WCAG equivalent | Controllability | Self-monitoring specific |
| 1.5 When device-led communication is used, configure reminder frequency and delivery channels to balance out intrusiveness with data completion | Users differ in technology engagement habits. Some users overlook or ignore push notifications because their mobile phones contain many apps already, making email reminders more noticeable. Others rarely check emails and perceive SMS notifications as stronger in capturing attention. Users differ in procrastination behavior – postponing eDiary tasks and eventually forgetting, which requires stronger or repeated nudges. | Allow users to configure reminder frequency and delivery channels (push notification, SMS, or email).<br><br>Consider a tiered reminder systems with gradual escalation from low-intrusion seldom prompts to more explicit frequent reminders when entries remain incomplete, but clinically important.<br><br>Define questionnaire expiry rules, to inform when delayed reporting is still valid, when retrospective reporting is accepted or when entries are no longer clinically meaningful. | F | Operable | Controllability | Self-monitoring specific |
| 1.6 Consider using pre-filled fields and reusing existing data from other sources to reduce manual self-reporting burden | Manual data entry is considered inefficient and burdensome especially when users are asked to report the same symptoms, functional impairments, other clinical details over time in different healthcare settings | Aim to minimize manual data entry by pre-filling information from available sources, such as e-prescriptions, hospital records, EHRs, or scanning medication barcodes instead of typing. Previous responses could be carried forward into new entries, allowing users to confirm or update changes rather than repeatedly re-enter the same information (e.g. for symptoms). | F | Understandable | Suitability for the user’s task | Age-specific |

| | | | | | | |
|---|---|---|---|---|---|---|
| 1.7 Enable consent-based caregiver involvement with role-specific access | Informal caregivers are important members of care team and already support patients across multiple self-management areas, with increasing involvement as disease progress and patient’s functional status decline. Self-monitoring may also be caregiver-assisted if technology can enable it safely. | Activate CG involvement with explicit patient consent and provide either a dedicated CG account or CG-reporting fields within the patient account. Visibly separate CG-reported information from patient-reported information to ensure transparency.<br><br>Access should be role-specific, allowing caregivers to contribute to self-reporting while restricting access to full feedback/overview if patients have privacy concerns. | F | No clear WCAG equivalent | Controllability | PD-specific |
| 1.8 Include algorithm-based intelligent questioning procedure to reduce unnecessary self-reporting repetition (adjust repetition to symptom severity, importance, expected variability) | Repeated questioning increases monitoring burden, particularly when users are asked about stable, non-affected, or personally irrelevant symptoms. Participants with prior experience in research data collection noted that studies tend to combine multiple questionnaires with overlapping content that require them to answer questions about the same symptom in slightly different formulations, which may feel redundant. | Apply algorithm-based questioning logic that adjusts repetition according to symptom relevance, severity, and expected variability. Stable or non-affected symptoms (e.g. hyposmia) should be asked less often or not repeated, while fluctuating or worsening symptoms should be monitored more frequently.<br>Set questioning order based on personal priority (user-prioritized questions) or clinical relevance (HCP-prioritized).<br>Avoid overlapping questions and ensure one clear item per symptom | F | Understandable | Suitability for the user’s task | PD-specific |
| 1.9 Include data capture and data transfer quality control indicators | Patients may feel uncertain whether they are handling or applying monitoring devices correctly, particularly when wearable sensors require precise placement, activation or wearing conditions. Continuous feedback is needed to become proficient with device handling (confirming accurate use or correcting mistakes) | Interfaces and sensors should provide clear feedback on incorrect use, including visible indicators confirming whether sensors are properly applied, actively recording, and successfully transferring data to research/care team. Such as including traffic-light colored LED lights on wearable sensor. | F | Robust | User error robustness | Self-monitoring-specific |
| 1.10 Define and communicate the purpose of self-monitoring upfront to motivate engagement | The purpose of self-monitoring within the care process is not always clear for patients. Self-reporting requires time and effort, yet its value remains unclear when questions feel personally irrelevant, patient effort is not acknowledged, self-monitoring reports are not included into clinical discussion and care team does not provide feedback on monitored data. | Provide clear, visible statements explaining the purpose and rationale of self-monitoring. When reporting serves a clinical purpose, the system should specify how HCPs will use the information, why certain questions are included, and how the collected data may support care decisions using concrete examples | I | Perceivable | User engagement | Self-monitoring-specific |

| | | | | | | |
|---|---|---|---|---|---|---|
| 1.11 If monitoring is conducted for clinical-decision making purpose, pre-configure self-monitoring intensity to match the clinical goals (e.g. fine-tuning meds; tracking progression) | Self-reporting may feel excessive or poorly justified when the same frequency is applied for different clinical purposes. Sustaining consistent high-frequency self-reporting over extended periods is unrealistic and may result in high monitoring burden and low adherence. | Offer pre-configured reporting modes that can be activated according to clinical or self-management goals. Such as episodic high-frequency reporting for fine-tuning medication (e.g. several entries per day over a short, fixed period) or continuous low-frequency reporting for long-term monitoring (e.g. monthly entries over one year).<br><br>These pre-configured questioning procedures should be applied consistently across patients and over time to ensure comparability and validity of clinical outcomes | I | No clear WCAG equivalent | Suitability for the user’s tasks | Age-specific |
| 1.12 If self-monitoring serves self-management, allow users to configure reporting frequency, timing to accommodate their routines | Patients have dynamic daily schedules that require flexibility in technology engagement, particularly when self-monitoring is expected over prolonged periods. Reporting capacity evolves with existing routines, professional career demands, leisure activities, holidays, temporal health deterioration (e.g. flu), disrupted schedules due to unforeseen circumstances (accidents, family issues) | Support flexible self-reporting frequency, timing and session length, allowing users to choose how often they report (e.g., daily, weekly, monthly), when reporting occurs (which hour and weekday), and whether entries are split into short but frequent sessions or completed as longer but seldom questionnaires. Consider including options to postpone reporting session, pause monitoring during temporal unavailability, and submit retrospective entries to account for disrupted routines. | I | Operable | Controllability | Age- specific |
| 1.13 Communicate self-reporting workload and required information upfront for users to prepare | Self-reporting requires time commitment and cognitive processing, which needs to be planned in advance. PD-related cognitive decline and general mental slowing due to aging can limit the ability to complete reflection-intensive self-reporting tasks at any time. Users needs to know the expected workload before starting, especially when reporting requires concentration and detailed historic information. | State what information will be requested and how long completion is expected to take, allowing users to plan. When historical or clinical details are required (e.g. dates of brain imaging, treatment received) users should be informed in advance to prepare relevant information from their records. When frequent repetition is required, the clinical rationale should be explicitly communicated as unexplained high-frequency questioning may feel excessive | I | Understandable | Self-descriptiveness | Self-monitoring-specific |
| 1.14 Align any time-sensitive entries with user's capacity (consider response window to ensure data validity and maintain realistic reporting expectations) | Time-sensitive reporting can be difficult for patients with cognitive problems/slowing, who may require longer period to fully complete the tasks, as they may postpone, pause and resume entries at different time points, making narrow response windows unfeasible. | Communicate the purpose and required timing of time-sensitive entries, such as hourly reporting of motor fluctuations. When precise timing is not mandatory, wider response windows should be available to accommodate slower engagement | I | Operable | Controllability | PD-specific |

| | | | | | | |
|---|---|---|---|---|---|---|
| 1.15 Define meaningful procedure for handling missing data – such as request for retrospective annotation to improve clinical interpretation | Full compliance with defined self-monitoring tasks should not be automatically assumed, as entries may be missed due to competing self-management demands, fluctuating health status, forgetfulness, or declining motivation over time. Missing data should not be treated as blank intervals, since they may carry clinical meaning. | Define and implement missing data handling procedures. After missed self-reports or sensor-wearing periods, the system should request a brief annotation in a neutral, non-judgmental tone, to indicate whether monitoring was forgotten, intentionally skipped, or prevented by poor health. This may help to distinguish random non-adherence from clinically meaningful gaps. | I | Understandable | Use error robustness | Age-specific |
| 1.16 Adapt questionnaire content to user's stage and clinical status (as opposed to providing uniform questionnaire to all users) - *adaptive content* | Patients report encountering disease information or questionnaire content that does not match their current care situation or functional status, because it addresses stages that they haven’t not yet reached or already moved beyond. While occasional mismatches may be tolerated, repeated exposure to poorly timed or irrelevant content can feel frustrating. Early-stage patients may not want to be confronted with advanced-stage topics, while advanced-stage patients may perceive basic or no longer applicable questions as redundant. | Organize questionnaires into stage-specific sets. Where feasible, consider adapting it to the individual user’s clinical and care context (e.g. avoid mobility questions that are no longer applicable to patients in a wheelchair).<br><br>Content should also be adapted to regional settings, such as including commonly used medical terminology, local medication names and treatment options. | C | No clear WCAG equivalent | Suitability for the user’s task | PD-specific |
| 1.17 Allow users to select questionnaire content (e.g. symptoms of choice) to accommodate personal care priorities – *adaptable content* | Patients want to choose symptoms and impairments that reflect their own care priorities, daily burden, personal curiosity, or areas they feel able to modify. Monitoring only HCP-selected information may feel less relevant when it does not address patient goals. | When reporting serves personal self-management, allow users to select symptoms/health metrics of interest.<br>Extend monitoring scope to include lifestyle and contextual factors that could impact symptom changes (e.g. physical activity, nutrition, sleep quality, energy levels, weather); disease-management metrics (e.g. medication timing, medication stock remaining, non-pharmacological therapies, medication side effects) or other non-clinical monitoring targets that could be activated by patients themselves. | C | No clear WCAG equivalent | Controllability | PD-specific |
| 1.18 Design more detailed questionnaires and symptom-specific response formats to capture granular changes and experience | Patients report struggling to make a judgment when reporting symptoms because response formats and question formulations do not always capture the granularity of their lived experience | Avoid using binary "Yes/No" options as these feel too simplistic. Broad ordinal scales with uniform response levels should be complemented with symptom-specific statements, because details help to make a better decision. Ordinal scales should include two fields to capture both severity and frequency, as symptoms can be severe but occasional, or mild but persistent. For fluctuating symptoms, reporting should | S | Understandable | Suitability for the user’s task | PD-specific |

| | | | | | | |
|---|---|---|---|---|---|---|
| | | distinguish between severity in best and worst states. Avoid using abbreviations unless publicly known. | | | | |
| 1.19 Use lay vocabulary to avoid the feeling of over-medicalization | In the early years after diagnosis people may still struggle to accept new identity of being a patient and aim to continue life as before diagnosis. While medical terminology is encountered and expected in clinical settings, eDiaries are used in the home environment and should align with the language of ordinary daily life. | eDiaries should avoid medicalized terms or replace it with more neutral lay language terms. For example, terms “patient, caregiver, institutionalized” replaced by “person with PD, partner, family member, living in a long-term care home”.<br><br>When material (e.g. feedback reports) is intended for both patients and HCPs, consider generating separate versions: medical terminology preserved for HCP-facing reports, and lay, non-medicalized language applied for patient-facing output. | S | Understandable | Conformity with user expectations | PD-specific |

F – Functions and Events, I – Interaction and Usability, C – Content and Structure, S – Style and aesthetics. PD- Parkinson’s disease. WCAG 2.2 - Web Content Accessibility Guidelines. ISO 9241-110 – International Organization for Standardization, Ergonomics of human-system interaction principles. eDiary – electronic diary.

Supplementary Table 4. Design components for *Reflection and Decision-making* domain

| Formulated design guidelines | User needs and requirements | Solution space | FICS pillar | Equivalent WCAG 2.2 principle | Equivalent ISO 9241-110 principle | Specificity of design components |
| --- | --- | --- | --- | --- | --- | --- |
| 2.1 Stimulate deeper decision-making through guided reflection and symptom-specific follow-up questions | Users value feedback that helps them interpret the meaning of health changes as opposed to just pointing out an obvious problem. Deeper reflection can help patients move beyond immediate symptom recognition, anticipate future challenges, and prepare to discuss it with care team. | Provide symptom-specific follow-up questions when a symptom is reported as problematic, guiding users to reflect on any relevant patterns. For example, when pain is flagged as key concern, prompt user to consider its intensity, duration, fluctuation pattern, type and location, timing, and aggravating or relieving factors. Equivalent follow-up logic should be generated for other PD-related manifestations. | F | Understandable | Suitability for the user’s task | Age-specific |
| 2.2 Support existing data interpretation habits - offering both interface-based interactive visualizations and paper-based static reports | Patients often combine digital and analogue practices across self-monitoring tasks. While self-reporting may be completed digitally, data interpretation and reflection may feel easier on paper for users who generally prefer printed medical documentation, as they have a habit of highlighting, annotating, organizing and comparing reports in physical folders. | Provide both interactive interface-based visualizations and printable PDF exports. Maintain consistent visualization principles across formats, so users can switch between digital and paper-based reports without relearning the layout or interpretation logic. | F | Perceivable | Conformity with user expectations | Age-specific |
| 2.3 Prior to device onboarding, evaluate user acceptance of device feedback and define data interpretation responsibility and adapt data flow accordingly | Not all users wish to engage with device-generated summaries for personal reflection. HCP-led data interpretation may be especially important for users with lower health literacy, lower confidence in analyzing health information, or concerns about facing negative results without a clear action plan. | Allow users to choose whether eDiary feedback is fully shown, limited/filtered, or reserved for clinical interpretation only. Enable automated monitoring report sharing with care team so that interpretation and decision-making can be done jointly or exclusively by physician (raw data bypassing patient). Where physician review is not feasible, include extended care team (nurses, care managers) who can provide first-level feedback and, if needed, escalate complex cases to specialists. | I | No clear WCAG equivalent | Controllability | Age-specific |

| | | | | | | |
|---|---|---|---|---|---|---|
| 2.4 Consider user's psychological status and coping capacity when presenting graphical feedback | Device feedback may provoke anxiety or distress when it highlights deterioration, irreversible changes, or impairments beyond personal control. This response may be amplified by lower disease acceptance or poorer psychological coping, particularly when negative changes are presented through graphically intense feedback. | Inform upfront that eDiary outputs may show health deterioration (include disclaimers).<br><br>Present negative or deteriorating results transparently but with visually non-alerting strategies.<br><br>Lower-intensity presentation modes should be available, such as neutral color palettes (e.g. blue or grey) instead of traffic-light severity coding (green, yellow, red); consider text-based summaries instead of graphical figures; avoid displaying non-affected symptoms, as some users may imply that these symptoms are expected to appear in the future. | I | Perceivable | Conformity with user’s expectations | PD-specific |
| 2.5 Consider user's cognitive load, information processing capacity and include low-complexity, consistent, familiar feedback - favor simplicity over modernity | Reflection on personal health data may be limited by ageing-related and PD-related cognitive slowing, lower familiarity with graphical formats, and varied graph literacy. Visually dense or graphically complex feedback can feel modern and sophisticated but may increase interpretation burden. | Prioritize a small number of actionable indicators and avoid excessive data density. When many data points are necessary, reduce visual complexity by enlarging graphs, adding additional report pages, or splitting information across separate views, windows<br><br>Familiar formats, such as bar or line graphs, should be prioritized over novel or complex visualizations, and each graph should include a clear instruction on how to read it.<br><br>Color use should be limited and purposeful; with each color carrying a meaning (e.g. one color per one group of symptoms)<br><br>Similar data (e.g non-motor symptoms) should be sorted in groups, but avoid overly layered hierarchical structures (multiple levels of subsections)<br><br>Avoid any decorative design elements that do not add clinical meaning (lines, symbols, pictograms). | C | Perceivable | Suitability for the user’s task | Age-specific |

| | | | | | | |
|---|---|---|---|---|---|---|
| | | Visual layout should remain consistent over time, with key data points kept in fixed positions, even when information is added or removed so that new information can be interpreted without re-learning the structure of graphs.<br><br>If some information (e.g. non-affected symptom) is currently not shown but expected to appear in the future – keep a placeholder for it in figures, so the overarching structure and data ordering remains the same. | | | | |
| 2.6 Provide novel feedback that stimulates reflection, curiosity and engagement, rather than confirming obvious health facts (e.g. showcase symptom patterns, fluctuations, inter-relations between the symptoms) | Patient interest to engage with self-monitoring depends on whether they can discover something new from their data. Feedback that only confirms obvious or already known observations does not encourage deeper reflection and weaken motivation to sustain self-monitoring. (e.g. Simply sorting the symptoms based on severity) | Reveal patterns that users could not easily infer from daily experience alone. Consider anchoring data to meaningful time points or events, such as before and after treatment change, highlight fluctuation patterns, interplay between symptoms and contextual factors (mood, medication timing, physical activity intensity, sleep quality or any user-specific daily life variable) | C | No clear WCAG equivalent | User engagement | Age-specific |
| 2.7 Provide optional data comparisons (with personal history, peers, normative values) | Comparisons are a key strategy for stimulating self-reflection as they help to appraise own health status in a broader picture. In-depth comparisons may increase the perceived value of eDiaries if isolated data points can be evaluated against defined reference points. However, comparisons may expose negative patterns (e.g. faster disease progression than similar peers) that some users may not be ready to confront. | Provide optional comparison modes that users can enable or disable, including longitudinal self-comparison, and where appropriate, with normative benchmarking (age-matched individuals), and peer-based comparison (other similar PD patients).<br><br>If peer comparisons are provided, state which characteristics were used to define the comparison group, (age, sex, education, disease duration or stage, treatment status) | C | No clear WCAG equivalent | Controllability | Age-specific |

| | | | | | | |
|---|---|---|---|---|---|---|
| 2.8 Provide validated global status scoring for quick one-shot overview | Users with stronger analytical skills or higher cognitive function may have the capacity to process multiple data points, whereas others favor selected information or aggregated feedback to facilitate and speed up reflection. | Where applicable, develop global scoring algorithms that enables users to follow their health evolution over time at a glance. Such scores should be clinically meaningful, validated through data-driven approaches and accompanied by transparent explanation of how it was developed, what score changes are considered meaningful. | C | No clear WCAG equivalent | Suitability for the user’s task | Age-specific |
| 2.9 Include interactive data visualizations that users can modify according to their preferences | Depth of engagement with personal health data varies substantially across users and may change over time as self-management needs evolve. Some favor concise, high-level summaries, whereas others seek more detailed visualizations to explore specific questions, such as how certain food affects symptom severity or how their current status compares with one year before. | Provide adjustable visualization settings and filtering functions that allow to switch between summary and detailed views<br><br>Allow to select which symptoms are displayed together and switch between cross-sectional multi-symptom overview or longitudinal single-symptom graphs.<br><br>Provide adjustable time windows to examine short-term versus long-term changes<br><br>Add free-text annotations to graphs to explain observed changes, and retrospectively edit entries to correct mistakes or update interpretations when judgement changes. | S | Understandable | Controllability | Self-monitoring-specific |

F – Functions and Events, I – Interaction and Usability, C – Content and Structure, S – Style and aesthetics. PD- Parkinson’s disease. WCAG 2.2 - Web Content Accessibility Guidelines. ISO 9241-110 – International Organization for Standardization, Ergonomics of human-system interaction principles. eDiary – electronic diary.

Supplementary Table 5. Design components for *Gaining Understanding* domain

| Formulated design guidelines | User needs and requirements | Solution space | FICS pillar | Equivalent WCAG 2.2 principle | Equivalent ISO 9241-110 principle | Specificity of design components |
|---|---|---|---|---|---|---|

| | | | | | | |
|---|---|---|---|---|---|---|
| 3.1 Include complementary educational material that explains self-monitored information | Self-monitoring alone may have limited value if users are not supported in understanding what their observations mean. To appraise monitored changes in a broader context, users may need educational support that connects personal data with textbook information about the disease. | Integrate complementary and up-to-date educational material alongside self-monitoring feedback. Consider including broader topics that cover PD mechanisms, symptom management strategies, existing treatment options, and latest advances in research. | F | No clear WCAG equivalent | Suitability for the user’s tasks | Age-specific |
| 3.2 Provide gradual digestible learning mode to not overload users with new information – delivering small amounts of information continuously | Users differ in how much disease-related information they are willing or able to process at once, with many preferring gradual, portioned learning (e.g. small pieces of information at once) rather than receiving all information upfront. | Provide simple educational material by default, with optional links to more detailed resources for users who want deeper understanding. Tiered education should be device-led, delivering selected information gradually and continuously in response to monitored health parameters, rather than relying on users' personal motivation to seek out and study content independently. | F | No clear WCAG equivalent | Suitability for the user’s tasks | Age-specific |
| 3.3 Provide multi-modal education to balance and diversify information delivery (gradual complexity, positive tone, diverse formats - audio, video, text, picture-based) | Patient preferences for learning style are shaped not only by PD-related impairments, but also by broader individual characteristics, previous learning habits, cognitive capacity. Educational needs evolve across the disease journey, with early-stage patients requiring different information than those living with more advanced PD. | Provide educational content in multiple formats, including written, visual, audio, and video-based material.<br><br>Calibrate the complexity - avoiding both overly scientific/ medical vocabulary and but also too simplistic explanations and colloquialism that don’t feel professional.<br><br>Material should be framed constructively, but positively especially when addressing difficult or delicate topics, to not add unnecessary emotional burden.<br><br>Information should be stage-specific, preventing early-stage patients from being prematurely exposed to advanced-disease content, and avoiding repeated basic information for later-stage patients whose needs have already evolved. | F | Perceivable | Conformity with user expectations | PD-specific |

| | | | | | | |
|---|---|---|---|---|---|---|
| 3.4 Include evidence-based, transparently sources educational content to strengthen its' value and grounding it in scientific findings and clinical expertise | Patients are cautious when searching for disease-related information because public sources, particularly the internet, contain heterogeneous content that is not always produced, verified, or updated by clinical professionals. Users value information that is accurate, evidence-based, and transparently sourced. | Educational content should be evidence-based, fact-checked, and supported by multiple converging sources where possible. Fact-checking should involve verifying information, including emerging discoveries or updated recommendations, against several independent and reputable sources before it is presented to users. Recommendations should be grounded in scientific publications, clinical guidance, or reputable institutions, such as hospitals, academic organizations, professional societies, and patient associations. Original sources should be cited transparently so users can understand where information comes from and assess its credibility. | C | No clear WCAG equivalent | User engagement | Age-specific |
| 3.5 Provide practical information and self-management advice (clinically verified tips and peer-to-peer advice) | Clinicians are often viewed as highly reliable sources for answering questions about disease mechanisms and treatment suitability, but time-limited clinical encounters may not fully address lived-experience needs, local support options, or practical coping strategies. Disease mechanisms and treatment options provide important foundational knowledge, but patients place greater value on practical guidance when managing PD in daily life. Patients seek day-to-day self-management guidance from peers, associations, or community sources. | Provide practical self-management information alongside clinical education (available local resources, such as social workers, rehabilitation services, non-pharmacological therapy options, specialized care centers).<br>Educational material may be informed by shared experience from other patients and broader community (peer-generated tips and recommendations)<br><br>Experiential peer-to-peer advice (’’what worked for me’’) should be clearly distinguished from clinically verified recommendations/guidelines. | C | No clear WCAG equivalent | Suitability for the user’s task | Age-specific |
| 3.6 Include symptom dictionary to support more accurate self-reporting | Patients often encounter medical vocabulary in clinical reports, consultations, and scientific or public health information, but the corresponding lay meaning is not always clear. Accurate self-reporting requires users to understand symptom terminology well enough to distinguish clinically different manifestations, such as tremor and dyskinesia, while also recognizing | Include a comprehensive symptom dictionary that explains which symptoms may be related to PD, ageing, or other health conditions.<br><br>Each entry should retain both the medical term and its lay-language equivalent, explain what the symptom means in daily life, and include common synonyms or patient-used expressions. | C | Understandable | Suitability for the user’s task | Age-specific |

| | | |
|---|---|---|
| | common synonyms, such as dizziness and vertigo, pain and ache. This may be particularly important for less recognized non-cardinal or non-motor PD symptoms, which may be discussed less frequently in routine care | Audio pronunciation may be added to help users recognize medical terms in spoken consultations, particularly for Latin- or Greek-derived terminology.<br><br>Where relevant, video examples of visible or motor symptoms may also be included to help users understand how symptoms present in practice. |

F – Functions and Events, I – Interaction and Usability, C – Content and Structure, S – Style and aesthetics. PD- Parkinson’s disease. WCAG 2.2 - Web Content Accessibility Guidelines. ISO 9241-110 – International Organization for Standardization, Ergonomics of human-system interaction principles. eDiary – electronic diary.

Supplementary Table 6. Design components for *Self-management* domain

| Formulated design components | User needs and requirements | Solution space | FICS pillar | Equivalent WCAG 2.2 principle | Equivalent ISO 9241-110 principle | Specificity of design components |
|---|---|---|---|---|---|---|
| 4.1 Define and include additional functional components that cover full self-management spectrum | Self-monitoring alone addresses only a narrow part of PD self-management. Some users favor more integrated eDiaries that support not only symptom reporting, but also communication, education, behavior change, peer support | Combine self-monitoring with complementary self-management functions where appropriate, such as secure communication with the care team, educational material, medication reminders, practical tips or recommendations, exercise training, calendar functions for appointments or tasks, and other context-specific functional components | F | No clear WCAG equivalent | Suitability for the user’s task | Age-specific |

| | | | | | | |
|---|---|---|---|---|---|---|
| 4.2 Consider modular design, allowing users to customize interface by enabling and disabling functional components | Some users may prefer low cognitive load and a simple “one app, one function” approach, whereas others may value a comprehensive multi-component system that combines several self-management tools. Components that are not personally relevant may increase interface clutter and make the system feel unnecessarily complex. | Functional components should be hidden or disabled when they are not needed. Users should be able to configure which modules are visible so that the interface remains aligned with their current self-management priorities. | F | Understandable | Controllability | Age-specific |
| 4.3 Classify feedback by actionability - highlight areas that patients could improve | Patients recognize that PD can affect multiple body systems, with symptoms differing in intensity, relevance, and pace of progression. This makes it difficult to understand where one stands in the disease trajectory across different domains and what could be done to improve health situation. Users favor feedback that distinguish between stable or less modifiable limitations, changes requiring clinical discussion, and areas where self-management action may still be possible. | Highlight actionable areas for improvement alongside stable domains, strengths, and persistent limitations. Similar to a school report, outputs should show not only what has changed, but which changes may require acceptance due to irreversible progression, clinical follow-up, or practical/modifiable behavior | F | No clear WCAG equivalent | Suitability for the user’s task | PD-specific |
| 4.4 Propose action based on monitored information | Users may feel unable to act on the information they report, either because the data appear actionable only for HCPs or because patients do not know which practical steps to take in response to identified problems. | Connect monitored information to clear, feasible self-management guidance. For example, gait or balance problems may trigger mobility exercises, dexterity difficulties may trigger hand-training activities, and clinically relevant changes may trigger prompts and a script to discuss the symptoms with the care team. Guidance should remain practical, and symptom-specific | F | No clear WCAG equivalent | Suitability for the user’s tasks | Self-monitoring-specific |

| | | | | | | |
|---|---|---|---|---|---|---|
| 4.5 Include data-driven predictions that translate self-monitored information into self-management action | Patients favor feedback that helps them not only to reflect on retrospective health issues but also to anticipate expected health changes prospectively. Predictive feedback may support more proactive self-management planning and foresee challenging periods ahead. | Predictive feedback may support timely planning such as distinguishing expected symptom fluctuations from possible deterioration, forecasting periods when health may temporarily worsen, and identifying aggravating factors such as stress, infections, medication timing, food intake, sleep, mood, or activity patterns that affect certain symptoms.<br><br>Such predictions should be based on appropriately developed and validated data-driven algorithms, with transparent explanations of how predictions are generated, what level of uncertainty they carry, and how they should be used to support self-management rather than replace clinical judgement. | F | No clear WCAG equivalent | Suitability for the user’s tasks | Age-specific |
| 4.6 Make caregiver roles and daily support responsibilities visible in feedback reports | As PD advances, patients increasingly rely on informal caregivers for daily self-management, including medication routines, mobility, appointment coordination, household tasks, personal care, and communication with healthcare services. Standard self-monitoring diaries tend to prioritize physical status and underrepresent patient’s autonomy / dependency, and care-support needs. | Make caregiver involvement visible in eDiary by documenting which daily-life activities are assisted, shared, or taken over by a caregiver. Reports may include concise care-planning indicators, such as whether a caregiver manages the report on behalf of the patient, documented enduring power of attorney signed or preferred contact details, limited patient’s decision-making capacity (e.g. dementia status), and relevant advance-care preferences (brain donation consent signed, preference for no life-sustaining treatment in critical situations).<br><br>Because these data are sensitive, it should be included only with appropriate consent, role-specific access, and alignment with local legal and clinical documentation standards. | C | No clear WCAG equivalent | Suitability for the user’s tasks | PD-specific |

F – Functions and Events, I – Interaction and Usability, C – Content and Structure, S – Style and aesthetics. PD- Parkinson’s disease. WCAG 2.2 - Web Content Accessibility Guidelines. ISO 9241-110 – International Organization for Standardization, Ergonomics of human-system interaction principles. eDiary – electronic diary.

Supplementary Table 7. General design components across all SA domains

| Formulated design components | User needs and requirements | Solution space | FICS pillar | Equivalent WCAG 2.2 principle | Equivalent ISO 9241-110 principle | Specificity of design components |
|---|---|---|---|---|---|---|
| 5.1 Enable user-controlled, rapid on-demand sharing of self-monitoring reports with healthcare professionals, peers, family, or other third-parties, who are not connected to the eDiary system | While patients may use a specific eDiary system, their wider support network may not be onboarded to the system. These third-party individuals may still benefit from concise self-monitoring summaries in specific situations, such as brief consultations with new specialists, administrative encounters, emergency care situations, informal peer-to-peer exchange, healthcare services while abroad. | Support rapid, point-of-need, user-controlled sharing mechanisms of concise self-monitoring summaries. Consider strategies like expiring QR codes, temporary secure access links that do not require full registration, indicators on national insurance cards showing that patient summaries exist. Access should be time-limited, consent-based, with tracked access record and restricted to relevant information when clinically necessary. | F | No clear WCAG equivalent | Controllability | Self-monitoring-specific |
| 5.2 Provide multi-device access to enable flexible, context-independent engagement with the system | Self-monitoring is not performed in a single fixed context – it occurs flexibly at home, during daily routines, between activities, or when users have spare time and access to medical records. The most suitable device may therefore depend on the reporting task: detailed or document-based entries may be easier on a desktop computer, whereas short questionnaires or brief symptom updates may be more feasible on a mobile phone. Some users favor routine-based home reporting on a fixed schedule (e.g. every Sunday morning), whereas other favor flexible, on-the-go reporting by phone when time allows. | Provide flexible access across devices (mobile phones, tablets, and desktop computers). The interface should support cross-device continuity, allowing users to maintain the account connected and active across devices.<br>Option to start, continue, or review entries on the device that best matches the task, such as completing short questionnaires on a phone and more detailed entries on a computer and flexibly switch in between the devices. | I | Perceivable | Controllability | Self-monitoring-specific |
| 5.3 Include several onboarding to eDiary procedures | Interface complexity can become a barrier to self-monitoring when users have limited technology experience, low confidence in own abilities, or PD-related cognitive and | Prioritize simple, self-explanatory interfaces with low graphical complexity and clear navigation. | I | Understandable | Learnability | Self-monitoring-specific |

| | | | | | | |
|---|---|---|---|---|---|---|
| (e.g. self-paced, assisted) & ongoing troubleshooting support to accelerate system adoption | motor difficulties. Even simple interfaces may require minimal guided onboarding due to device novelty. | Provide flexible onboarding options: self-paced onboarding with tutorial videos or image-based manuals for confident users, as well as in-person guided training by a nurse or trained specialist who can invite first-time users to supervised testing sessions and onboard patient’s at their pace. Provide on-call troubleshooting for users who need more intensive support (e.g. hotline).<br><br>Where data protection laws allow, include secure remote-support functions that allow authorized specialist to connect to user’s device remotely and troubleshoot technical issues in real time (remote desktop principle) | | | | |
| 5.4 Build trust through visible safety, security and quality marks (e.g. third-party certificates) | Patients report struggling to judge whether an app or digital system is of good quality, safe and will be beneficial to them. Initial choice depends less on anticipated health benefits it could bring, but rather on trustworthiness – how credible, safe and professionally-endorsed the device appears at first glance. Patients pay attention to the device provider, data-handling procedures, safety and quality labels, and visible indicators that device has been tested or endorsed by reputable sources. | Make safety, security, and credibility visible through clear indicators of where data are stored, who can access them, and what evidence or testing supports system claims. Trustworthiness may be further strengthened through third-party verification or endorsement labels from reputable non-commercial institutions, such as governmental or regulatory authorities, PD associations, major hospitals, academic organizations, or professional societies. | C | No clear WCAG equivalent | User engagement | Self-monitoring-specific |
| 5.5 Allow interface customizability to address accessibility needs | Visually-complex design elements may increase mental effort and reduce usability, particularly for users with visual or cognitive limitations. | Allow users to modify interface elements such as font size, button size, spacing, layout proportions, and color palette. If sophisticated graphical design is used to show modernity, then a simplified interface mode should also be available to reduce graphical complexity and visual load. | S | Perceivable | Controllability | Age-specific |

F – Functions and Events, I – Interaction and Usability, C – Content and Structure, S – Style and aesthetics. PD- Parkinson’s disease. WCAG 2.2 - Web Content Accessibility Guidelines. ISO 9241-110 – International Organization for Standardization, Ergonomics of human-system interaction principles. eDiary – electronic diary.
