## Supplementary File 3 - Interview qoutes for "Purposeful Self-Monitoring eDiary for Parkinson’s Disease: Mapping Design Components to Self-Awareness Construct"

**Supplementary Table 1**. Semi-structured interview quotes with respective themes, sub-themes, codes and IDs.

| Participant ID | Themes | Sub-themes | Code | Quote ID | Illustrative quotes |
| --- | --- | --- | --- | --- | --- |
| PwPD3 | PwPD in early adaptation phase | Struggles with disease acceptance and coping | Knowledge acquisition is too time consuming | Q1 | Interviewer: Have you ever tried to Google the words like dyskinesia or all these different medical terms?<br>Participant: Yeah. And it just takes so much time. Like I cannot. I don’t have that much time. |
| PwPD4 | PwPD in early adaptation phase | Struggles with disease acceptance and coping | PD management brings additional tasks within other life priorities | Q2 | It’s just how I see it—it’s the time commitment. The time that we have to... to set aside time for Parkinson’s, for physical and educational exercises. It annoys me a little—it takes some time, and I always feel like I’m not making progress on my other projects. That’s normal if you want to work. It was the same back then, when I had a job—I had to do other things in my free time. And free time wasn’t exactly abundant. (Translated from French) |
| PwPD5 | PwPD in early adaptation phase | Struggles with disease acceptance and coping | Competing life priorities | Q3 | I've not really gone into an awful lot of research into Parkinson’s. Not in details. One of the reasons for that was that at the end of last year and beginning of this year, I was diagnosed with cancer. Okay. So in March I had surgery. Uh, so I've been dealing with that in the meantime and with the issues of that. |
| PwPD2 | PwPD in early adaptation phase | Struggles with disease acceptance and coping | Lack of information from doctors at the time of diagnosis | Q4 | I'm pretty sure that for somebody who is completely new, just diagnosed yesterday, they are a little bit lost because their doctors didn't tell them very much - "Just take your medicine and come back in three months." |
| PwPD3 | PwPD in early adaptation phase | Struggles with disease acceptance and coping | Medical information sources too detailed and therefore not accessed | Q5 | Interviewer: Thinking about the vocabulary that is used in these [public information] sources…<br>Participant: Some can be very detailed. Yeah.<br>Interviewer: How do you find your way around it?<br>Participant: I close it (laughs). |
| PwPD3 | PwPD in early adaptation phase | Struggles with disease acceptance and coping | Unable to interpret personal health information | Q6 | To me, to look at medical reports like, you know, I don't know what I'm looking at. Like, you know, because even like when I got the scan results it was my son that was looking at them like, you know, and yes, they had they wrote it in English, you know, but to me it just didn't mean anything. I'd say it's the knowledge I don't have. |

| | | | | | |
|---|---|---|---|---|---|
| PwPD3 | PwPD in early adaptation phase | Struggles with disease acceptance and coping | Lay language terms favored over medical vocabulary | Q7 | A lot of these [medical terms], um, you look up and it's all the Parkinson's terms, but you don't know what they all are. So it takes you so long to have to say ’’well, what is that?’’ Oh, no, that doesn't affect me. So, um, I think if it's easy, but, you know, plain language, I think. |
| PwPD5 | PwPD in early adaptation phase | Struggles with disease acceptance and coping | Progressive learning and low trust in public information | Q8 | I always try and understand. I read literature. The internet is a marvelous place. It's also a very dangerous place. So it's a question of being very selective about and double checking everything that you... or triple checking or verifying the sources and the veracity of the sources that you're using. So I do use it. I will start looking a bit more about Parkinson's now that the cancer has partially resolved. |
| PwPD5 | PwPD in early adaptation phase | Struggles with disease acceptance and coping | Learning about what matters now – progressive learning | Q9 | I tend to look at if there is someone like, the Parkinson's Society in the UK. Obviously I tend to look at English language sources, but official organizations such as that, I obviously have confidence in, and they sometimes point to things like support groups and blogs. I've certainly followed those. Not necessarily for Parkinson's, because at the moment the Parkinson's is not impacting my life. Uh, it is..... but it isn't.... It's not the major source of issues at the moment, but it's good to have things like blogs or support groups, communities, chat groups - people who are prepared to share their experiences. |
| PwPD5 | PwPD in early adaptation phase | Struggles with disease acceptance and coping | Learning from authentic peer experience | Q10 | People share their experiences, their frustrations, um, with how long it takes to recover [from cancer surgery as example]. Because, you know, you're told, right? "Have the operation." That's it... But it isn't... That's only the start of things. Um, and knowing that other people are going through some of the things that you're going through and how they manage them - I think is important. The more that you find out that people have got the same problem and the same issues and slightly different ways of handling it. You get more confidence in the authenticity of the site and the authenticity of the information that's being given. |
| PwPD8 | PwPD in early adaptation phase | Struggles with disease acceptance and coping | Preference for professional-lead support for coping and self-management (hotline service) | Q11 | Personally, I would go look for something to read, but that is probably just something I'm used to from my earlier life. Others might especially younger people might prefer audiovisual information. But actually, more useful would be some person to talk to some healthcare professional and in some way, it must not necessarily be a doctor. Parkinson’s nurse might be just as well. Building up online service points which you can contact and which are available 24/7 okay. Even 14 years ago it was in existence already and that was quite helpful. To have someone to talk to, and he would take away some of the fears and provide some explanations, uh, that would soothe the mind. |
| PwPD11 | PwPD in early adaptation phase | Struggles with disease acceptance and coping | Difficult to integrate fragmented self-management advice | Q12 | So I'm trying—you can exercise and combine it with a diet a little. And I'm trying to find all the information. I'm trying to take that [information] and put it all together. And that's what's missing a bit. I mean, you can do this, you can do that, you can do the other things, but now you have to figure out when to do what. (Translated from French) |

| | | | | | |
|---|---|---|---|---|---|
| PwPD11 | PwPD in early adaptation phase | Struggles with disease acceptance and coping | Achieving disease control and self-efficacy by gaining disease knowledge | Q13 | I think information is very important. People aren’t informed enough because, for most people, Parkinson’s is something where you shake, you get dementia, and you have five years left to live. I always get the impression that people just say, “Oh, right, so you can’t do anything anymore.” But why can’t I do anything anymore? I think there’s also a lot of fear out there because there isn’t enough information. Now, I didn’t know anything at all when I first got here, just the few things that everyone knew. But it’s not just the shaking—it’s also the pain, the back pain, and it involves a little bit of everything. It really is a lack of information. I think people don’t want to learn more because it takes time. (Translated from French) |
| PwPD12 | PwPD in early adaptation phase | Struggles with disease acceptance and coping | Difficulty in navigating PD journey after receiving a diagnosis | Q14 | Doctors sometimes lack a bit of psychological insight when it comes to understanding the disease. They don’t know—they don’t know what to do. Maybe they’re missing that kind of training. Back then, he gave me a brochure featuring older people asking questions like, “Where should I go? Where should I…?” But I was in my 30’s, I had two young children—this information didn’t apply to me, and I didn’t understand it. (Translated from French) |
| PwPD3 | PwPD in early adaptation phase | Struggles with disease acceptance and coping | Fear of disease progression and wish to dissociate for the disease | Q15 | One thing I can't do is I can't watch Michael J. Fox film, and my husband wanted me to watch it with him. And I said, okay, but five minutes in, I said, no, I don't want to see… See how it happens... Me when it happens, I don't want to know. |
| PwPD8 | PwPD in early adaptation phase | Struggles with disease acceptance and coping | Difficulty in handling diagnosis announcement and missing for psychological support | Q16 | The first source of information should be the doctor, of course, because that is the person you deal with when you are first diagnosed. And then he is the first one to provide you with information and to sort of care for you psychologically. To deal with it because that is emotionally, the hardest phase, the first time after the diagnosis. When you have definitely the diagnosis, you know now what's going on with you, but you have usually no clue what Parkinson's effectively means. And that is the time where patients need the most care, um, which in my case didn't work so well back in the day. Because the doctor who finally gave me the diagnosis, uh, sort of well, just gave it and said ”everything else your neurologist will tell you goodbye.” And then I was left alone for a couple of days, where I had no information, no one to talk to, no one… |
| PwPD10 | PwPD in early adaptation phase | Struggles with disease acceptance and coping | Uncertainty by choice, wish to dissociate with the disease | Q17 | From a scientific standpoint—I don't have the basic training or vocabulary to fully grasp [scientific] things, so I try to limit my focus to my own needs. I try not to dwell too much on the illness. (Translated from French) |

| | | | | | |
|---|---|---|---|---|---|
| PwPD11 | PwPD in early adaptation phase | Struggles with disease acceptance and coping | Dissociating from Parkinson’s disease and wish to maintain normality | Q18 | So I decided to read a lot and think deeply about it, and I came to the conclusion that this was the best solution. I’m doing well with Mr. Parkinson. I always call him Mr. Parkinson and I love him, but I always try to set him aside. I try not to worry about him too much, but I still worry about him a lot, trying to find ways to extend my life without too many symptoms. (Translated from French) |
| PwPD11 | PwPD in early adaptation phase | Struggles with disease acceptance and coping | Wish to maintain independence and fight against the PD | Q19 | My girlfriend [a peer with Parkinson’s] doesn’t want to go for walks because she’s afraid the neighbors will see her when she sometimes has trouble walking. And I don’t want that to happen. I don’t want to die—either from the disease or because of it—or end up isolated because of it. The less she [peer] moves, the faster the disease progresses. And I think she has too many negative thoughts. She’s always thinking, “I can’t do that anymore.” But I always try to think, “I’m still going to do this, and that, and that, and that, and that.” (Translated from French) |
| PwPD11 | PwPD in early adaptation phase | Struggles with disease acceptance and coping | Struggling to accept PD diagnosis | Q20 | Interviewer : You're very motivated—that's great, it's the first step.<br>Participant: It wasn't like that at first. At first, it was really depressing because it wasn't something I had planned for in my life—not at that stage.(Translated from French) |
| PwPD11 | PwPD in early adaptation phase | Struggles with disease acceptance and coping | Wish to dissociate from disease and maintain own identity – coping mechanism | Q21 | I always say I put him [Parkinson’s] aside, I put him in the closet, or I don’t let him inside me—it’s me and Mr. Parkinson; it’s not Mr. Parkinson who’s inside me, but he’s right there beside me. If I let him in, then that’s not good. I always try to keep him and me clearly separate, and he’s just there. Yeah, but if I try to let him get to me or if I let him take hold of me, that’s not good. And if I keep him out and work things out with him so he’ll leave me alone for a bit, then that’s better for me mentally. (Translated from French) |
| PwPD12 | PwPD in early adaptation phase | Struggles with disease acceptance and coping | Challenging road in receiving PD diagnosis | Q22 | Interviewer: And when the illness first started, what was it like for you?<br>Participant: That was when they finally put a name to the problem I was having. Otherwise, my doctor kind of thought I was having an imaginary illness. I didn't understand. For years, I complained to my doctor, who never listened to me. (Translated from French) |
| PwPD13 | PwPD in early adaptation phase | Struggles with disease acceptance and coping | Struggling with disease acceptance | Q23 | Because of the pain, I went from the orthopedist— who at some point ran out of ideas— to the neurologist, and that’s when the Parkinson’s diagnosis came. At first I didn’t want to accept it at all, because the diagnosis at that point was still on rather shaky grounds. That was really hard for me. (Translated from German) |
| PwPD2 | PwPD in early adaptation phase | Struggles with disease acceptance and coping | The importance of learning about PD in the earlier phases | Q24 | You have to learn about your disease, maybe in later periods of your life with Parkinson's disease is not as paramount as in the beginning. But if there's something new coming up on medication or therapies or things like that, it would be nice to get information. But this is not the same situation as in the beginning. You have to learn a lot about Parkinson's, about symptoms, medications and so on and so on to get an idea how to talk to your doctors. What |

| | | | | | |
|---|---|---|---|---|---|
| | | | | | does their efforts mean to you if you get some medications like L-dopa, why is it helpful? So learning about Parkinson's in every aspect is very important in the beginning. |
| PwPD5 | PwPD in early adaptation phase | Struggles with disease acceptance and coping | Caregiver is part of patient self-management | Q25 | I'm not afraid to look at other people [with PD], and I think it's better to be prepared and to understand. And it's the same with my cancer. We've looked at them together [with wife]. Um, because obviously it's not just me that's involved, it's my wife who's going to be involved as well. |
| PwPD9 | PwPD in early adaptation phase | Struggles with disease acceptance and coping | Acceptance of PD diagnosis, willingness to disclose it and learn from peers | Q26 | I don't—I don't hide it [PD diagnosis] because I have it. First of all, the people around me need to understand that I have a disease, even if it's not obvious. To explain certain things that might happen to me. And second, I've learned a lot—a whole lot—from other patients. Okay. Oh, yes! At La Tulipe [patient association], I really learned more than I did from books. (Translated from French) |
| PwPD10 | PwPD in early adaptation phase | Struggles with disease acceptance and coping | Overcoming disease acceptance | Q27 | I’m not suffering too much from it [Parkinson] right now, but I know full well that the neurons down there [in the brain] are saying ”goodbye”. And just like a car’s gas tank, one day it will run dry, and then we’ll move on to the next stage. I know it’s going to happen, but I’ve accepted it. (Translated from French) |
| PwPD11 | PwPD in early adaptation phase | Struggles with disease acceptance and coping | Added value from disease knowledge for coping | Q28 | At first, [Parkinson's] was a bit difficult; it was hard to believe, but then I started reading a lot and learning more, and…(Translated from French) |
| PwPD11 | PwPD in early adaptation phase | Struggles with disease acceptance and coping | Accepting diagnosis and learning to cope with it | Q29 | There are videos on YouTube—like the one by Frank Elsner, who made a really good video about Parkinson's disease—and you always see that it comes down to the same thing: you shouldn't stay still, and you should always try to fight against Mr. Parkinson. So now I try to go for a walk almost every day. (Translated from French) |
| PwPD11 | PwPD in early adaptation phase | Struggles with disease acceptance and coping | Taking action to slow down disease progression | Q30 | I think for those people whose disease progresses more quickly, they don’t put enough of a fight to try to combat Parkinson’s perhaps. Yes, and whatever we can do now to find a comprehensive approach —whatever we can do to perhaps slow down the disease—we have to do it. I get the impression that there might be a lot we can do to slow it down, things we can do on our own. (Translated from French) |
| PwPD11 | PwPD in early adaptation phase | Struggles with disease acceptance and coping | Finding ways how to adapt life to PD | Q31 | There are also times that are really, really hard—like when I’m cooking something and it doesn’t turn out the way I want, so there are things all over the floor. It’s really frustrating. Or if I want to work in my garden but I’m too tired, it just doesn’t work out, so that’s really frustrating, too. I can’t ride a motorcycle anymore—it’s really frustrating. But my husband rides a motorcycle, so I hop on behind him, and that works. We just have to find a different time—meaning, if I see that it’s not working on a certain day, we don’t do it. But if I say, “I |

| | | | | | |
|---|---|---|---|---|---|
| | | | | | never want to do that again—it’s not working either,” we try to figure something else out. (Translated from French) |
| PwPD11 | PwPD in early adaptation phase | Struggles with disease acceptance and coping | Overcoming PD acceptance and taking active role in own care | Q32 | I think there are people who say, “Now that I have this, I can just live with it, and the doctor will tell me what to do.” And that’s not true. Doctors tell you what needs to be done, but they’re not the ones who know how. I’m the one who knows how I feel every day. It’s been two years now since [I was diagnosed with PD]… well, in the first six months I didn’t do much, but I learned to cope. I told myself, “I can’t go on like this because it’s not good—it’s not good for my family, it’s not good for my friends, and I shouldn’t isolate myself.” (Translated from French) |
| PwPD11 | PwPD in early adaptation phase | Struggles with disease acceptance and coping | Positive connotation motivates self-management | Q33 | The exercises [in the app] are really interesting. The exercises are great because they cover a little bit of everything. I think it’s a good idea because you always have to ask yourself, “What else can I do?” You can do exercises while sitting, you can do them outside, you can do them at a gym, you can do them in a group—but it always has to be positive. And sometimes it’s really hard to get motivated to do something, especially if you’re not feeling your best or if you didn’t sleep well. (Translated from French) |
| PwPD5 | PwPD in early adaptation phase | Struggles with disease acceptance and coping | Learning from peer experience | Q34 | For me, um. I think being pointed in the right direction. I don't believe. (..) A doctor, each patient is different, therefore he [doctor] can't. It's very difficult to provide a universal solution [to educate patients]. Um, so I believe that pointing you into the in the direction of tools, sites, chat groups, support groups where people can discuss, you can identify with people. Some people have got problems that you don't have, but they're still part of the same community. Uh, but you can identify and recognize issues that they have that you recognize in yourself. And then you can see how, where they've shared information about how to cope with that. Um, any tips that they've got. |
| PwPD10 | PwPD in early adaptation phase | Struggles with disease acceptance and coping | Prefer to learn from for peers as opposed to healthcare professionals | Q35 | It’s people [with Parkinson’s] who offer a very realistic perspective on the condition, because when a doctor talks about it, they do so as a professional—in the sense of giving advice and avoiding certain topics. Whereas the person who is sick—the patient—has much greater freedom to speak their mind. (Translated from French) |
| PwPD11 | PwPD in early adaptation phase | Struggles with disease acceptance and coping | Prefer to learn from for peers as opposed to healthcare professionals | Q36 | If there’s something you don’t understand, before asking a professional, you might be able to find the answer in forums instead. Sometimes, when you’re looking for something, if there’s a forum where you can post a question, people will respond. It’s kind of like, for example, if I have friends on Facebook and I have a question or ask, “Does anyone know about this or how to do it?” There’s always someone who responds. (Translated from French) |

| | | | | | |
|---|---|---|---|---|---|
| PwPD5 | PwPD in early adaptation phase | Selective self-monitoring for reassurance and lifestyle continuity | Low perceived PD impact and competing life priorities | Q37 | In the beginning I wanted to just see what was available, should I need it for Parkinson’s. (..) And so far, apart from taking up the physiotherapy, I haven't felt that I needed anything else. And because I have other problems. Orthopedic problems, um, I haven't really got into the idea of doing yoga or anything like that for Parkinson. |
| PwPD13 | PwPD in early adaptation phase | Selective self-monitoring for reassurance and lifestyle continuity | Struggling to accept disease deterioration | Q38 | Let me put it this way: when I received the diagnosis, I was actually still physically quite fit. And I think I still am. Above the age average, I’d say. So that means, for example, that I’m relatively mobile in the sense of flexible, stretchable, and for a long time I couldn’t imagine that I might ever get something like rigidity. (Translated from German) |
| PwPD13 | PwPD in early adaptation phase | Selective self-monitoring for reassurance and lifestyle continuity | Mismatch between self-reporting (self-explanatory) and feedback interpretation (cognitively demanding) | Q39 | So when I look at this app [patient eDiary], then my personal view is that very simple things are placed next to relatively complex ones that already require a certain interpretative competence. And I do not know whether these interpretative efforts that are demanded of you are so goal-oriented? I don’t know. To choose between different smileys to express one’s mood, that is the simplest thing in the world. And then one has to look at such graphics and understand them. That is quite a discrepancy. (Translated from German) |
| PwPD3 | PwPD in early adaptation phase | Selective self-monitoring for reassurance and lifestyle continuity | Self-monitoring physical activity | Q40 | I use my watch [smartwatch] for making sure I've done all my steps for every day. I have to go out walking every day, and I do the gym four times a week. So I monitor my exercise on the physical activity. They have a graphs like, you know, when I use the elliptical machine in the gym or whatever, how I progressed. |
| PwPD3 | PwPD in early adaptation phase | Selective self-monitoring for reassurance and lifestyle continuity | Self-monitoring feedback motivates to stay active | Q41 | I can see if on a day where I go to the gym and I'm tired and my effort levels haven't been as good that day, and then I look back and say ”oh, but for the past week they haven't been good”. And then suddenly, like, you know, I have more energy and I can see that I have worked harder with each exercise, and I also have the app for the, for the gym so that I can see, um, how much they [trainers] give you points on all the exercises [evaluate performance] and what points I've got each day. |
| PwPD6 | PwPD in early adaptation phase | Selective self-monitoring for reassurance and lifestyle continuity | Exploring personal health information | Q42 | The trainer asked me to wear it [heart rate wearable monitor] for the heart rate. He likes to keep an eye on the heart rate throughout the exercises, but the rest of graphs [in the app] is just for my amusement really. |
| PwPD11 | PwPD in early adaptation phase | Selective self-monitoring for reassurance and | Self-monitoring physical activity – seen as personal | Q43 | Interviewer : So, you mentioned the smartwatch. What are you monitoring with it?<br>Participant**:** Yes, it’s physical activity. I don’t always track it. If I’m on vacation, I always turn it on to see how much I’m moving—that’s it. I have the app connected with it. That’s really great. It’s actually really great, but it’s always a bit of a challenge. If I’m on vacation, I |

| | | | | | |
|---|---|---|---|---|---|
| | | lifestyle continuity | challenge to improve own performance | | check how many kilometers I’ve covered. And then I always try to do a little more. Sometimes, if I don’t move around much, it doesn’t show up on the app. So I’m not satisfied. (Translated from French) |
| PwPD11 | PwPD in early adaptation phase | Selective self-monitoring for reassurance and lifestyle continuity | Physical activity app allows to plan walking /cycling routes and foresee the challenges, in line with personal limitations | Q44 | I also have an app like Komoot [physical activity app]. If I’m somewhere, I check to see what I can do there—it’s an app that helps me a lot. For example, I’m here right now. And I want to see where I can go for a walk. So it shows me all the walking routes. And that’s great because then I can record my route. And then I can see what I did, which is really great. Let’s say I’m here in the Black Forest, and I’m looking for a hike. Then I can check the difficulty level here—for example, “It’s easy, it takes 2 hours, it’s seven kilometers”—and then there are photos so I can see if it goes uphill or downhill. So, there’s just 770 meters of elevation gain. There you go. And here, there’s already a little more. I think it’s great because I can record the route, and then we can see what we’ve done. (Translated from French) |
| PwPD5 | PwPD in early adaptation phase | Selective self-monitoring for reassurance and lifestyle continuity | Self-monitoring blood pressure and sharing reports with care team | Q45 | I do take my own blood pressure, um. It's one [blood pressure machine] that has a memory. And I upload the information to the central website. The website of the people who supply the blood pressure monitor or who manufacture it also have an application to a website, and you can look it up and you can see what your averages are, what. And print it out. And what I tend to do is with that because blood pressure was a problem. It isn't any longer. I've, it's but um, I would print out all the blood pressure readings that I'd taken since the last time I'd seen the doctor and give them to him. |
| PwPD3 | PwPD in early adaptation phase | Selective self-monitoring for reassurance and lifestyle continuity | Self-monitoring becoming part of daily routines | Q46 | I think, uh, because it's my health. I would make the time [for self-monitoring]. I think it would be, you know, it's like I make time to do Duolingo every day to improve my German. It's something that should just be slotted into a time, like I put it into my phone that I'd have to answer questions. |
| PwPD5 | PwPD in early adaptation phase | Selective self-monitoring for reassurance and lifestyle continuity | Identifying new patterns in health changes | Q47 | I think that's useful [eDiary feedback reports], but only if you're the one who's done all the other tests, because then it will show there wouldn't be so much variance [fluctuations]. Hopefully I wouldn't see so much variance. You'd obviously be looking to have something moving, either going down towards excellent or good or going up. And if it's showing an upward trend, then think "look - what is the cause of that?" or "what's the factor that's actually changed?" |
| PwPD11 | PwPD in early adaptation phase | Selective self-monitoring for reassurance and lifestyle continuity | Self- monitoring nutrition to understand effects on symptom changes | Q48 | I've read a lot about nutrition. And I'm starting to keep track—writing down what I eat. If I notice that certain foods are better or worse for my body, I realize that there are some things that are good for me and others that aren't. I do this right next to my computer. I always have some paper around and I write things down. I keep all my notes on paper. (Translated from French) |

| | | | | | |
|---|---|---|---|---|---|
| PwPD11 | PwPD in early adaptation phase | Selective self-monitoring for reassurance and lifestyle continuity | Self-experimentation with nutrition – part of self-management routines | Q49 | If I notice that some things [food] that aren't doing well with me, I try them again. If they really don't do well—and I can tell they're not—I set them aside because I don't know yet if it's just because I'm having a bad day. So I really try them several times to see if they actually help or not. And if I really see that I’m not feeling well, then I put it away. And then I try to find a solution [alternative]. I’m still working on it to find a solution [alternative]—to figure out how it [food] works with the body.(Translated from French) |
| PwPD11 | PwPD in early adaptation phase | Selective self-monitoring for reassurance and lifestyle continuity | Identifying patterns in self-monitored data – relation between the symptoms and aggravating factors | Q50 | Just like at the hospital, they always ask if we’re in pain on a scale of 0 to 10. We’re always in a little pain, or sometimes there might be a few days when it’s worse, and then it gets better. But was it worse because I might have eaten the wrong thing, or was I more stressed at home? I think it’s very, very important to identify a connection between the symptoms, how they fluctuate, or how they progress. It’s not just that the symptoms can be more or less severe. It’s also about whether we’re doing something or moving around a lot, whether we’re eating less—much less—and whether we’re happy or sad. I think all of that is connected.<br><br>So now that I’m less stressed—and, for example, if I’m on vacation—it’s always a little better because I’m far away from the daily stress I might experience here at work and I’m resting. It’s very important to find a way to illustrate all of this. Let’s say we take, say, ten sheets of paper listing the symptoms and stack them all on top of each other. If there’s a certain pattern—a moment that wasn’t part of my plan for the day, that caused me stress—and then I noticed that my symptoms were getting worse. In other words, need to figure things out. For people with Parkinson’s – so that they’re aware of certain things that this isn’t good for the disease. (Translated from French) |
| PwPD11 | PwPD in early adaptation phase | Selective self-monitoring for reassurance and lifestyle continuity | Self-monitoring nutrition – basis for self-experimentation | Q51 | For example, I think about food. So I always try to eat vegetables. There are starchy foods, and there are dairy products. So I always try to group them together and figure out which combinations work well and which don’t. And for example, in the morning, I don’t eat dairy products, or if I do have something, I have oatmeal that I make with oat milk. It’s much easier to digest than if I were to use regular milk. I’ve noticed this before because it’s not good for me. And if it’s not good for me, I stop. (Translated from French) |
| PwPD11 | PwPD in early adaptation phase | Selective self-monitoring for reassurance and lifestyle continuity | Unacknowledged patient effort for self-monitoring | Q52 | The neurologist isn't going to look at those reports. They might glance at a quarterly or semiannual report once in a while, but I don't think any doctor is going to look at people's daily reports. But I think it’s a challenge for patients—for themselves—to see that. It’s a bit like in school—if you do well, you get a smiley face or a good grade. And then, if kids are really motivated, they try to get more smiley faces than the others. So I think it’s a source of motivation for people, too. (Translated from French) |

| | | | | | |
|---|---|---|---|---|---|
| PwPD11 | PwPD in early adaptation phase | Selective self-monitoring for reassurance and lifestyle continuity | self-monitoring helps to understand own limitations | Q53 | Yesterday I was working in the garden, and even though my back was already hurting, I kept working. I know it's not a good idea, and that next time I need to listen to my body so I don't have a bad day the next day. But if I don't write it down, I won't remember it next time. (Translated from French) |
| PwPD3 | PwPD in early adaptation phase | Selective self-monitoring for reassurance and lifestyle continuity | Self-monitoring accounts for recall bias | Q54 | That's very good [to monitor symptoms] because only seeing the neurologist every six months - you forget. And you don't know when things change or she [doctor] say – ”well when did you have that?”. I don't know, like a few months ago. Like, you know, but if you can see it in the app yourself is probably better. |
| PwPD5 | PwPD in early adaptation phase | Selective self-monitoring for reassurance and lifestyle continuity | Monitoring only personally relevant symptoms | Q55 | A better option for me in the fact that you could ignore things that aren't an issue [skip personally non-relevant eDiary questions]. I can understand that if a clinician might want to have a complete set of answers. But if you're doing it on a daily monitoring basis, I think that... Which are more pertinent to your everyday situation. If, for example, balance or falling became more of an issue, then it would be something that you could add. But I don't fall over. So having to answer that every time up until it does become an issue, uh, it's "noise" basically. |
| PwPD6 | PwPD in early adaptation phase | Selective self-monitoring for reassurance and lifestyle continuity | Monitoring only personally relevant symptoms | Q56 | What I think would be nice if you could pause or stop some of the questions [in eDiary] that aren't relevant to you. Particularly for people who are still in work and busy or not yet so advanced. (..) If half of it's irrelevant to them, they won't do the other half. skip it or mark it "Don't show me this one again." Adapt it in that way so it becomes more personalized. |
| PwPD9 | PwPD in early adaptation phase | Selective self-monitoring for reassurance and lifestyle continuity | Video-based education for more in-depth understanding of PD | Q57 | Interviewer: Medical terms, such as dyskinesia or freezing. Do you understand these already?<br>Participant: Yes, but ultimately it would be good for all patients to, as I said, show what freezing is - for example, with a short video. And people who are anxious don’t need to watch it. So those who don’t want to know won’t watch it. But if someone wants to know - do I get shaky? Do I tremble? Do I have the typical tremor? - well, it’s better to have a link to a short video. (Translated from French) |
| PwPD11 | PwPD in early adaptation phase | Selective self-monitoring for reassurance and lifestyle continuity | Identifying patterns in self-monitored data – distinguishing disease progression from modifiable factors | Q58 | I think it’s very important to know whether the disease is progressing or whether it’s because, in daily life, I didn’t do what I could have done or what I should have done. It’s very, very, very important. It’s the same thing if I eat fast food every day and then I get diarrhea or constipation—or if, on the other hand, I’ve cooked my own meals, then I know why I’m feeling that way. Yeah, so now I don’t drink during the day—only in the evening—because I had, I don’t know what, and I have to wake up six times to go to the bathroom. I know it might be my lifestyle—that I haven’t been paying attention to how to do things. And I find that, for me personally, personally very, very, very important. (Translated from French) |

| | | | | | |
|---|---|---|---|---|---|
| PwPD13 | PwPD in early adaptation phase | Selective self-monitoring for reassurance and lifestyle continuity | Understanding Parkinson-related impairments | Q59 | I also once created a tracking form for myself [self-generated diary form]. But it was far too time-consuming to maintain in the long term. Other Diary forms I’ve seen are too unspecific to be meaningful. One does it because one wants to understand something more precisely about oneself and the illness. I wanted to observe more closely whether the pain was really Parkinson-related. The form] made it clear that I sleep far too little and what physical activities I could manage. So, it fulfilled its purpose. (Translated from German) |
| PwPD13 | PwPD in early adaptation phase | Selective self-monitoring for reassurance and lifestyle continuity | Monitoring only personally relevant symptoms to account for PD heterogeneity | Q60 | Interviewer: And regarding tracking daily symptoms? What do you think about it?<br>Participant: Maybe such an app could provide suggestions. But it would absolutely have to be possible to individualize it. If there were a few basic categories and differentiation options. Because it depends entirely on how the person is doing at the time they start recording, and what they want to find out about the course of the illness. That varies. For example, pain in early stages like I have is relatively unusual. So it would not make sense to devote as much space to it in an app as I did in my own table. For others, tremor is more central, and one could imagine subcategories to describe its development more precisely. (Translated from German) |
| PwPD13 | PwPD in early adaptation phase | Selective self-monitoring for reassurance and lifestyle continuity | Monitoring only personally relevant symptoms to account for PD heterogeneity | Q61 | Interviewer: For example, walking is rated on a scale from freely mobile to completely unable to move in this Diary app<br>Participant: That’s useful for those who have walking problems. But not all Parkinson’s patients have that at the beginning. It would have to be customizable. Otherwise, it becomes annoying to be asked daily about symptoms one does not have. Freezing, for example, usually occurs later in the illness. Asking daily about it would be unnecessary at early stages. The same applies to hallucinations or constipation - it depends on the stage and individual situation. (Translated from German) |
| PwPD13 | PwPD in early adaptation phase | Selective self-monitoring for reassurance and lifestyle continuity | Non-engagement with technology as an active choice due to efficient care received already | Q62 | We talked about gait sensors in the self-help group. I think it’s a good idea. But I haven’t tried it myself, because I have a very good physiotherapist who gives me more differentiated feedback than a device attached to my shoes could. (Translated from German) |
| PwPD10 | PwPD in early adaptation phase | Selective self-monitoring for reassurance and lifestyle continuity | Confidence in awareness - support devices not needed | Q63 | I'm not interested in this [track my symptoms] thing. It might interest researchers, but I know my own symptoms—I know them well, and I'm trying to live with them. (Translated from French) |

| | | | | | |
|---|---|---|---|---|---|
| PwPD10 | PwPD in early adaptation phase | Selective self-monitoring for reassurance and lifestyle continuity | Self-monitoring is unnecessary | Q64 | So what’s the point of [eDiary]? Is it for a doctor to make a prognosis, or is it for the patient? It’s kind of like those traffic apps [navigation apps] that tell you there’s a 30-minute traffic jam at a certain spot, and if you’re already there, well, that’s no use to you. You’ve known for a long time that traffic is at a standstill at that spot. So it’s pointless now. (Translated from French) |
| PwPD10 | PwPD in early adaptation phase | Selective self-monitoring for reassurance and lifestyle continuity | No personal self-monitoring value seen, wish to dissociate from disease | Q65 | As an individual patient, I don't really see what I get out of it [eDiary], other than creating additional anxiety. If I had to use it on a daily basis outside of a research setting like this one, my wife would say to me, “Why are you looking at all this? Why don't you... just live your life and not get so caught up in it? Don't become obsessed with the disease!”. (Translated from French) |
| PwPD10 | PwPD in early adaptation phase | Selective self-monitoring for reassurance and lifestyle continuity | Personal motivation is needed to engage with technology without imposing it | Q66 | I think this is something [technology] that you can't force on people. Some people will be interested and will say so on their own, as long as they know that it exists. But. (..) Trying to dictate it or force it on people is bound to fail. If you just compare it to withdrawing money from an ATM, 10 percent of people will never want to do it. As the saying goes, “You can lead a horse to water, but you can’t make it drink”. (Translated from French) |
| PwPD3 | PwPD in early adaptation phase | Cautious self-awareness acceptance | Wish to maintain normality | Q67 | Every time I feel something [new symptoms], I think, oh, God, this is getting worse. Like, and this is going to take over, like, and anywhere I go or do something, I say, I hope I can do that this time next year. I hope I'll still be the same. |
| PwPD11 | PwPD in early adaptation phase | Cautious self-awareness acceptance | Adapting routines to PD | Q68 | If something isn't going as fast as usual, then I just take it slower. Or if I see that things aren't going well today, then I'll do it tomorrow. But I still want to travel a lot. (Translated from French) |
| PwPD11 | PwPD in early adaptation phase | Cautious self-awareness acceptance | Stigma – disclosing diagnosis to people and wish to maintain normality | Q69 | When I tell someone I have an illness, sometimes I feel like people start to see me differently—they don’t see me; instead, they see the illness, the illness. And you have to be careful. I always want everyone to see me for who I am, not the illness. So the illness—I don’t talk about it; I set it aside. (Translated from French) |
| PwPD11 | PwPD in early adaptation phase | Cautious self-awareness acceptance | Fighting against PD and wish to maintain independence | Q70 | You have to find ways [to adapt your life to PD]. If you haven’t found it yet, then you have to find them. You have to be more flexible in life—in other words, you shouldn’t tell yourself, “I have to do this today, and I have to do that today”. Instead, I sometimes say, “I can still do that, but I don’t know when exactly.” And I always try to focus on the positive, not the negative. Because if I say, “I used to be able to do this, but now I can’t anymore” that’s very negative. If I say, “I can still do it, but I don’t know when,” that’s much more positive—it’s still a possibility. (Translated from French) |

| | | | | | |
|---|---|---|---|---|---|
| PwPD11 | PwPD in early adaptation phase | Cautious self-awareness acceptance | Wish to postpone disease progression | Q71 | If you stay enclosed within four walls, it doesn’t work. Eventually, other illnesses may develop—symptoms or conditions that aren’t necessarily preventable, even if you have Parkinson’s. By staying active and being mindful of what you do. I’ve read a lot about this, and many people with Parkinson’s do go on to develop dementia. But it’s not everyone. Maybe we can also work to prevent memory loss. And that’s another reason why I think we should always keep learning something new.(Translated from French) |
| PwPD3 | PwPD in early adaptation phase | Cautious self-awareness acceptance | Wish for portioned learning – what matters now | Q72 | I don't understand, like exactly what it's doing in the brain. Like, you know, initially like it's "god, like it's eating up the dopamine for me. Like what? Where am I going to be? What's going to happen to me?" And yeah, I suppose I'm not medical enough to umm. And I like my neurologist. People say to me she's not very forthcoming with information, but I kind of like doctors - that tell you what you need to know now. Rather than give you a load of information and you can't remember anything like, you know. |
| PwPD5 | PwPD in early adaptation phase | Cautious self-awareness acceptance | Progressive learning - what matter now | Q73 | The information we were getting from the doctors was very concise, and I decided that I was doing more harm than good looking for more. |
| PwPD10 | PwPD in early adaptation phase | Cautious self-awareness acceptance | Progressive learning - what matter now | Q74 | Interviewer: Dyskinesias, on-off episodes, freezing—things like that. Is that something you understand?<br>Participant: No, I haven't experienced that yet. I know it's coming, but I haven't experienced it yet. (..) Lived through it, experienced it myself. So for now, it's more about general learning—to see where I stand at this stage. (Translated from French) |
| PwPD3 | PwPD in early adaptation phase | Cautious self-awareness acceptance | Wish to dissociate from the disease | Q75 | I'm not there yet. Like, you know, to see other people like me [with PD], everybody tells me ”you're young to have Parkinson's”, and I don't want to go and see people that are maybe a lot further on [advanced] than me. And I don't want to see that… what's ahead of me… |
| PwPD3 | PwPD in early adaptation phase | Cautious self-awareness acceptance | Unable to find personally relevant information | Q76 | That is a big problem. I don't know whether it [information] is for me. Like, because again, you're reading, very few of them [patients] are 50-52. They're a lot older, and you think, yeah, maybe that's further down the line or. Yeah, that I don't know… |
| PwPD6 | PwPD in early adaptation phase | Cautious self-awareness acceptance | Unable to find personally relevant information | Q77 | Interviewer: Do you in general try to look, look around, or try to access information about Parkinson's?<br>Participant: I read the fliers that the study send [Parkinson Research Clinic]. Um. (..) I did look it up a couple of times on Google and decided that was a bad idea. Uh, it's the worst-case scenario all the time. |

| | | | | | |
|---|---|---|---|---|---|
| PwPD3 | PwPD in early adaptation phase | Cautious self-awareness acceptance | Uncertainty by choice – focusing on what matters now | Q78 | It's such a varied disease. It would be difficult to make it [education] right for everybody. Uh, I wouldn't want it to get too technical [scientific] about the serious aspects of the disease. Uh, sometimes it's better not to know too much. If enough people tell you something's going to happen, it probably will. I think if you expect something to come. You almost will it to happen. |
| PwPD10 | PwPD in early adaptation phase | Cautious self-awareness acceptance | Information trustworthiness comes from the credibility of the source | Q79 | I found the brochures that the Parkinson's Institute [patient association] sent me to be very helpful. That’s because they’re especially helpful for establishing greater credibility than what you find online. Because online, you see conflicting information, and it’s hard to tell which source is right or which one is exaggerating or what. And for that reason, I found the brochures sent to me by the institute here to be very helpful. (Translated from French) |
| PwPD10 | PwPD in early adaptation phase | Cautious self-awareness acceptance | No personal interest for self-monitoring – aware of own health status already | Q80 | For me, it's pointless [to monitor symptoms] because I know whether I'm in a good mood or a bad mood. For doctors—it might be useful, but I don't really see it [the benefit]. (Translated from French) |
| PwPD1 | PwPD in self-management mastery phase | Growing disease burden and need of continuous adaptation | Self-awareness through self-monitoring | Q81 | I think the doctor should explain [about PD symptoms]. There is something stupid. Now I'm realising that opening my door every day with a key - sometimes it's an issue, or to dress myself - it's not an issue. But I know from the questionnaire [from filling symptom questionnaires] that the next step will be this - I will have difficulties to dress myself, to install my shoes for example in the future, or to drive, probably because I feel uncomfortable. |
| PwPD2 | PwPD in self-management mastery phase | Growing disease burden and need of continuous adaptation | Self-management as a way to fight against disease progression | Q82 | The methods, how you do your processing of your environment, the processing how to talk to the health system and all that stuff - this is self-management, from my point of view into a situation, uh, to help yourself to improve quality of life. This is all you can do. It's the only chance we have. There is no way back to cure Parkinson's. You will always be in the situation to have Parkinson's. And the symptoms always deteriorate. But you have a chance to prolong the time where you can do stuff and still enjoy your life. |
| PwPD12 | PwPD in self-management mastery phase | Growing disease burden and need of continuous adaptation | Importance of disclosing PD diagnosis to surrounding people | Q83 | It’s also important to talk about it openly with the people around me. It’s kind of an “invisible illness,” as we call it here. And you just can’t. I have to explain it so that people actually understand. (Translated from French) |
| PwPD12 | PwPD in self-management mastery phase | Growing disease burden and need of continuous adaptation | Overcoming disease acceptance and | Q84 | Just as everyone is different, so is every case of Parkinson’s. I’ve learned to tell myself, “That’s it—I need to stop worrying so much and just be myself. I could die tomorrow from something else, so I want to make the most of today”. (Translated from French) |

| | | | | | |
|---|---|---|---|---|---|
| | | | learning to cope with it | | |
| PwPD1 | PwPD in self-management mastery phase | Growing disease burden and need of continuous adaptation | Finding ways to cope and preparing for the future | Q85 | I saw her [mother with advanced PD] last week for example. Now she she cannot eat alone, so it's a [bad] situation… In the past she was still able to do something. So I know I will arrive at this stage also later on. So I'm preparing myself. Let's say I'm not pessimistic, but I'm preparing myself. |
| PwPD2 | PwPD in self-management mastery phase | Growing disease burden and need of continuous adaptation | PD interference with daily life and competing life priorities | Q86 | The main problem is, you know, you should move a lot if you are struck [diagnosed] with Parkinson's. And this is a challenge to coordinate on a daily basis. My work and my the time which I need for myself and in particular moving, moving, moving is not so easy if you are, uh, in so many projects and everybody is calling lots of emails coming in and so just the organizational part is one of the most difficult ones to have enough time for me. |
| PwPD8 | PwPD in self-management mastery phase | Growing disease burden and need of continuous adaptation | Adapting life to Parkinson’s | Q87 | The diagnosis was in 2010 of Parkinson's disease. I stopped working on a professional level around 2018. I finally decided that it doesn't make sense anymore. And willingly or not, the disease is the main challenge in my life to get along with now. |
| PwPD6 | PwPD in self-management mastery phase | Growing disease burden and need of continuous adaptation | Willingness to include technology in daily routines | Q88 | I'm thinking - I'm retired. I don't have a lot of other things to do that I have to do now. I can arrange my day more or less how I like. There are things that I need to do during that day, but I'm my own boss in terms of when I do them. People who have a more structured life - are still working, for instance. Might find it difficult to fit it [apps] in. |
| PwPD8 | PwPD in self-management mastery phase | Growing disease burden and need of continuous adaptation | Learning about PD becomes part of the routine | Q89 | If you don't know a word, you can look it up. You can look everything up. And then after a while you know it. You then you are sort of into that "Parkinson bubble" and you know the words, and it isn't not that difficult anymore. But you have to do it. Yes of course. Any field which you are new to. If you're choosing a new hobby, you will find a new terminology there as well. And you have to adapt to it. And yes, Parkinson is my hobby, so to say. |
| PwPD7 | PwPD in self-management mastery phase | Growing disease burden and need of continuous adaptation | Struggling with disease acceptance, wish to maintain normality | Q90 | Uh, in 2017 my diagnosis was confirmed. I tried to continue my life as it was. Uh, obviously, the deeper you get into that, the symptoms of the disease, the more medication I'm taking, the more, more symptomatic problems I've got. So it's frustrating for both me and my wife. Um. (..) Things like intimacy, life and that kind of thing obviously are affected as well. My biggest problem at the moment is my gait. I don't walk well unless I really concentrate. Um, and I shuffle. Uh, which is annoying both to me and my wife. Apart from that. I try to accept it and find ways to lead a normal life as possible. |

| | | | | | |
|---|---|---|---|---|---|
| PwPD8 | PwPD in self-management mastery phase | Growing disease burden and need of continuous adaptation | Struggling with disease burden on daily life | Q91 | The difficulty are the fluctuations of the medication or when they are effective or not. It was pretty awful in the last years before the [medication] pump was installed. There was a phase of 2 or 3 years which were showing increasing unpredictability. Um, now it is a bit better under control. |
| PwPD8 | PwPD in self-management mastery phase | Growing disease burden and need of continuous adaptation | Disease burden manifests through loss of control due to unpredictable fluctuations - negative impact on social life | Q92 | Um, my main problem is actually the loss of control of function of the body, uh, and the loss of control of the planning , of my everyday life, which is a main really a big issue. The impact on the social life. You can't make appointments or it is hard to make appointments at some point because you can't reliably say, "I will be there and there at that time", because if Parkinson is acting up, it doesn't work. Um, and people might say they are tolerant, but they are tolerant one time, two times to three times. But after the third time they say, oh well, there's no point. And for me personally, it is not, not so nice either to always be late, to always have to excuse yourself. And that is really limiting. Um, a has a greater impact. I would even say more than, the physical. And you learn to get along with the, with the physical impact, more or less. But, uh, that [impact on social life] is something... Which is hard to handle. |
| PwPD1 | PwPD in self-management mastery phase | Growing disease burden and need of continuous adaptation | Clinical feedback is delayed | Q93 | It's really frustrating because I had some [clinical] tests, and I would like to know if my brains is attacked or not, and so on. So I had this MRI four months ago and I'm still waiting for the answer. So I asked my neurologist to provide me a feedback. Next time I see him. I will see him in two months time. But six months to have a result - It's a long time. |
| PwPD1 | PwPD in self-management mastery phase | Growing disease burden and need of continuous adaptation | Clinical feedback is missing | Q94 | I was very really frustrated. There were some tests [in the study] with memory, so I know that I'm not so good in memory and so on, but at the end I was thinking to myself, "am I good or bad?" And I still do not know. So you are doing your test and you have no feedback. |
| PwPD1 | PwPD in self-management mastery phase | Granular self-monitoring for managing increasing disease complexity | Building routine for self-monitoring | Q95 | The [self-monitoring] tests by themselves, it was taking 20 minutes per day. It was a test with the walking, talking, movement of fingers. It was very important for me. It was when I was starting my day. For me it was a very important in the morning to wake up and to do this test. Now [after study completion] I'm totally frustrated. |
| PwPD7 | PwPD in self-management mastery phase | Granular self-monitoring for managing increasing disease complexity | Self-monitoring becoming part of daily routines | Q96 | I think if I set myself a target to say, right, um. (..) "quarter an hour before lunch, or quarter an hour after lunch, uh, sit down, do my daily check-up [fill questionnaire]". I'm not going to forget, it would be actually good for me. |
| PwPD1 | PwPD in self-management mastery phase | Granular self-monitoring for managing increasing disease complexity | Clinical feedback is superficial | Q97 | I was little bit frustrated not being able to receive any information about the results [from participating in the sensor testing study]. It was very informal. So I was doing the test [in the study], you know, the test after the walk, sitting on the chair and so on. So when going back to the office, it was the most important moment for me. So during five seconds she [doctor] |

| | | | | | |
|---|---|---|---|---|---|
| | | | | | said, "you are doing better than last month or it's stable or worse". So I was expecting an answer, but. (..) That's all I get. Five seconds answer. |
| PwPD2 | PwPD in self-management mastery phase | Granular self-monitoring for managing increasing disease complexity | Self-monitoring does not capture granular experience | Q98 | It's a very restricted version of a diary [other eDiary app that participant tested]. I cannot introduce free text for example. You just have two boxes. You can take either one, ”yes” or ”no”. But checkboxes are of course, if you do it on a daily basis, it's a nasty work, right? Always do the same stuff. I did this with Portabiles app as well. I had to answer on a daily basis a lot of questions and always checkboxes and that's it. And I was really stuffed [annoyed] with this after three months. I didn't like it any more. How do I express my mood on the checkbox basis. It's better or worse than yesterday. You have more depressions or blah blah blah (..) The issue for me is, is this the right granularity to talk about your disease? |
| PwPD4 | PwPD in self-management mastery phase | Granular self-monitoring for managing increasing disease complexity | Unclear self-monitoring value | Q99 | What also interests me is keeping track of bathroom visits [stool]. Because I have trouble going to the bathroom. I wanted to create an Excel file, but then I thought—uhhhh, for whom? Who’s going to analyze this data? When would I look at it? How I did in the bathroom, but no one would be interested, so I didn’t do it. (Translated from French) |
| PwPD6 | PwPD in self-management mastery phase | Granular self-monitoring for managing increasing disease complexity | Treatment decisions require granular self-monitoring | Q100 | Tracking daily symptoms - I have a problem with anybody taking one particular instance as a symptom. I think it's more important to take a trend of what's going on. (..) Like with blood pressure. I remember going to the doctor once and he had an intern with him, and he told the intern to take my blood pressure, and he wanted to put me on all sorts of medication because my blood pressure was 140 something over. And doctor Mark was just laughing. Um, and I asked him, I said do you think 140 is high. He said no it's borderline exactly. I said well it's regularly 168 over something. In ten minutes later it'll be 120. How can you prescribe medication on one reading? |
| PwPD12 | PwPD in self-management mastery phase | Granular self-monitoring for managing increasing disease complexity | Self-monitoring is too time-consuming and irrelevant | Q101 | I track my sleep, for example, with my watch [smartwatch] . But I find that it quickly becomes time-consuming, and I don't have enough time. So I try to focus on what I really need and not waste my time checking my statistics and things like that. (Translated from French) |
| PwPD2 | PwPD in self-management mastery phase | Granular self-monitoring for managing increasing disease complexity | Meaningful self-monitoring requires granularity | Q102 | Here smileys are used [as response formats in Diary app]. I don’t feel like that. It’s not very meaningful. My mood is so differentiated— it cannot be captured by a smiley. It would be more meaningful to allow verbal information or structured statements. There is a middle way between simple pictorial symbols and completely free notes. Perhaps predefined statements related to mood would help, especially regarding later evaluation. You could formulate statements to tick off that relate to certain mental states— sad, anxious, angry— but phrased |

| | | | | | |
|---|---|---|---|---|---|
| | | | | | in a way that conveys a bit more nuance. Especially with regard to evaluation. Completely free notes are harder to evaluate later. |
| PwPD1 | PwPD in self-management mastery phase | Granular self-monitoring for managing increasing disease complexity | Self-management includes a variety of activities | Q103 | So something stupid, say, to take my medicaments. But every month I'm calculating if I have enough medicaments. So normally the software should be able to know that. And I can tell you 50% of the software are not doing it. So which is very important to have a reminder. To ask your doctor to have a paper [prescription] to go to the chemist [pharmacy] and to reorder medicaments. |
| PwPD4 | PwPD in self-management mastery phase | Granular self-monitoring for managing increasing disease complexity | Smartwatch helps to track physical activity and monitor personal limits for intensity | Q104 | The coach always tells us how often we should run, and beforehand we log our data [via smartwatch] and set the bike’s parameters based on how hard we can push—because right now my max is 70 watts. (..) The intensity level. Here, it’s marked from 50%, 60%, up to 70%. It’s okay—it goes up into the red zone. That’s the heart rate; that’s the heart rate. We didn’t push hard enough. Here, it shows how many hours, how many minutes? And the calories burned. (...) Every time, like when I load the latest workout, it asks me, “Was the workout hard? Was it less hard?” stuff like that. It does its calculations. (Translated from French) |
| PwPD6 | PwPD in self-management mastery phase | Granular self-monitoring for managing increasing disease complexity | Self-monitoring blood pressure as preparation for consultation with care team | Q105 | I have a blood pressure monitor. Um, I've been taking random readings for the last 2 or 3 weeks in preparation for the medical visit next week, because it's always high when he takes it in the surgery. It's quite random. I take notes on a spreadsheet. I take three readings every time. I don't do it very often. I bought the machine because I was having these very high readings at the doctors, but I didn't have any other symptoms. And he suggested I bought it and take it with me to him, and he would calibrate it or check the calibration against his manual method. And then he said, take it regularly and if you have a problem, let me know. And if I'm going for a health check 2 or 3 weeks beforehand, I start taking these random readings. |
| PwPD12 | PwPD in self-management mastery phase | Granular self-monitoring for managing increasing disease complexity | Granular self-monitoring on hourly basis can help to understand symptom fluctuations | Q106 | The electronic journal isn't specific about the times. In fact, it just says, “Today, I was in pain—back pain.” That’s it. Or drowsiness, or things like that. And so, it records all that for today, but not what time? Because was it in the morning or in the evening? And so in the end, when it gives a summary—well, a sort of summary. I was very disappointed because you could only see the days on the calendar with a little colored square for pain, drowsiness, etc. I thought that was a real shame—it didn’t help me at all. Eventually, after that, I bought a little notebook that I use. (Translated from French) |

| | | | | | |
|---|---|---|---|---|---|
| PwPD12 | PwPD in self-management mastery phase | Granular self-monitoring for managing increasing disease complexity | Self-monitoring as basis for medication self-adjustment | Q107 | I wrote a summary for the doctor. Yes, but I didn't show it to him because, first of all, he didn't ask for it. And second, I also had to explain it—that's what the summary is for. Actually, that was between the two appointments. The extra doses of Prolopa and Tramadol that I took. It’s to find out if I’m taking enough medication or if I need to increase the dose. (Translated from French) |
| PwPD4 | PwPD in self-management mastery phase | Granular self-monitoring for managing increasing disease complexity | Monitoring remaining medication stock to inform care team for timely prescriptions | Q108 | I’ve already done this [track medication stock] myself using an Excel spreadsheet. Because I take heart medication—blood pressure medication, medication for this, for that, and also for Parkinson’s. It’s actually a whole list. And the first question doctors ask when you go to see them is, “What medication do you need?” And being able to tell the doctor, “Prescribe this for me—I’m taking this…”—I put it in an Excel file. There you go: one of this per day. Click! That’s how much is left. And then I say, “I know exactly how long my supply will last.” But I am only doing this for managing my stock. (Translated from French) |
| PwPD1 | PwPD in self-management mastery phase | Granular self-monitoring for managing increasing disease complexity | Tiered education based on disease stage | Q109 | You should do information, a short format information in less than one hour. Something pretty informal to make people relax. But you should define the kind of population from Tier 1 to Tier 3. So Tier 1, let's say the youngest, the less destroyed guys, uh, the more technical oriented probably. And Tier 2, uh, people having the disease since 5, between 5 and 10 years and then people above, because the communication should be totally different. |
| PwPD1 | PwPD in self-management mastery phase | Granular self-monitoring for managing increasing disease complexity | Uneven motivation and skills for technology engagement among the patients | Q110 | You should absolutely classify before the patients - the patient who should answer to this software [use the eDiaries] should be classified. And it's horrible to say, but you should classify them with their level of competency [digital literacy]. And also, if they are willing to have a drop-down list box of 30 items, I'm probably sure that 90% of the people will refuse to enter [self-report symptoms]. |
| PwPD2 | PwPD in self-management mastery phase | Granular self-monitoring for managing increasing disease complexity | Usability issues related to lower digital literacy and familiarity with the system | Q111 | It's quite complicated for you as a patient if you are not internet- or technical-affine. Right. So you have to start the [gait] sensors, you have to start the daily test procedures and for this first phase I just followed the instructions of the app and I failed - I failed completely, right! I didn't want to look into the written documentation because there is an app, and I expect that the app is good enough to tell me what to do. This was okay after two weeks when I was already incorporated into the system and everything was set up and was running. But the first two weeks we didn't produce any data from the sensors because I was not informed by the app how to start them. |
| PwPD6 | PwPD in self-management mastery phase | Granular self-monitoring for managing increasing disease complexity | Preference for low complexity technology | Q112 | Interviewer: What do you think of having all these different apps doing different things for you? Would you prefer one app that does multiple things or rather one app for one thing?<br>Participant: Yeah. Um, I prefer them separate. If you have too much information, it's confusing. Maybe because I'm getting old, but I prefer simple things. |

| | | | | | |
|---|---|---|---|---|---|
| PwPD6 | PwPD in self-management mastery phase | Granular self-monitoring for managing increasing disease complexity | Technology should cater for a range of users and their preferences | Q113 | Parkinson's is generally an older person's disease. It doesn't mean you can't get it younger, but generally speaking, it is an older person's. It should be written, designed with that in mind. If it's made for a tablet, will it actually work on a phone? If it's made on a phone, will it scale up to the tablet or onto a screen if you're working on a computer? And if there's any time-relevant sections, take that in mind. The age of the people that are going to be working on it. But don't make it too slow. |
| PwPD8 | PwPD in self-management mastery phase | Granular self-monitoring for managing increasing disease complexity | Personal motivation to engage with technology may account for lower experience and existing barriers | Q114 | Interviewer: Is there anything else that we should consider, uh, for supporting Parkinson's patients with technology in general?<br>Participant: There are some who can't even send text messages. There is a broad scale, especially the elderly. The friendly approach would be - make it [technology] as simple as possible. But then again, 2 or 3 colleagues, let's say, ended up in a nursery home quite quickly because they didn't care enough. I would say it wasn't a necessity [to take care of health]. Their condition got so worse so quickly. But as a matter of fact, that is the way some people don't care. They rely solely on the doctor to provide them. They say "I'm sick, make me healthy." And they cannot be Motivated. |
| PwPD6 | PwPD in self-management mastery phase | Granular self-monitoring for managing increasing disease complexity | Self-guided onboarding and preference for in-person support | Q115 | Interviewer: Would you need some support in using these kind of tools at home by yourself?<br>Participant: I would probably say "let me have a go and see what happens." Okay. And then if I needed some help, I would respond better to a person, an individual. And I don't often find YouTube videos that easy to follow. Um, I find that pausing them all the time and going back, and it goes wrong, and you have to start again. |
| CG4 | PwPD in self-management mastery phase | Granular self-monitoring for managing increasing disease complexity | Trained staff can support older technology users and compensate for their lower digital literacy | Q116 | My brother is doing fine—there’s help available—but there might be people who are on their own and having trouble with computers. Plus, there’s a growing shortage of nurses in the healthcare sector. Maybe there should be training for people who want to help others. I don’t know, people like those in sports or in clubs who go through some kind of training and want to help out a little in their town, or something like that. (Translated from French) |
| CG5 | PwPD in self-management mastery phase | Granular self-monitoring for managing increasing disease complexity | Users who live alone require additional support for navigating technology | Q117 | Interviewer: Was it you who downloaded the app? Or was it someone else? For example, your grandchildren who helped you out?<br>Participants: No, it was me. We don't have any grandchildren yet. My husband and I have managed just fine. That's just how it is. Yes. But how else are we supposed to adapt? Otherwise, at a certain point, we just can’t do it anymore. And I feel like that’s something I need to point out. If you don’t have a child like me—the relationship my mother and I have—if you don’t have someone who can help you, they [older people] are lost. (Translated from French) |

| | | | | | |
|---|---|---|---|---|---|
| CG5 | PwPD in self-management mastery phase | Granular self-monitoring for managing increasing disease complexity | Not everyone is capable and interested in using technology | Q118 | It's great [technology] for people who are still in good shape, but also for those who are somewhat used to doing this. Let's just say. It depends on their education, their job, their... Anyone can do it, but you need someone who's at least a little interested in all that [technology]. (Translated from French) |
| CG5 | PwPD in self-management mastery phase | Granular self-monitoring for managing increasing disease complexity | -Non-medical personnel is sufficient to support in technology usage | Q119 | I had the idea - like at the front desk, or let’s say, the administrative office, the secretary - they might be able to help [with technology]. People are lost, but this is also for those who are at home. Yes, the secretary, actually, since doctors don’t have time - they just don’t have the time - that’s what I’d say. But there’s a lot to learn when it comes to technology. Yes, that’s true on one hand, since one can’t explain or show everything to everyone. (Translated from French) |
| PwPD8 | PwPD in self-management mastery phase | Expectations for tangible self-monitoring benefits | Technology seen as advantage for staying organized when managing the disease | Q120 | I'm seeing strongly the advantages of such service [eDiary] to have all the information stored in one place and accessible online so you don't have to carry paper around. And yes, and can compare better or can see developments better or changes over time. It provides so much advantages. If you have a serious illness, especially how you would not want to have it. But yes, of course there are people who are strictly against it. Um, because they don't want "Big brother to watch you." |
| PwPD4 | PwPD in self-management mastery phase | Expectations for tangible self-monitoring benefits | Preference for simple technology that does not require intense engagement | Q121 | I think the app is pretty easy to use. There are a lot of people. (..) Who can. (..) Who could use this. This new thing. Easy – it means to not ask for a lot of manual typing. If you have to type a three-page medical report, then I don't think anyone is going to use the app. (Translated from French) |
| PwPD2 | PwPD in self-management mastery phase | Expectations for tangible self-monitoring benefits | Automated data capture to objectify self-assessment and provide novel insights | Q122 | I can see a lot of benefits in having that [eDiary], but I suppose for some of these [symptoms] there is no alternative, but a smartwatch. See things like this one. Sleep is, uh, I know I have disturbed nights. I don't know, unless I ask my wife specifically. I would say I dream every night and I have quite vivid dreams every night. I'm not sure how much I move, how much I talk. Sometimes I'm aware I've been talking. Sometimes I'm not. And it would be useful to know what my sleep activity is. |
| PwPD8 | PwPD in self-management mastery phase | Expectations for tangible self-monitoring benefits | Self-monitoring device helps facilitate communication with care team | Q123 | The most interesting part of it [smartwatch] is to monitor the sleep state. And so that I could actually I feel it if I slept well or not. But so it has a quantified way of available data. So I could argue more when talking to a doctor more precisely to say ‘’things have gotten worse or better‘’ or I can quantify them, this information a bit. |

| | | | | | |
|---|---|---|---|---|---|
| PwPD8 | PwPD in self-management mastery phase | Expectations for tangible self-monitoring benefits | Preference for automated data capture as opposed to self-reporting | Q124 | It shouldn't be a lengthy questionnaire [in eDiary] or the most ideal use-case scenario is that the app provides, uh, collects all the information it needs, mostly by itself, without interfering. |
| PwPD12 | PwPD in self-management mastery phase | Expectations for tangible self-monitoring benefits | Preference for automated data capture as opposed to self-reporting | Q125 | It takes a little time [to answer eDiary questionnaires], that's true. But giving a rating - it is subjective. It would be good to have a tool that can collect data itself. (Translated from French) |
| PwPD8 | PwPD in self-management mastery phase | Expectations for tangible self-monitoring benefits | Mismatch between automated data capture and subjective perception | Q126 | The smartwatch monitors and it want specific information about how you felt, uh, like what it was [subjective perception of symptom]. And then as a result, it was a bit disappointing to hear, that even though I felt the symptoms, the watch didn't monitor [capture] anything or not strongly enough or not clearly enough. |
| PwPD12 | PwPD in self-management mastery phase | Expectations for tangible self-monitoring benefits | Doubt in device reliability – errors in data capture | Q127 | I'm not sure if it [sleep tracker] is very reliable, though. If that's all it does, I wonder how it's going to estimate the quality of sleep, anyway? Because the naps aren't recorded there. (Translated from French) |
| PwPD1 | PwPD in self-management mastery phase | Expectations for tangible self-monitoring benefits | Devices obstructing existing routines | Q128 | I did plenty of test, but I'm not wearing a watch [smartwatch] anymore. So I had one with Padova [study]. I had another phone, so it was complicated to have two phones in the pocket. Uh, the private one and the one of a study and the watch. Now I'm thinking more and more to have less equipment on me. |
| PwPD1 | PwPD in self-management mastery phase | Expectations for tangible self-monitoring benefits | Granular self-monitoring is needed to inform treatment decisions | Q129 | I think the problem of doctors is that they are providing medicaments on what they know, so from the patient [self-reports], but not the full day. I would like to have real figures over the complete day, to see if there is some moment in a day where I feel better or worse. This is something very difficult to find out. |
| PwPD1 | PwPD in self-management mastery phase | Expectations for tangible self-monitoring benefits | Self-monitoring value should be clear | Q130 | We should increase the quality of the software, but really show added value and not simply a reporting. |
| PwPD6 | PwPD in self-management mastery phase | Expectations for tangible self-monitoring benefits | Exploring personal health information | Q131 | The trainer asked me to wear it [heart rate wearable monitor] for the heart rate. He likes to keep an eye on the heart rate throughout the exercises, but the rest of graphs [in the app] is just for my amusement really. |

| | | | | | |
|---|---|---|---|---|---|
| PwPD8 | PwPD in self-management mastery phase | Expectations for tangible self-monitoring benefits | Lower tolerance for technology intrusiveness | Q132 | Interviewer: And about the diary - what did you think of it proactively asking you questions?<br>Participant: To be honest - it bugs me. I understand that it would be useful for myself, both and for the community [care team] as a general, but it is quite tiresome to document every day how you feel. And yes, making it as easy for the user to provide the information as possible without bugging him, that is a core issue. I would say. |
| PwPD12 | PwPD in self-management mastery phase | Expectations for tangible self-monitoring benefits | Self-awareness is not a sufficient motivation for self-monitoring | Q133 | If I had to do [self-monitoring] for research purposes, I would do it very, very thoroughly. If it were to affect the dose of medication I take, for example, I would monitor it more closely. But if it just gives me data without providing a solution then perhaps no...(Translated from French) |
| PwPD8 | PwPD in self-management mastery phase | Expectations for tangible self-monitoring benefits | Defining the purpose of self-monitoring | Q134 | I would like to add that tracking your daily symptoms - Daily is even too rough [seldom]. I actually think that in the in the clinic you could get a sheet where you should note every hour, which is quite tiresome, but it is necessary to really get into the fine-tuning of or to understand how the medication works or does not work and where to interfere. Daily basis is way too rough as a schedule. And then it gets difficult because, daily evaluation on an hourly basis provides a very fine data. |
| PwPD8 | PwPD in self-management mastery phase | Expectations for tangible self-monitoring benefits | Matching self-monitoring intensity with intended purpose | Q135 | Honestly speaking, people will probably not do it for a longer time. Maybe it is not even necessary for longer time, but there should be an option to say, "okay, now let's start for one week or two weeks, we do a very fine monitoring of how the situation is, and then we can decide of, uh, what is the best way to change or adapt your medication". |
| PwPD8 | PwPD in self-management mastery phase | Expectations for tangible self-monitoring benefits | Preference for low quantity and higher frequency self-monitoring | Q136 | Interviewer: What you think about filling eDiary questionnaires in terms of quantities? E.g. sending you one big questionnaire before consultation or rather filling it bit by bit on a daily basis?<br>Participant: You have pages of pages of questionnaires. And at some point you get tired and you want to get ready [for consultation] and you are not so concise or you honestly don't remember anything precisely anymore. Um, how conditions [symptoms] were or how conditions changed. So a continuous tracking is anyway. Would be the better solution because it provides more precise data than one big questionnaire. |
| PwPD4 | PwPD in self-management mastery phase | Expectations for tangible self-monitoring benefits | Choosing personally relevant self-monitoring questions and adjusting questioning frequency based on the goals | Q137 | Interviewer: Do you want to choose, say, three or five questions [in eDiary]? Do you want to do that yourself?<br>Participant: That would be great—for example, that’s what I told you. I want to know, for example, how meals affect the absorption and effectiveness of the medication. I provide data every day, so I answer questions every day. But if we wanted to monitor the progression of the disease, if necessary, we’d need to do it less frequently—that is, once a month. (Translated from French) |

| | | | | | |
|---|---|---|---|---|---|
| PwPD8 | PwPD in self-management mastery phase | Expectations for tangible self-monitoring benefits | Defining self-monitoring frequency and load based on self-management goals | Q138 | ‘’I exercised - my symptoms went down.’’ - if you can combine those two, if you can just show simply I mean, if you track this for a month, then we will give you a report of whether this particular exercise helped your symptoms. You wouldn't have to do it for very long. You could do it over two weeks even and get that sort of level of knowledge. So rather than saying to somebody, ‘’can you do it for 30 years?’’ Say to them, ‘’look, we recommend that you look at your exercise regime once a year for two weeks.’’ |
| PwPD2 | PwPD in self-management mastery phase | Expectations for tangible self-monitoring benefits | Self-monitoring feedback is not actionable | Q139 | To give the right information back- the information to reflect, to reflect the situation, not the medical situation, not the medical stuff, because they [patients] don't understand that, right? So it's important for the doctors. It's important for researchers to train the algorithms. This is very well understood. But from a patient point of view this is not enough, the feedback I get. I want to know what would be the right change in your behavior to improve the situation. |
| PwPD2 | PwPD in self-management mastery phase | Expectations for tangible self-monitoring benefits | Self-monitoring feedback is not actionable | Q140 | All this stuff [using self-monitoring apps]. Right. Doing it and doing it and doing it. And next day you do it again. There should be some valuable feedback to the patient to help them to manage their day. Right. (..) Or to help them to just gather [talk] with their doctors in discussion how to move to the next step of therapy, which could be helpful. |
| PwPD4 | PwPD in self-management mastery phase | Expectations for tangible self-monitoring benefits | Self-monitoring as preparation for consultations to make it more efficient | Q141 | If the doctor has a questionnaire that he sends to patients, they can already ask certain questions that interest him. Patients can think things over at home—it might be easier to gather the information without stress—write it down, and hand it in that same day or send an email to the doctor beforehand. I think that’s a great idea. Personally, I find that if she asks me during the session, it helps us make progress and saves a little time. It saves the doctor time, too. (Translated from French) |
| PwPD6 | PwPD in self-management mastery phase | Expectations for tangible self-monitoring benefits | Self-monitoring requires actionable feedback | Q142 | I think it would be a good idea to have graphs, as long as it doesn’t baffle you with science. If it had some sort of summary " you need to go see your doctor" or "everything is fine". |
| PwPD6 | PwPD in self-management mastery phase | Expectations for tangible self-monitoring benefits | Self-monitoring as preparation for consultation | Q143 | I think that would be a good idea to fill questionnaires before consultation. Because sometimes you go to the doctors and they seem so many patients they can't remember everybody. . And if you go, particularly if you go to see the doctor and for some reason he's not there and you get somebody else other than who you're expecting to see. They then have to spend time looking at the computer to see what they're talking about. Whereas if there was some document or. (..) Would it be on the computer or sent in by mail or whatever, where when the doctor calls you in to, to see him, he's got some idea why you're there. And if it's an ongoing treatment. |

| | | | | | |
|---|---|---|---|---|---|
| PwPD7 | PwPD in self-management mastery phase | Expectations for tangible self-monitoring benefits | Self-monitoring requires actionable feedback | Q144 | It could almost be used as a planning tool [eDiary] to say my handwriting is starting to go down. I can do something about that. I can concentrate, I can do better. You know, if you look at my signature on these pages, you know. That fits the box. I know my writing there is good. But there are times when its much worse. Yeah. And so having an indicator that I need to improve on certain skills would be, it would be a good management tool. Like a school report – where one could do better. |
| PwPD7 | PwPD in self-management mastery phase | Expectations for tangible self-monitoring benefits | Self-monitoring apps to account for recall bias and prepare for consultation | Q145 | You could do a three monthly historical one that would look at the progression over that three months and say, well, the average of pain has gone from one to two, or it's gone from two to one. Uh, that would actually show your GP [general pratictioner] that something is either going bad or is okay. You're doing it on a daily or weekly basis. And that you'd just have at the end of that period a summary. You hit the button and it says "your average pain score was six". It would give you a routine and it would be something like "oh I'm going to the doctors tomorrow. And I've forgotten all about this." And instead of you taking seven from memory you take this [app feedback summary]. |
| PwPD1 | PwPD in self-management mastery phase | Expectations for tangible self-monitoring benefits | Self-monitoring as motivating activity to improve own status | Q146 | I was watching myself how I was responding [to self-monitoring tasks in the app]. There was a very important exercise with the voice. You should say ”Ahhhh” as long as possible. So I know that this was taking 30s. So normally you have to press two times or three times. When I started the test, I was obliged to press three times, and some days I was racing only two times and I was saying "I beat the machine"! |
| PwPD7 | PwPD in self-management mastery phase | Expectations for tangible self-monitoring benefits | Adaptable self-monitoring content can facilitate engagement | Q147 | Interviewer: Is there anything we should consider when designing technology to support patients?<br>Participant: The simpler, the better or the more prompted responses. You know, you could set up parameters for the ones [symptoms] you want to see that are important or the less important - you categorize them. That if you do it as a setup and it guides you through, then that would make it easier [to respond] because then if you put zero in it, it just says, ‘’right, I'm out.’’ |
| PwPD7 | PwPD in self-management mastery phase | Expectations for tangible self-monitoring benefits | Monitor personally relevant information makes the devices more engaging | Q148 | Interviewer: What is the best way to answer these questionnaires in eDiary?<br>Participant: I would say the you would have to look at the actual categories. Uh because some of them are not going to go away - Loss of smell. You know in fact I would put an ability to override so that, as I say, the sense of smell. I know my sense of smell is gone. It's gone, and I'm not going to be able to do anything about it. Therefore, why is it there [in eDiary]? Then it wouldn't become a chore. It would become an analysis tool. |
| PwPD7 | PwPD in self-management mastery phase | Expectations for tangible self- | Self-monitoring information that is actionable | Q149 | It's like blood tests, really, you know, if you want to monitor something, it's good to have it monitored. But if it's not going to change one way or the other, why do it? |

| | | | | | |
|---|---|---|---|---|---|
| | | monitoring benefits | | | |
| PwPD12 | PwPD in self-management mastery phase | Self-awareness through in-depth reflection and pattern recognition | eDiaries to identify patterns in monitored data – e.g. symptom fluctuations in relation to medication intake | Q150 | It's great if the app could prompt you, for example, at the end of the day [to fill out thequestionnaires]. But I think it would be handy if, say, a symptom comes up regularly and you just had to open the app and click once. So, right now I’m in pain. And then the app records that it’s at a certain time and that I’ve entered it once. And the app is smart enough to record that and make the connection between the pain at 3:00 and taking medication, for example, an hour later than usual. (Translated from French) |
| PwPD7 | PwPD in self-management mastery phase | Self-awareness through in-depth reflection and pattern recognition | Identifying patterns in self-monitored data to guide self-management | Q151 | So you could just sort of like have a bar graph "I've been depressed this many times. I've been happy this many times, or I did exercise and I was happy". Like, if I had done all my exercise for the day, it shows. So it's a result, an output rather than just data. What's the point of seeing a list of stuff otherwise? If you sort of can tie in - you've tracked their exercise, did it make me happier? Should I do therefore more exercise? You know, Results - Outcome. ‘’Should I do more of this exercise or shouldn’t I?". |
| PwPD1 | PwPD in self-management mastery phase | Self-awareness through in-depth reflection and pattern recognition | Unable to interpret self-monitoring reports | Q152 | I can provide data [via devices] but I don't know how to analyse them. |
| PwPD2 | PwPD in self-management mastery phase | Self-awareness through in-depth reflection and pattern recognition | Unable to interpret self-monitoring reports | Q153 | You can look into what your gait sensors deliver to the app. And I did this on a daily basis to look into that. But the issue is - what can I derive from that? If I'm not very well trained, if I don't have the knowledge what these parameters mean - what does it mean for me that my length step is varying, or in the course of the day that in the afternoon I have shorter steps than in the morning? What is the consequence of that? I have no idea as a patient. |
| PwPD2 | PwPD in self-management mastery phase | Self-awareness through in-depth reflection and pattern recognition | HCP-led data interpretation can improve self-monitoring value | Q154 | I did this with the reports produced by the Portabiles app [gait sensors] enhanced by additional remarks from the trainers [nurse] side. Right. So they [nurse] improved the records by putting their own assessment based on the data they see. So it's not just the app and the sensor data, but it's some information given by the nurses to put together the entire report. And I shared this with my doctor and he was very happy to see this was the first time he saw a stuff like this anyway. |

| | | | | | |
|---|---|---|---|---|---|
| PwPD8 | PwPD in self-management mastery phase | Self-awareness through in-depth reflection and pattern recognition | Preference for HCP-lead feedback interpretation and action planning | Q155 | Interviewer: What are your thoughts about having these eDiary feedback reports?<br>Participant: Like maybe for myself - they don't help much. I mean, after all, it is the doctor. I can look at them and say yes. But after all, it is the doctor who has to change the medication plan or have to discuss what to do next. |
| PwPD12 | PwPD in self-management mastery phase | Self-awareness through in-depth reflection and pattern recognition | HCP should supervise device usage and provide feedback | Q156 | I can see the exercises and do them [in the app]. But I need an outside eye to tell me if I'm doing them right or not. The app is the first step. But with the app—I mean, in actual practice—you need an outside eye. Because when you look at it, actually. With the magnifying glass, there’s no feedback—it’s an open loop. (Translated from French) |
| PwPD12 | PwPD in self-management mastery phase | Self-awareness through in-depth reflection and pattern recognition | Wish for HCP-mediated self-monitoring feedback | Q157 | Interviewer: Is this something [gait sensors] you'd like to use for yourself?<br>Participant: No, I think doctors can use it to check in on their patients a little bit. But in the long run, wearing it all the time—is that really useful for the doctor, too? I think it’s useful for debriefing afterward and providing feedback to patients, but not directly to the patients. It always has to go through the doctor to be filtered. I think it would even be wrong to give advice directly to the patient without going through the doctors. (Translated from French) |
| PwPD12 | PwPD in self-management mastery phase | Self-awareness through in-depth reflection and pattern recognition | Preference for HCP-lead self-monitored data interpretation | Q158 | Sometimes I wonder if we could make the connection between one thing and another—like fatigue, anxiety, and stress—which can influence one another. And afterwards it’s the doctor who will de-code all this. I’m not going to interpret it myself; I’ll ask a doctor to interpret it for me. I’ll fill out the form very carefully. But after that, I’m not going to do a self-assessment. (Translated from French) |
| PwPD2 | PwPD in self-management mastery phase | Self-awareness through in-depth reflection and pattern recognition | Gaining disease knowledge and preparing for the future ahead | Q159 | Parkinson's is a very difficult disease to understand in all aspects. Nobody has the total knowledge because there are so many different variations and things like that. And if I look into the groups I'm working with. Every party [every person] there has its own, his own Parkinson. So I'm afraid I will never cover the entire stuff. But with regard to my own person, I think I have at least understood what's going on. And I'm quite well prepared for the next steps in future, although I don't know what will be the development there. |
| PwPD7 | PwPD in self-management mastery phase | Self-awareness through in-depth reflection and pattern recognition | Awareness of own limitations | Q160 | Interviewer: Would you say that you understand Parkinson's now?<br>Participant: No, because I don't think anybody does. I discussed that kind of thing with my father, and he said that the definition of a university professor is a teacher who knows what it knows what he doesn't know - he knows his limitations. So I know my limitations. |

| | | | | | |
|---|---|---|---|---|---|
| PwPD8 | PwPD in self-management mastery phase | Self-awareness through in-depth reflection and pattern recognition | Knowledge saturation achieved, wish for novel information | Q161 | I think I have, uh, basic understanding of the disease or let's say, condition. Well, roughly, but then again, uh, the doctors don't understand it [Parkinson's] fully themselves. I think I know enough of it. Then again, I don't want to. I really don't want to know everything. In the first years, there was a great eagerness, of course, to understand What is this disease? How will it proceed? But it is, after all. At some point you realize, okay, more knowledge doesn't bring more, doesn't have any benefits. And you to learn that there isn't actually that much new. There is a lot of research going on. Yes. Um, but the results are "meh" [disappointing]. |
| PwPD8 | PwPD in self-management mastery phase | Self-awareness through in-depth reflection and pattern recognition | Experienced patients unable to find specialized knowledge | Q162 | Interviewer: Have you tried to look up to things online, Wikipedia, ChatGPT or any medical journals. How was your experience there?<br>Participant: Um, mixed, I must say, um, some information you just don't get or are very hard to get or just don't exist. Like detailed information about how to set, how to program the [medication] pump, for instance, or how could how to adapt it to possible needs. |
| PwPD8 | PwPD in self-management mastery phase | Self-awareness through in-depth reflection and pattern recognition | Continuous look for new useful information | Q163 | In the first years, I wouldn't have needed any self-help group. I wouldn't have needed any newsletters and such, and I didn't, um, but that changes too. When you're sort of always are or are always on the lookout, if there's a new straw [new information] that you can cling to, that might help. |
| PwPD8 | PwPD in self-management mastery phase | Self-awareness through in-depth reflection and pattern recognition | Deepening PD knowledge in more niche topics | Q164 | As the disease progresses, there are always Parkinson symptoms in the narrower sense. And then there are symptoms which are not directly Parkinson's-related [non-cardinal symptoms]. Um, but come with it, like a bad sleeping habit, the digestion that is not working so well as it should. You should provide the information that these things come and that you focus not only on the pure Parkinson symptoms [cardinal symptoms] in the narrow sense, but that people are aware that it will broaden out. Problems with the speech, and all kinds of "smaller symptoms" or not even symptoms, but just "conditions", let's say that will come, in which you are not necessarily prepared for and not necessarily expect. |
| PwPD8 | PwPD in self-management mastery phase | Self-awareness through in-depth reflection and pattern recognition | Filtering out repetitive information and looking for novel insights | Q165 | From my experience in the last years, once a month is more than enough [to receive information] because there is not that much [new] information. And to write everything and then you get sometimes the same information 2 or 3 times in different forms or from different sources. And then you have to sort out – ”oh yes, actually it isn't something new, it is something I read already a while ago.” So no, you really have to take care to not drown in information. And so I'm quite happy that in my self-help group [patient association], there are some volunteers, who provide a filter function and read really everything because they are so inclined. |

| | | | | | |
|---|---|---|---|---|---|
| PwPD1 | PwPD in self-management mastery phase | Self-awareness through in-depth reflection and pattern recognition | Sharing experiential knowledge among peers | Q166 | Im in contact with a, let's say, a group of ten people having Parkinson's disease. So we have a common problem. And then there is specificity person by person. And in the team, we are exchanging. So most of the time I'm driving back the people at home [from boxing club] because some of them are not driving. And so we have one hour in the car we said, how do you feel at the moment? What is your feeling with this medicament? So we are exchanging quite a lot. It's a kind of social club. But yeah, people are very open when between sick people. So they are fully transparent. The discussion is more direct probably than with the doctor. |
| PwPD1 | PwPD in self-management mastery phase | Self-awareness through in-depth reflection and pattern recognition | Learning from peer experience as opposed to care team | Q167 | For example, in my bed when I'm sleeping on the right side. Uh. It's complicated. I have a pain in my arm and I don't know where to put my arm. So this is the first question I asked to my colleagues and I said "how do you sleep?" And they say, "ah, I used to move my arm like this" and so on. So this is the kind of trick that only a patient knows, and not especially the doctors, because they are not in the same situation. I learned more on the day-to-day life with Parkinson's, with my colleagues, with patients. |
| PwPD2 | PwPD in self-management mastery phase | Self-awareness through in-depth reflection and pattern recognition | Trust in public information – fact-checking | Q168 | It is always the method of second opinion. Right. I read the sources and then I go to another source, another channel, and look if they share this or support this view, or are there different opinions on the same issue out there? Then what would be the most valuable of that? I don't know, but in many cases, if I can come back with 2- 3 sources on the same issue which tell me the same, more or less, then this is a at least a way to build some trust, right? (PD2, Pos. 37) |
| PwPD2 | PwPD in self-management mastery phase | Self-awareness through in-depth reflection and pattern recognition | Learning from peer-experience | Q169 | The most valuable way of course, would be - "does it really work?" Do you have some references in the patient's world to see? Does this method you propose or, let me say, the medication or therapies - Do they work? Is there really some benefit of that? So reports from [other] patients are very, very important for me. |
| PwPD4 | PwPD in self-management mastery phase | Self-awareness through in-depth reflection and pattern recognition | Pro-active search for novel information | Q170 | I often do research, usually on YouTube. To check out the latest information, because Parkinson Luxembourg [PD association] is also posting videos on YouTube now. Treatments—especially the new ones involving stimulation—that’s what interests me. I’ve also watched some simple ones—simple, motivational talks. I watch almost everything. Everything. Every video on YouTube. Because I’m interested in it, after all. (Translated from French) |
| PwPD4 | PwPD in self-management mastery phase | Self-awareness through in-depth reflection and pattern recognition | Learning on demand – when symptoms fluctuate | Q171 | When I'm feeling down because of my illness. (..) That's when I look at what others are doing, how they're getting back on track—it motivates me and helps me. (..) Because for me, it gives me confidence. But it’s been a while that I’ve done my research because right now, I feel great. (Translated from French) |

| | | | | | |
|---|---|---|---|---|---|
| PwPD6 | PwPD in self-management mastery phase | Self-awareness through in-depth reflection and pattern recognition | Finding personally relevant information is difficult | Q172 | I haven't really looked around for explanations of medical terms. I might look up a medical term, but you don't always get the right answer. Or sometimes the explanation doesn't seem relevant to what you have. And I don't know if it's because there's different meanings for the word in different aspects or if it's just wrong. |
| PwPD6 | PwPD in self-management mastery phase | Self-awareness through in-depth reflection and pattern recognition | Learning on demand when new symptoms appear | Q173 | It would be interesting to have information about symptoms. Um, particularly if you notice something new. And if it had somewhere to go rather than bother the doctor in the first instance. |
| PwPD11 | PwPD in limited autonomy and late adaptation phase | Increasing caregivers’ involvement – from emotional support to co-management | Importance of coping support from family | Q174 | I have a husband who is very understanding and who still wants to do a lot things. And I have children who are very understanding, too. (Translated from French) |
| PwPD12 | PwPD in limited autonomy and late adaptation phase | Increasing caregivers’ involvement – from emotional support to co-management | Caregivers experience emotional burden | Q175 | When they were little and I explained Parkinson’s disease to them, kids adapt very quickly. I told them I had trouble writing, and they helped me make the grocery list. Oh, right—are you putting a ham-and-cheese sandwich on the list? That’s good. When I started having trouble swallowing, they took a course on how to clear the airway. And I think it’s important to talk about this with those closest to you. And maybe offer some ways to reassure them. I find that we often talk about the person with the disease but not enough about the people around them. (Translated from French) |
| PwPD6 | PwPD in limited autonomy and late adaptation phase | Increasing caregivers’ involvement – from emotional support to co-management | Caregivers support patients in communicating with care team | Q176 | My wife always came in to the consultation with me because otherwise I have to repeat everything the doctor said. Um, and I don't always get it 100% right. So she would come in every time. And doctor did say to her [wife], "Have you noticed this? Have you noticed that? Is it any different from before? How much has he changed ?" in those sort of questions. |
| PwPD7 | PwPD in limited autonomy and late adaptation phase | Increasing caregivers’ involvement – from emotional support to co-management | Caregiver support patients in learning about PD | Q177 | I have a support group of my family who, uh, my two daughters are very keen on, on looking at anything they see or read about Parkinson's. I have basically followed up on anything that the girls have found, um, read through articles. |

| | | | | | |
|---|---|---|---|---|---|
| CG1 | PwPD in limited autonomy and late adaptation phase | Increasing caregivers’ involvement – from emotional support to co-management | Deteriorating patient status and caregiver emotional burden | Q178 | Interviewer: What was it like for you to support your wife in Parkinson's?<br>Participant: It was slowly getting a little bit harder. She was losing mobility. She was working with the rollator. And then in the last months, she was quite a lot in a wheelchair, and it was more a mixture. She had a hip operation about three years ago. And then she was waiting for this left knee to replace. And I think, well, it's very hard to say what was worse. It's a combination. You know, Parkinson is more just like underlying disease. |
| CG1 | PwPD in limited autonomy and late adaptation phase | Increasing caregivers’ involvement – from emotional support to co-management | Caregiver gradually takes over patient self-monitoring duties | Q179 | I slowly I took over sorting out the medication. Yes. So I did that more and more. So we had boxes I slowly took over that. I would say probably my main thing. Thing to sort out the medication and make sure that we have enough from the doctor, you know, paper and so on, and go to the pharmacy and get these things, I did more and more shopping and so on. And I did a little bit cooking, but not much. The kitchen was her main thing. Yeah. |
| CG1 | PwPD in limited autonomy and late adaptation phase | Increasing caregivers’ involvement – from emotional support to co-management | Caregiver supports patients in communicating with care team | Q180 | It seemed like, maybe it was Parkinson, like she had more and more trouble with different languages there was also a question of to make sure that we asked about this and that [to doctor]. So I very often I came with her, especially with the new doctor I would join just to make sure. Her normal, the regular Parkinson neurologist she would usually go herself but I came in also very often with the surgeries, which was non Parkinson problems. I was there most of the time. Sometimes he wanted to make sure that she understood what the guy was meaning and so on. So I came. Yeah, just second opinion. |
| CG1 | PwPD in limited autonomy and late adaptation phase | Increasing caregivers’ involvement – from emotional support to co-management | Caregivers gradually gain disease knowledge and learn to recognize people with PD in the wild | Q181 | Interviewer: Would you say that in these almost 20 years that you understand her condition - Parkinson's as a disease now yourself?<br>Participant: It's hard to tell, really. It's really hard to tell. I don't think one can ever totally understand the problems of Parkinson, but I can see one thing I noticed. Last year we met in a reunion from my old classmates and some of them I hadn't seen for 50 years. And when I saw one of them, I said, ah, I know what's happening here. Just being around people with Parkinson's and my wife and so on, I could see the way this guy.. This guy was very, very athletic. He's a mountain climber and he's been to the North Pole and, and things. And when I saw him walk into the lobby. And then he said later, yes, I was diagnosed a couple of years ago. Okay. See? So it's something I learned. |
| CG1 | PwPD in limited autonomy and late adaptation phase | Increasing caregivers’ involvement – from emotional support to co-management | Caregiver assists with medication intake | Q182 | I'm very I'm not very good with [medication] names, but I know when I see them. I know she has medication for Parkinson's and for blood pressure and for the thyroid. So she has different medications. So and I know more or less why most of it is there. Like for the blood pressure - they changed it and then her blood pressure is very low in the morning. And I told the doctor and then she changed to a different type. So yeah, I try to keep up with it and track it. |

| | | | | | |
|---|---|---|---|---|---|
| CG1 | PwPD in limited autonomy and late adaptation phase | Increasing caregivers’ involvement – from emotional support to co-management | Caregiver learns alongside the patient – mutual knowledge gains | Q183 | Interviewer: Comparing your understanding and then your wife’s understanding. Who would you say is more knowledgeable in Parkinson’s?<br>Participant: I would say equal. More or less. We discuss it. She tells me she saw this and we discuss it. |
| CG2 | PwPD in limited autonomy and late adaptation phase | Increasing caregivers’ involvement – from emotional support to co-management | High baseline education facilitates learning about PD | Q184 | I have to say, look, honestly, I'm way too well-educated. I mean, there's no other way of putting it. If you were not.. if you had not been to university and had not studied whatever, I doubt that you could have read some of them [scientific articles] because they really are very difficult you know, that sounds terrible, but what else can you say? I spent way too long reading very boring papers for university, but I obviously am not a medical professional, but I can follow, if I don't know a word, I can just skip it or guess it. |
| CG3 | PwPD in limited autonomy and late adaptation phase | Increasing caregivers’ involvement – from emotional support to co-management | Learning about psychological PD manifestations | Q185 | I think what could be interesting is maybe to put some emphasis about the psychological effect on the behavior. Maybe it's due to medications, maybe it's the normal, classical evolution of the illness. Um, because it can be that we only think that it's something that has a physical effect, but I'm not sure it has only a physical effect. |
| CG3 | PwPD in limited autonomy and late adaptation phase | Increasing caregivers’ involvement – from emotional support to co-management | Caregiver needs to learn the full PD trajectory | Q186 | She was diagnosed quite early, which normally is good. I know that there is a phase which is called "honeymoon", where there are no really effects on Parkinson's. But then I don't know how it can degenerate – you reach a certain point and then it degenerates exponentially or not? Maybe the curve of the illness progression could be more promoted. Maybe some statistics on how long the disease lasts, what are the initial effects? Medium effects? Final effects? Uh, life cycle of the illness. Maybe could be helpful. |
| CG3 | PwPD in limited autonomy and late adaptation phase | Increasing caregivers’ involvement – from emotional support to co-management | Importance of understanding disease progression trajectory | Q187 | This is very interesting to see where you are [in terms of PD progression] because don't know where the person is situated. But this could be good because it's like for the kids, "the growth curve". So you see more or less where you will arrive and where you are and if you're in the curve or not. So this can really be, in my opinion, very interesting. |
| CG5 | PwPD in limited autonomy and late adaptation phase | Increasing caregivers’ involvement – from emotional support to co-management | Caregiver needs education in order to assist patients | Q188 | Things were progressing over time—the symptoms, the doctor’s visits, the independence she was losing more and more. But I kept myself informed from the start. I went with her [my mother] to her doctor’s appointments—to find out what was going on, to stay informed—since she couldn’t really talk to me much or tell me much afterward. And I still wanted to know, because whenever something wasn’t right at home, she’d call, and I went to see her almost every day. (Translated from French) |

| | | | | | |
|---|---|---|---|---|---|
| CG1 | PwPD in limited autonomy and late adaptation phase | Increasing caregivers’ involvement – from emotional support to co-management | Deteriorating patient status and caregiver emotional burden | Q189 | I would not say that the disease affected her much at the start. She had problems sleeping sometimes at night. But it was always getting a little bit worse, you know, more mobility and driving was one of the things she was really upset about. She was driving always less and less. Like she was a great knitter also. And she loved to knit like for our grandson and so on, you know, sweaters and things. And then it just always got worse and worse. And she was making more mistakes and it upset her. It was very hard to see because she saw the mistakes herself and she thought she could correct them, but was always getting worse and worse. |
| CG1 | PwPD in limited autonomy and late adaptation phase | Increasing caregivers’ involvement – from emotional support to co-management | Acceptance of caregiving duties | Q190 | Interviewer: Do you think supporting your wife with Parkinson's affects your own life, well-being or your mental health?<br>Participant: I don't know about mental health, but of course it affects my life. Yes, it's part of my life now. Yes. And I accept that. It's part. It's what I do. And now you know. And I don’t have much other things to do anyway, so it's fine. |
| CG2 | PwPD in limited autonomy and late adaptation phase | Increasing caregivers’ involvement – from emotional support to co-management | Caregiver emotional burden | Q191 | My mother lived with us for quite a long period of time. I suppose the last 5 or 6 years of that time, she was quite heavily affected by Parkinson's. Um, overall, yeah, wasn't really a great period. I would say that the biggest thing I lacked was the knowledge of how much it's a mental disease, is how much the dementia and how much the overall personality changes can be quite major. My mother went from having certain b**chy elements of her character to being an absolute b**ch. I really wasn't expecting that. I really was confronted with the mental. You don't think of it. It's [PD] shown more as a physical disease. I mean, not just in terms of being chronically ill, but it does change the person's mind, I think. |
| CG2 | PwPD in limited autonomy and late adaptation phase | Increasing caregivers’ involvement – from emotional support to co-management | Declining patient independence and high caregiver burden | Q192 | You know, it was this sort of thing where in her mind you could see that there were a lot of memory issues and a lot of forgetfulness, and she became very reliant on me, but she hated being reliant on me. So it was difficult. |
| CG2 | PwPD in limited autonomy and late adaptation phase | Increasing caregivers’ involvement – from emotional support to co-management | Patient cognitive decline is burdensome for caregiver | Q193 | It's very difficult to separate the disease from the person because obviously the traits of the person remain. But let's just say that she didn't go happily. She went very miserably and very unhappy and very resentful and very angry. So, I mean, to be honest with you, it's hard to separate this, but I would say that her physical stuff was not a problem, but the mental. |
| CG2 | PwPD in limited autonomy and late adaptation phase | Increasing caregivers’ involvement – from emotional | Caregiver need of comprehensive PD understanding | Q194 | That is actually the point that wasn't clear at all. It [Parkinson] is really presented in the common literature, as a physical [disease]. Yeah. As a as a tremor and as a movement and as bradykinesia, all of those things are the really common listed symptoms. They don't say that nearly everybody gets Parkinson's dementia. It's really not clear. Perhaps that is what I would |

| | | | | | |
|---|---|---|---|---|---|
| | | support to co-management | | | put as my major issue. I was expecting the physical issues. I was not expecting the mental ones. |
| CG2 | PwPD in limited autonomy and late adaptation phase | Increasing caregivers’ involvement – from emotional support to co-management | Caregiver financial burden | Q195 | Interviewer: Would you say that your mother's disease affected yourself?<br>Participant: Oh, God. Yeah, I had a financial collapse. I'm still trying to recover. Let's just say that five years of complete absolute catastrophe. |
| CG2 | PwPD in limited autonomy and late adaptation phase | Increasing caregivers’ involvement – from emotional support to co-management | Caregiving duties clash with their personal lives | Q196 | Interviewer: Having someone like a nurse or medical assistant or a social worker helping you on these matters, would that been useful?<br>Participant: Yeah, full time, but I think you need some sort of alleviation. Yes, of the mental. You know, even if somebody just to sit with her, you know what I mean? I'm meant to be working. I'm meant to be looking after kids, and I'm meant to be looking after her. I can tell you - you can't. Wasn't a great year… |
| CG2 | PwPD in limited autonomy and late adaptation phase | Increasing caregivers’ involvement – from emotional support to co-management | Struggling with caregiving burden | Q197 | I think the big point is that they [caregivers] need more help. The caregiver can say "I'm really struggling". You know, or "I'm not really struggling. I'm fine, we're perfectly happy we have enough care or we don't have enough care" because I mean, I was young, I'm still vaguely am, but I was younger then, but, , I can't imagine having to look after my mother as if I was a man in my 90’s looking after my mother. I would be tired. |
| CG5 | PwPD in limited autonomy and late adaptation phase | Increasing caregivers’ involvement – from emotional support to co-management | Physical caregiver burden | Q198 | Once, she was on the floor when I came in, and she was pretty heavy. And I had trouble lifting her because it's hard. Yes, she couldn't help, and it went on like that for years, and it was getting harder and harder. (Translated from French) |
| CG5 | PwPD in limited autonomy and late adaptation phase | Increasing caregivers’ involvement – from emotional support to co-management | Overcoming disease acceptance and learn to cope with it | Q199 | When you're sick, you accept it—you have to accept it—but that's not always the case with every illness. It's not like that if you have cancer, for example. But with Parkinson's, you also have to try to live with it. It's hard, but you have to. (Translated from French) |
| CG5 | PwPD in limited autonomy and late adaptation phase | Increasing caregivers’ involvement – from emotional | Fighting against PD is important | Q200 | When someone talks about their illness, it's more about what they're still able to do; they need to show... that they haven't given up and that they're staying positive. (Translated from French) |

| | | | | | |
|---|---|---|---|---|---|
| | | support to co-management | | | |
| PwPD1 | PwPD in limited autonomy and late adaptation phase | Increasing caregivers’ involvement – from emotional support to co-management | Declining capacity to engage with digital technology | Q201 | My mother [with advanced stage PD] is now not able to touch a keyboard anymore. So now, since one year or two years, not able to read emails, not able to type an email, to do a video conference. So I would like to see at which point I could, I could go with the voice, simply with the voice [controlling device]. |
| PwPD2 | PwPD in limited autonomy and late adaptation phase | Increasing caregivers’ involvement – from emotional support to co-management | Technology is not adapted for people with functional impairments | Q202 | The applications mostly run on the phone, which is not the best way for later phases of Parkinson's. If you can't type or if you lose your language and stuff like that would be better to have a big screen and a big keyboard, and things like that. So this is one of the missing features, and most of the apps because they always think of iPhone or smartphone and that's it. But this is very much okay for healthy people, but not for us - people with handicaps [impairments] like tremor. |
| PwPD8 | PwPD in limited autonomy and late adaptation phase | Increasing caregivers’ involvement – from emotional support to co-management | Caregiver support in technology engagement | Q203 | They [patients] could find someone in the family or somewhere else, some younger family member who is knowledgeable enough to show them [how technology works]. There are always ways, but you have to want to, um. And that is the reality to some - they don't want. (..) And then you can provide whatever you want. The perfect tool won't help them if they don't use it. |
| PwPD11 | PwPD in limited autonomy and late adaptation phase | Increasing caregivers’ involvement – from emotional support to co-management | Caregivers can help to improve patient’s digital literacy | Q204 | There’s my mom, who can’t figure out how to use technology because she tried too late. She’s 86. She’d never had a cell phone before. We just bought my mom an iPad. We set up an account for her on it, but she needs to be taught how to use it. We try to teach her a little bit right now. We try not to leave her alone, but when we’re there, we pick it up and play a few rounds of cards with her - really just to help her memory. We also set up WhatsApp for her so she can video call us to see us, but she can’t figure it out on her own. We have to teach her that. But if it’s too complicated, she just gives up. (Translated from French) |
| PwPD12 | PwPD in limited autonomy and late adaptation phase | Increasing caregivers’ involvement – from emotional support to co-management | Caregivers can help to improve patient’s digital literacy | Q205 | A spouse—who can help use the app because Parkinson's patients aren't always very young either. And they aren't always part of the cell phone generation. (..) Or spouses. Or even children. Because I see—I know a woman whose daughter takes care of all the medical appointments and then explains to her afterward what she understood. I think the support network is important (Translated from French) |
| CG1 | PwPD in limited autonomy and late adaptation phase | Increasing caregivers’ involvement – from emotional | Losing digital skills due to disease progression | Q206 | Interviewer: Do you think your wife would be able to navigate such mobile applications?<br>Participant: Well, actually, she was not too well. And lately she wouldn't.. Smartphone is too complicated. I bought her a push button phone, because to phone on a smartphone was too complicated. She was slowly losing this abilities to and she was always complaining "This |

| | | | | | |
|---|---|---|---|---|---|
| | | support to co-management | | | stupid computer." It's getting worse and worse. But she had a smartphone and she used it and she could Google on the smartphone and look for patterns to knitting patterns and sewing patterns and things, and her phone and her smartphone is full of things about knitting and sewing and stuff like that. But she has hardly touched it now. |
| CG4 | PwPD in limited autonomy and late adaptation phase | Increasing caregivers’ involvement – from emotional support to co-management | Compensatory adaptation in navigating technology as motor abilities decline | Q207 | Interviewer: But even with the tremors, do you think he [brother with PD] still uses the phone? Even with the tremors, can he still navigate it?<br>Participant: So yeah, he still does it this way; I still see him doing it this way. I don't think he does it this way with just one hand anymore, but he does it this way with his left hand, and with his right hand too [uses both hands on the phone]. He adapts. (Translated from French) |
| CG5 | PwPD in limited autonomy and late adaptation phase | Increasing caregivers’ involvement – from emotional support to co-management | Digital literacy is a lifelong capability that requires maintenance | Q208 | You have to stay up to date on all these things [technology] throughout your life, take an interest in them—just like when your children are young, you have to be interested in their education and what they’re doing with these devices. All of this evolves over time; you don’t stay at the same level. You always have to stay up to date. Yes, that’s right. (Translated from French) |
| PwPD12 | PwPD in limited autonomy and late adaptation phase | Self-monitoring as a caregiver-supported activity | Patient has privacy concerns and accepts only selective caregiver involvement | Q209 | There might be one point missing—including those who accompany them, such as spouses or the family’s children. To have. (...) To get feedback. To understand what’s going on, too. Because sometimes there’s information I don’t realize—like my spouse, for example, might have noticed a tremor or mood swings. They can fill out the questionnaires. Maybe not have access to the medical records, though, because I do think that’s a personal matter. (Translated from French) |
| PwPD1 | PwPD in limited autonomy and late adaptation phase | Self-monitoring as a caregiver-supported activity | Declining motivation to engage with personal health data in advanced stages | Q210 | Because I have the feeling that when you arrive at a certain age, so the disease is so strong that you do not think about it anymore and you are not interested by the results. But when you are in the growing phase [earlier phase], it’s different. |
| PwPD2 | PwPD in limited autonomy and late adaptation phase | Self-monitoring as a caregiver-supported activity | Caregiver can substitute patient's self-reports | Q211 | Track your daily symptoms - this is, of course, always important as long as you are, able to draw some conclusions and to change your behavior according to that. Right. If you are really in a deep care situation [advanced stage] where everything is done by somebody else, it's no longer interesting for the patients, but for the caregivers. |
| CG2 | PwPD in limited autonomy and late adaptation phase | Self-monitoring as a caregiver-supported activity | Divergent views towards self-awareness – unwanted disease | Q212 | So I think within the market [population] you have people [patients] who need a sense of control by knowing every aspect of their daily life and every aspect of their symptom, and that gives them a sense that they can control what is happening to their body. And then you have one side of the market that is almost at my mother's sort of level - who doesn't want to know anything about it. She's in complete denial and actually knowing about it [Parkinson] |

| | | | | | |
|---|---|---|---|---|---|
| | | | confrontation versus a sense of control | | makes her feel terrible. And so you have those two balancing acts. And as long as technology could actually cover both those aspects it would be good. |
| CG2 | PwPD in limited autonomy and late adaptation phase | Self-monitoring as a caregiver-supported activity | Self-monitoring can strengthen self-awareness and foster a greater sense of disease control | Q213 | I would put in [in eDiary] more simple stuff like ‘’am I starting to wet the bed”, I know that sounds terrible, but this is a control factor to me, this to me would be my guess psychologically some people like to control by knowing, you know, you have a false sense of security by knowing what your symptoms are. A lot of people are like that with illness. They think that if they know more, they'll be able to control it. And then it's useful to do all this incredibly detailed tracking because you know that if you're exercising more it actually does help. If I think back, actually, I used to know a doctor who had Parkinson's, and he used to measure how strong his force was, the hands on a scale every day. And that gave him a lot of comfort. Yeah. |
| CG2 | PwPD in limited autonomy and late adaptation phase | Self-monitoring as a caregiver-supported activity | Low perceived value of self-monitoring | Q214 | I mean, she [mother] did the questionnaires. She was told it was useful for you guys [researchers], you know, but did nothing for her. |
| CG2 | PwPD in limited autonomy and late adaptation phase | Awareness of support needs for care coordination | Self-reporting as unwanted reminder of declining status | Q215 | Interviewer: Would you say that your mother would have been able use Diary herself, or would you have to fill the questionnaires?<br>Participant: No, I would have had to fill it in. You know, I filled in the parts for her. I used to ask her the questions towards the end. At the beginning she could fill it in. Also, how do I put this? My mother found it quite confronting to address the circumstances of her illness. So for her, the reports [questionnaires] didn't make her feel good. They made her feel pretty bad. I mean, to be reminded about how much you're losing your life is not comforting. |
| CG2 | PwPD in limited autonomy and late adaptation phase | Awareness of support needs for care coordination | Including caregivers in the self-monitoring loop | Q216 | It [eDiary] is useful at the beginning. Not so sure that it's useful at the end. I can't tell you for everybody else's because it is such a long disease at the beginning. This is all great. You're really helping people who are at the beginning of their process... Because it can last 20, 30 years all of this is very, very useful. And you're talking to the younger people who have it. Yeah. But later caregivers can take it over and or that's what I was trying to say. You're talking about talking to the patient, but towards the end the caregiver is responsible and yet is not involved in these things [using devices for support]. |
| CG2 | PwPD in limited autonomy and late adaptation phase | Awareness of support needs for care coordination | Monitoring patient safety with technology to alleviate vigilance burden | Q217 | I ended up having a babycam in her room so you could go and do other things. I hadn't had a baby cam from my babies, but I ended up with a babycam for my mother. So, you know, it was.. We had two cameras in her room so we could watch her. So that I could check that she was all right. |

| | | | | | |
|---|---|---|---|---|---|
| CG2 | PwPD in limited autonomy and late adaptation phase | Awareness of support needs for care coordination | Technology can alleviate vigilance burden for caregivers | Q218 | We also had the other technological thing we did actually do, you know, the emergency button, the red button if she fell. But she wouldn't put it on her wrist. She would take it off and hide it, and then I'd find it was hidden all over the house, and I spent most of my time trying to find it. But she wouldn't click it and she wouldn't wear it. So it was useless. But you felt that you should get it for safety reasons. |
| CG2 | PwPD in limited autonomy and late adaptation phase | Awareness of support needs for care coordination | As disease progress, capacity to self-monitor declines but its value increases | Q219 | You need some simplified version [interface] for the end [advanced stages]. And also in the end is when people need the most help. The problem is, when you're going from it [disease] being something that you're controlling and you're tracking, and then you have this period in between where the symptoms are actually declining. But that is when the tracking is actually the most useful, because then you can tell that they need more help, but that is the bit that isn't being covered. |
| CG3 | PwPD in limited autonomy and late adaptation phase | Awareness of support needs for care coordination | Predicting and preparing for disease fluctuations based on self-monitored data | Q220 | To track daily symptoms I think this is good because you can have a monitoring and with the data, you can have an anticipation of maybe crisis, if there are crisis in the Parkinson's disease "Okay, I know that next few days it might be hard, but then there will be a relief". Maybe this could, you know, be helpful. If they are really "bad days" or "good days". And what are the causes of these bad days. |
| CG3 | PwPD in limited autonomy and late adaptation phase | Awareness of support needs for care coordination | Predicting and preparing for disease fluctuations based on self-monitored data | Q221 | I think it would be good for the person who is ill because like that, you can also support the person more effectively if you know that crisis is approaching. I don't know, you've taken a cycle of medication and then the mood will not be good, but maybe you are prepared for that. And when you're prepared, I think it's always easier to face it. |
| CG3 | PwPD in limited autonomy and late adaptation phase | Awareness of support needs for care coordination | Proposing self-management action based on self-monitored data | Q222 | In this [eDiary] app you will have the information about what is the mood of the people, what is the evolution in the curve, what are the short-term, medium-term tendency. And then maybe it should propose some exercises - "Okay. Today, do three exercises. It will take five-ten minutes." According to your status - what maybe be helpful for you, with diversifying the exercises according to your status and like that maybe it's more interesting. |
| CG3 | PwPD in limited autonomy and late adaptation phase | Awareness of support needs for care coordination | Predicting and preparing for disease fluctuations based on self-monitored data | Q223 | I really don't know because, once I see that [eDiary reports], what can I do with that? I see that today it was difficult because I fell, but, yeah, it's more to anticipate or to be prepared to what I'm going to do. But here, it's just "a posteriori", so I don't know how could I use that? But there's the value if it's there for every day, if it's done also accurately, then maybe you can see pattern and you can see what is the progression of the illness and maybe anticipate the next steps of progression. So this might be helpful, but otherwise I don't see a big value. |

| | | | | | |
|---|---|---|---|---|---|
| CG5 | PwPD in limited autonomy and late adaptation phase | Awareness of support needs for care coordination | Technology can alarm caregiver if patient safety is at risk | Q224 | She had a button on her bracelet to trigger the emergency alarm. And all the services were set up over time, over the years. She could set off the alarm. And then they would call me - “You need to go see your mother.” And it was often in the middle of the night, since she would fall asleep in her armchair, get up, and then be unable to move her legs. (Translated from French) |
| CG2 | PwPD in limited autonomy and late adaptation phase | Awareness of support needs for care coordination | Self-monitoring can showcase therapy efficiency | Q225 | If there's some way that you can give them an exercise regime and they can try an exercise regime, and then you can show them that this actually helped, you know, I mean, like, did it help? You know, what does Thai boxing do for you? My mother would say, "I'm sitting here and why am I boxing? You know, she's like, ‘’I've never boxed in my life. I'm starting it now." She didn't understand why because nobody actually said to her. But if you do this, it actually keeps the strength of your arms. |
| CG3 | PwPD in limited autonomy and late adaptation phase | Awareness of support needs for care coordination | Proposing action based on self-monitored data | Q226 | What should be done - something a little bit more custom-made according to the stages of the patient. And also maybe for the questions, maybe something more push-like about how do you feel today. For the exercises to do, uh, maybe some tips, if it's customized, I think it's more easy to adapt. For example ‘’How do you feel today?” And I say ‘’okay, my knee hurts, I'm not in a good mood” then maybe customize tips to encourage them to try and to move. |
| CG3 | PwPD in limited autonomy and late adaptation phase | Awareness of support needs for care coordination | Importance of improving awareness of PD manifestations and preparing to handle it | Q227 | It [eDiary] can monitor your status, your mood and your behavior or your feelings, but I think it's always the professionals, the real people that can help [to cope]. What is important is, for example, uh, when you say that you are already prepared, but you know that there will be some downs and what can be done to live with these "downs". Maybe raise awareness about what will be the consequences, physical and psychological ones. We know that at some time there will be some downs on how to act when there are these downs. This could be this could maybe helpful. |
| CG5 | PwPD in limited autonomy and late adaptation phase | Awareness of support needs for care coordination | Feedback can provide hope and motivate | Q228 | It's good to share results because it gives a positive outlook on progress, especially for those living with the disease. (Translated from French) |
| CG2 | PwPD in limited autonomy and late adaptation phase | Awareness of support needs for care coordination | AI facilitating patient education | Q229 | I actually think that the AI is a really, really, potentially brilliant tool in this area [education]. I think if you could create a system where the person was not having to turn them ON or just even press one large button and actually sit down and have somebody to talk to or interact with and discuss. I mean, the problem is you'd have to program it to sort of avoid certain discussions. If you could set up like, okay, this person is scared and wants to know less. I think that in terms of technology, that is where I think the most successful information delivery system would be. And then you could pick whether it's a tip you could pick, whether it's written, and you could actually program all that into a system. |

| | | | | | |
|---|---|---|---|---|---|
| CG2 | PwPD in limited autonomy and late adaptation phase | Awareness of support needs for care coordination | Declining patient status prevents them from engaging with technology | Q230 | The problem is if it [technology] was always ON and then, you know, the AI could... I mean, like, it is the impossibility of getting somebody to remember to turn ON a new system. I have a friend whose father is in a Parkinson’s home and her complaint was recently that he likes to listen to music, but he cannot turn it on himself. So she's like, "I can get him the CD, I can get him a CD player. But unless the nurse presses "play", she's like, I'm trying to find a CD stacker. I'm trying to find whatever, you know, but somebody has to press that button". If you have it always ON and then I could say something like, ‘’do you want to listen to music? Do you want to watch television?’’ |
| CG2 | PwPD in limited autonomy and late adaptation phase | Awareness of support needs for care coordination | AI-enabled voice-based self-reporting | Q231 | Perhaps having an AI-chat on it [eDiary]? You could have a verbal AI-chat or verbal entry. Basically you can have an AI that will tell you the symptoms. You can tailor your chat to talk, literally you can actually just talk without typing or clicking. But also if I was an old man, I wouldn't want to be saying, I've got erectile dysfunction to a doctor who was 30 years younger than me. I mean, like some of these are quite invasive questions. So perhaps it's easier to set it to an AI. |
| CG2 | PwPD in limited autonomy and late adaptation phase | Awareness of support needs for care coordination | Static education material can feel overwhelming and require HCP support | Q232 | Interviewer: what would be the best way to receive information on Parkinson's, either for yourself or for your mother?<br>Participant: I'll answer my mother first because that's the easiest. She would have done better with somebody sitting down and actually really just talking it [Parkinson] through with her, like really calmly spending an hour or two hours explaining it to her. I think she found, as I said, the book or the information too scary. You know, she read it and I think she freaked out. And then that sort of made her deny that she had Parkinson's. It's the reason, why AI is often the better doctor - because it's willing to sit there and talk. |
| CG2 | PwPD in limited autonomy and late adaptation phase | Awareness of support needs for care coordination | Self-reporting as unwanted reminder of declining status | Q233 | Who wants to answer whether or not, to consider your toileting habits when you're already not thrilled about your life? You know what I mean? What I'm trying to say, it's actually the questions themselves that made her [mother with PD] depressed. |
| CG2 | PwPD in limited autonomy and late adaptation phase | Awareness of support needs for care coordination | Tension in patient-caregiver dynamics | Q234 | Interviewer: But at the end of the day, she [mother] would listen to you?<br>Participant: If I got nasty. Yeah. It wasn't the most pleasant. I'm trying to remember the other thing that was very, very difficult is because my mother was an adult. I could not talk to the doctor without her, and she was terribly reluctant to admit she had the disease. So I can't say. So, I'm almost whispering to the doctor. And so she would get quite angry and say, you know, ’’how dare you tell her what I'm doing?’’ |
| CG2 | PwPD in limited autonomy and late adaptation phase | Awareness of support needs for care coordination | Declining patient status and refusal to accept loss of independence | Q235 | My mother was resistant to help. Yeah. So she was unwilling to admit she had the disease, resistant to being helped. And therefore, it's almost impossible to discuss in front of her what was going on. And also, how do you say in front of a woman "she needs to bathe", you know? |

| | | | | | |
|---|---|---|---|---|---|
| CG2 | PwPD in limited autonomy and late adaptation phase | Awareness of support needs for care coordination | Caregiver is struggling to find a moment for transparent discussion with HCPs | Q236 | I would have actually included [in eDiary] an ability for me as a caregiver to ask the doctor questions. You know how I was saying that my mother was not inclined to discuss it, which made it very difficult to have an appointment with her because I had no route to be able to talk to the doctor directly. I ended up sending emails behind her back. I mean, it was crazy. So something just even, like a chat, you know, or just a report from the caregiver to say she is okay. |
| CG2 | PwPD in limited autonomy and late adaptation phase | Awareness of support needs for care coordination | Self-monitoring content is not adapted to disease-stage and personal situation | Q237 | The only thing is I would suggest that perhaps you should tailor some of the questions [in questionnaires] - asking my mother, who was sort of 86 and a widower, how many times a day she had sex. Or if she had sex issues, was like she used to look at it and go – ‘’huh?’’. She's like, ‘’I'm a widow, what am I going to do, go out and find a boyfriend?’’ |
| CG2 | PwPD in limited autonomy and late adaptation phase | Awareness of support needs for care coordination | Self-monitoring content is not adapted to disease-stage and personal situation | Q238 | You could look at, you know, perhaps just somebody going through [the questionnaires] and saying non-applicable to some of the questions because they were kind of useless questions. I mean, they were designed for somebody who had Parkinson's when they were very young, and she was a woman in her 80’s. She wasn't going to be doing aerobics. And, you know, whatever else she was meant to be doing. It was perhaps to consider the life circumstances of the person. |
| CG2 | PwPD in limited autonomy and late adaptation phase | Awareness of support needs for care coordination | Self-monitored data should reach assistive services for care coordination | Q239 | I mean, it would be perhaps the diary is like, ‘’I just feel down and need to talk to somebody’’, even a question of like, ‘’today I'm feeling sad’’, you know, the smiley faces you get on toilets in the Asia. Something really simple like that and you put it in the user interface then perhaps you would even just check on them. That could be a simple way without asking for a lot of information. I would add request to talk to somebody, if you could offer basically an hour of home visitation for a psychologist occasionally, or social worker or anything. |
| CG2 | PwPD in limited autonomy and late adaptation phase | Awareness of support needs for care coordination | Self-monitored data should reach assistive services for care coordination | Q240 | If you get 20 days of like, "I'm feeling bad" - perhaps then somebody could at least check on them [patients] because I was home with my mother. So. But I do wonder people who are very isolated. We are an old age society with people who are living alone, you know, and I think that sort of stuff could really help. |
| CG2 | PwPD in limited autonomy and late adaptation phase | Awareness of support needs for care coordination | Self-monitoring content changes from symptoms to daily support needs as disease progress | Q241 | Maybe it would be useful to indicate [in eDiary] when you're starting to need to go to a nursing home. I mean, you know, you can't get dressed yourself. You can't wash yourself. You have to have help. You know what I mean? But the person is still quite capable of sitting at home and interacting. But no, they can't do their buttons. So I mean like, okay, again for the beginning. Yeah. Really useful [eDiary]. But towards the end it's literally a matter of can you wipe your own ass, can they go to the toilet? Do they know that they have toilet symptoms and they're needing help. |

PwPD – person with Parkinson’s disease, CG- informal caregiver, PD – Parkinson’s disease, eDiary – electronic diary
